# Benchmarking electrocardiogram foundation and task-specific models for occlusive myocardial infarction detection and culprit vessel localisation

**DOI:** 10.64898/2026.12.01.26368299

**Authors:** Andrew Fu Wah Ho, Jun Wei Yeo, Siyi Chen, Bosong Huang, Chenglin Niu, De Rong Loh, Khung Keong Yeo, Derek Hausenloy, Marcus Eng Hock Ong, Keh Yann Shan, Daniel Shu Wei Ting, Nan Liu, Ming Jin, Shawn Zengxiang Li

## Abstract

Conventional ST-elevation criteria inadequately detect occlusion myocardial infarction (OMI). We benchmarked 17 electrocardiogram (ECG) foundation models (FMs) and 4 task-specific models (TSMs) using a public dataset: 17,958 ECGs from 17,016 patients undergoing coronary angiography. Evaluation comprised patient-level cross-validation and a withheld same-centre test partition. Fine-tuned ST-MEM achieved mean cross-validation AUROC of 0.920 (95% confidence interval 0.912–0.927); eight FMs outperformed the strongest TSM. At validation-selected thresholds targeting 95% sensitivity, ST-MEM produced 292 false-positive predictions per 1,000 ECGs. ST-MEM AUROC was 0.633 in STEMI and 0.670 in NSTEMI subgroups. ECGFounder had highest discrimination across evaluated training-label fractions. 4 models assessed for fairness showed lowest discrimination in men aged≥65 years. ST-MEM achieved an AUROC of 0.89 for left anterior descending territory involvement. In conclusion, ECG FMs adapt to OMI detection, with limited NSTEMI and STEMI subgroup discrimination, although false-alarm burden and demographic performance differences warrant caution. External prospective validation is required.

## Introduction

Occlusive myocardial infarction (OMI), defined as critically impaired coronary flow and ongoing myocardial injury caused by an acute culprit lesion, represents a fundamental paradigm shift in the way clinicians approach acute myocardial infarctions (AMI)^1^. The focus on OMI has challenged the ST-elevation myocardial infarction (STEMI) paradigm, which has used a set of STEMI criteria to identify patients who must be sent emergently to a catheterisation laboratory for coronary angiography (CAG) and potentially, percutaneous coronary intervention (PCI)^2^. A 2026 ESC/ACC/AHA/WHF joint statement for the Fifth Universal Definition of Myocardial Infarction recognised acute-occlusion or “STEMI-equivalent” electrocardiogram (ECG) patterns not captured by the conventional STEMI criteria^3^. The clinical gap is thus that some OMIs may be classified as a non ST-elevation myocardial infarction (NSTEMI) and face delays in treatment with poorer outcomes^4,5^. Conversely, ST-elevation is not specific to AMI, and occurs in other conditions: benign early repolarisation, pericarditis, stress cardiomyopathy, and even intracranial haemorrhage. Current diagnostic processes using ST-elevation may under-triage STEMI-negative occlusion and over-triage non-occlusive ST-elevations. Looking for OMIs, instead of STEMIs, may improve outcomes while minimising false-positive catheterisation laboratory activations^6,7^.

Picking up these subtle ECG patterns in a busy emergency department (ED) is a credible and promising use-case for medical artificial intelligence (AI). There has been strong and growing interest in the use of AI models for ECG interpretation (AI-ECG models), particularly foundation models (FM), which are a class of models characterised by pretraining on large and diverse ECG datasets and, as such, are adapted to multiple clinical tasks^8,9^. In contrast, task-specific models (TSM) are developed for a narrow clinical task. FMs differ from TSMs in overall design and focus, although both types of models may share deep learning architecture, and every model is different based on their individual training data and approaches. Numerous open-source FMs and TSMs are currently available. While previous benchmark studies have evaluated AI-ECG models on a multitude of tasks, such as this recent study proposing a broad framework including tasks like classifying ECGs and even survival analysis^10^, our benchmark focuses on the task of OMI detection. We also continue to evaluate the next clinically logical step, culprit vessel localisation; suspicion of a right ventricular infarct, for instance, may preclude nitroglycerin use^2^, therefore influencing resuscitation interventions. There is strong clinical impetus for the value of the two tasks^11^; we examine specifically whether AI-ECG models may be incorporated effectively and safely in actual clinical workflows within the ED, pursuing a deeper analysis and discussion for both tasks, instead of evaluating broadly over many tasks which may sacrifice finer details. We also hope to address fairness, given past demographic disparities seen in AI-ECG models^12^.

It is unclear how a range of open-source AI-ECG models perform on OMI detection, defined by CAG findings. It is also unclear whether FMs or TSMs fare better in this regard; FMs learn more general representations and may be advantaged by requiring less human-labelled data, which is costly in terms of time and manpower, but this may not translate to satisfactory outcomes^13^. Du et al.^14^ released a dataset in 2026 sourced from the First Affiliated Hospital of Chongqing Medical University in Chongqing, China (the Chongqing dataset). It is, to our best knowledge, the first public dataset that contains ECGs with angiographically-defined OMI labels and allows for the first attempt to benchmark multiple AI ECG models for OMI detection using a common dataset within a standardised pipeline, achieving a fair comparison. In this study, we therefore aim to use the Chongqing dataset as a benchmark to compare a collection of FMs and TSMs on the tasks of OMI detection and associated culprit lesions, based on metrics of discrimination, label efficiency, calibration, decision-curve analysis, and fairness.

## Results

In the Chongqing dataset, a total of 19,955 ECGs from 18,909 patients were recorded. The authors of the dataset withheld a test partition of 1,995 ECGs from 1,891 patients. The development partition comprised 17,958 ECG recordings from 17,016 patients; 2 ECG recordings were excluded due to unreadable waveforms, which were each the only ECG for a patient. Using this development partition, we performed a 5-fold patient-level cross-validation of the two main clinical tasks. We also used the online platform provided by the Chongqing dataset authors to evaluate only the task of OMI detection using the test partition. The study flowchart describing the dataset and partitions may be found in **Figure 1**.

**Figure 1.**
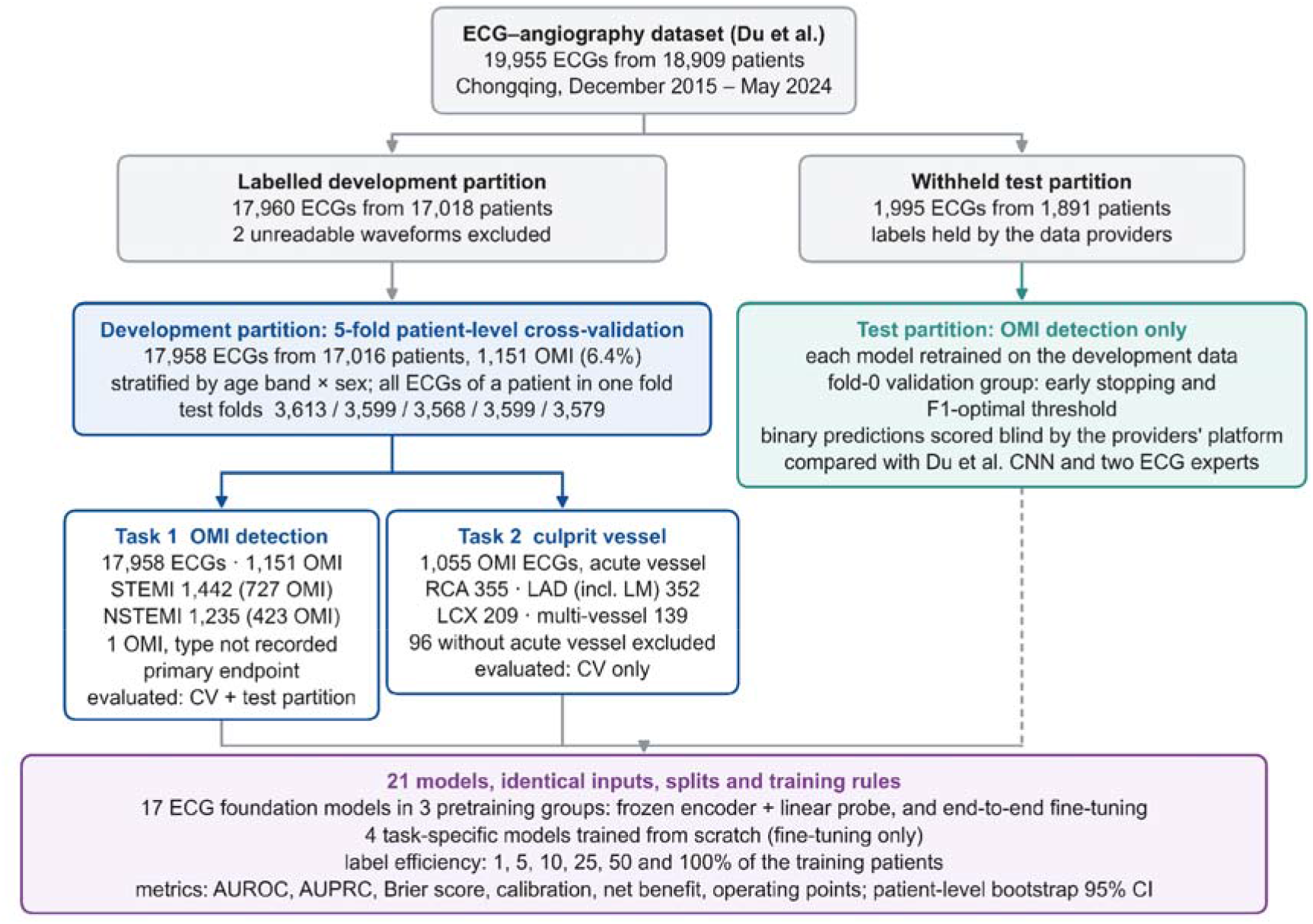
Study cohort and evaluation design. We used the labelled development partition of the Chongqing dataset for five-fold patient-level cross-validation and the withheld same-institution partition for platform-based evaluation of OMI detection. Two unreadable recordings were excluded, leaving 17,958 ECGs from 17,016 patients for modelling, including 1,151 OMI ECGs. All recordings from each patient remained within the same fold, and all models used identical splits. Culprit-vessel localisation included 1,055 OMI ECGs with an acute culprit code, after excluding 96 without such a code. Foundation models underwent linear probing of frozen encoders and end-to-end fine-tuning; task-specific models were trained from random initialisation. The withheld partition contained 1,995 ECGs and was not an external cohort. The thresholds maximised validation F1 only for the withheld-partition evaluation. Abbreviations: AUPRC, area under the precision–recall curve; AUROC, area under the receiver operating characteristic curve; CI, confidence interval; CNN, convolutional neural network; CV, cross-validation; ECG, electrocardiogram; F1, harmonic mean of precision and sensitivity; LAD, left anterior descending artery; LCX, left circumflex artery; LM, left main coronary artery; NSTEMI, non-ST-elevation myocardial infarction; OMI, occlusive myocardial infarction; RCA, right coronary artery; STEMI, ST-elevation myocardial infarction.

In the full labelled partition, mean age was 64.9±11.0 years and 60.21% of records were from male patients. We found 1,151 OMI-positive records (6.41%). Among the OMI-positive records, 727 (63.2%) were labelled as STEMI and 423 (36.8%) were labelled as NSTEMI. The distribution of culprit vessels for OMIs was 355 (30.8%) in the right coronary artery (RCA), 352 (30.6%) in the left anterior descending artery (LAD) including left main coronary artery, and 209 (18.2%) in the left circumflex artery (LCX). 139 (12.1%) had multi-vessel disease and 96 (8.3%) had no acute culprit lesion coded: 90 had only chronic-occlusion codes and 6 had no vessel codes. We retained all 96 recordings for binary OMI detection according to their released OMI labels but excluded them from culprit vessel localisation as an acute culprit territory could not be assigned. The baseline characteristics are summarised in **Table 1**.

**Table 1:**
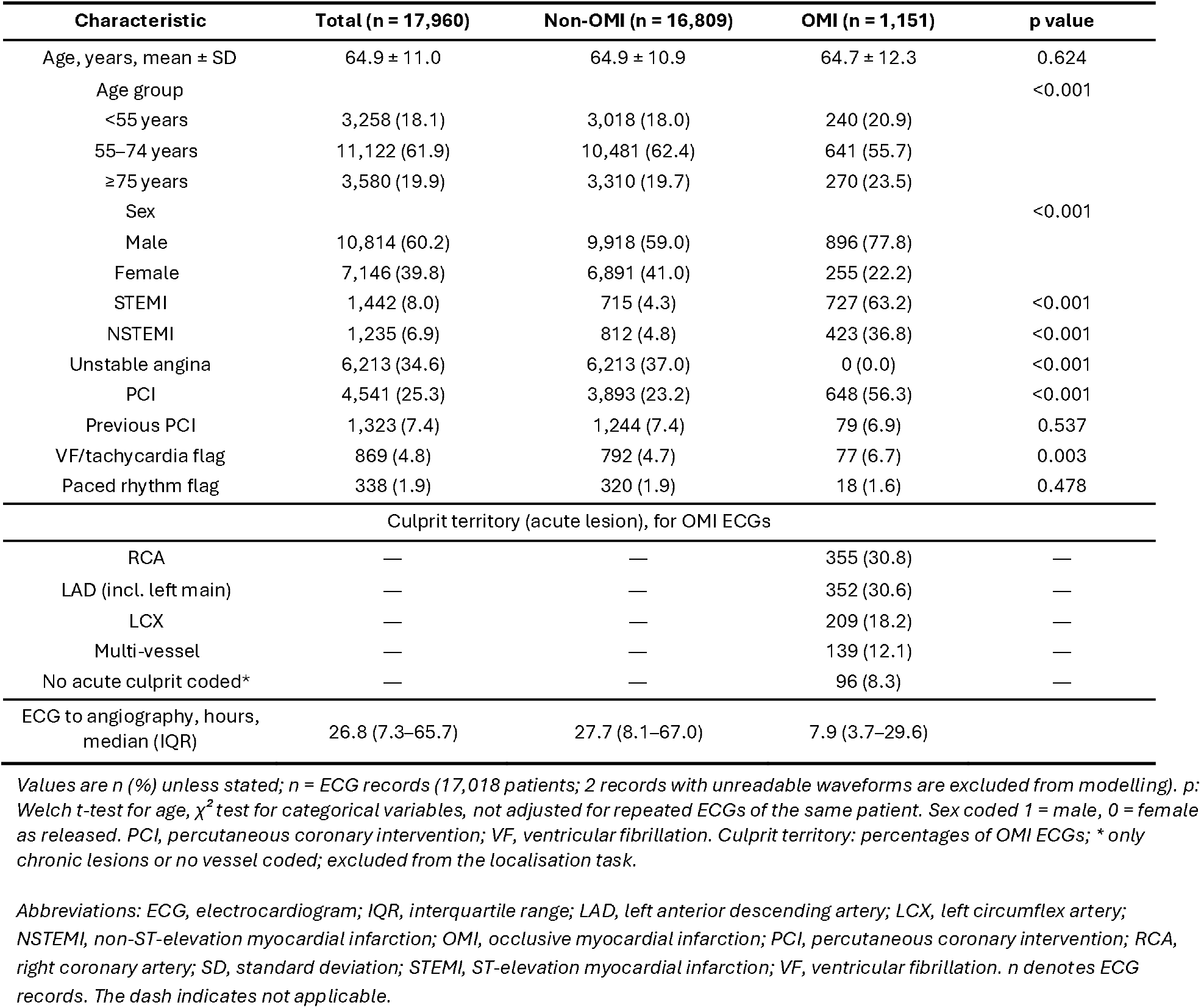
Baseline characteristics of the labelled ECG records.

We identified 16 FMs^8,10,15–28^ for benchmarking against 4 TSMs^11,29^. Models were selected based on the criteria specified in our methods section. 1 model with closed weights was included in our study as an exception to the criteria, since this was an internal model created by the authors of this study described in an earlier publication^30^. This resulted in the total of 21 distinct AI-ECG models, representing a broad spectrum of pre-training paradigms and architectural backbones. The description of all benchmarked models is in **Supplementary Material 1**.

### OMI detection

In the fine-tuned evaluation, ST-MEM achieved the best overall performance with pooled out-of-fold area under the receiver operating characteristic curve (AUROC) 0.919 (95% confidence interval [95% CI] 0.911-0.926) and area under the precision-recall curve (AUPRC) 0.446 (95% CI 0.416-0.477), mean AUROC 0.920 (95% CI 0.912-0.927) and AUPRC 0.471 (95% CI 0.442-0.503), and Brier score 0.045 (95% CI 0.042–0.047). The results of the fine-tuned evaluation are in **Table 2**. In the linear probe evaluation, ECGFounder achieved the best performance for the outcomes of pooled out-of-fold AUROC 0.895 (95% CI 0.886–0.903), mean AUROC 0.896 (95% CI 0.887–0.904), and Brier score 0.047 (95% CI 0.044–0.049), although DeepECG-SSL showed slightly better AUPRC outcomes: pooled out-of-fold AUPRC 0.402 (0.374–0.434) and mean AUPRC 0.436 (95% CI 0.409–0.472). The results of the linear probe evaluation are in **Table 3**. Head-to-head comparisons of each FM to the best performing TSM (ECG-SMART-NET) with associated p-values are in **Supplementary Material 2.**

**Table 2:**
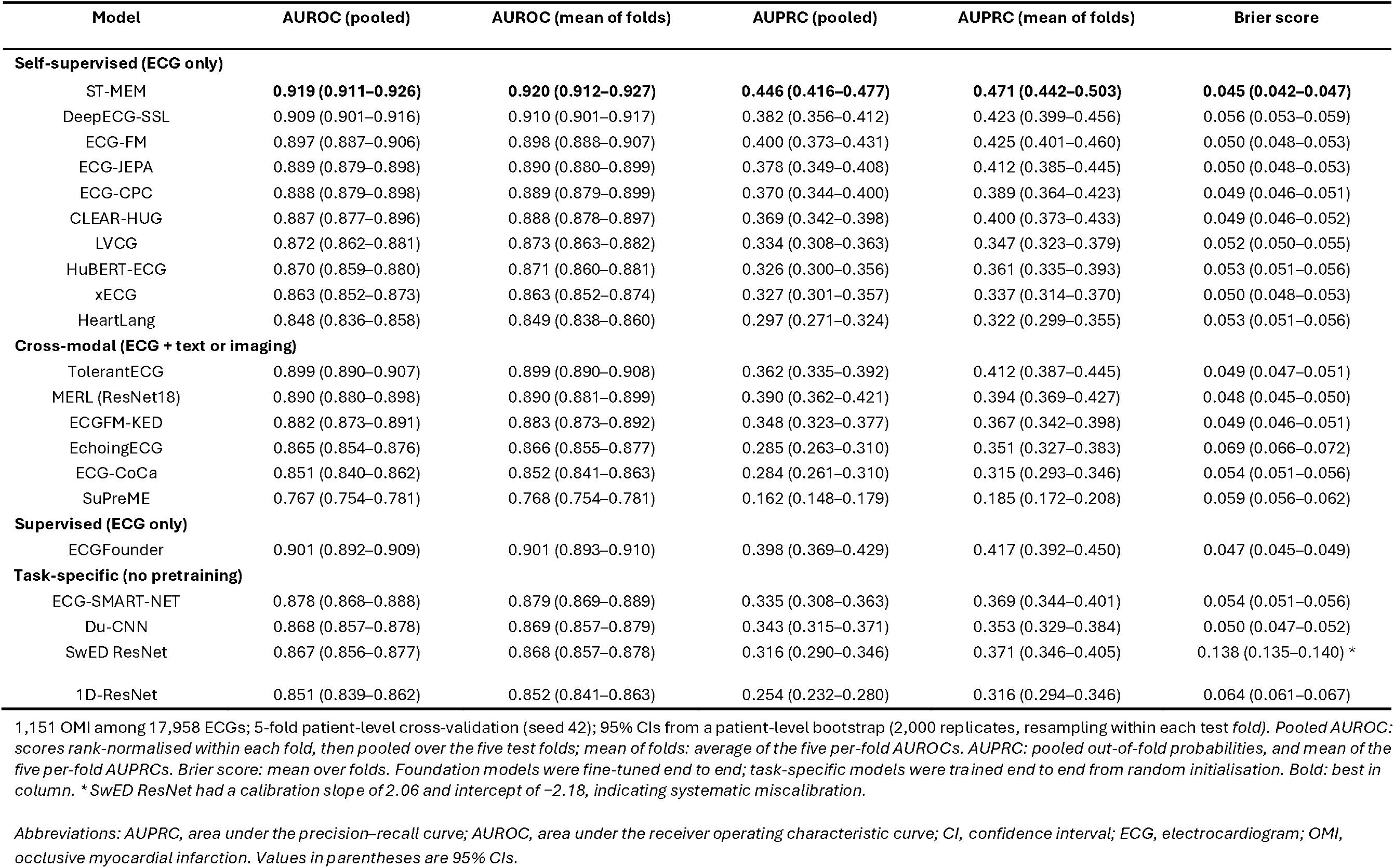
Discrimination and Brier scores for OMI detection: fine-tuned.

| **Model** | **AUROC (pooled)** | **AUROC (mean of folds)** | **AUPRC (pooled)** | **AUPRC (mean of folds)** | **Brier score** |
|---|---|---|---|---|---|
| **Self-supervised (ECG only)** |  |  |  |  |  |
| ST-MEM | **0.919 (0.911–0.926)** | **0.920 (0.912–0.927)** | **0.446 (0.416–0.477)** | **0.471 (0.442–0.503)** | **0.045 (0.042–0.047)** |
| DeepECG-SSL | 0.909 (0.901–0.916) | 0.910 (0.901–0.917) | 0.382 (0.356–0.412) | 0.423 (0.399–0.456) | 0.056 (0.053–0.059) |
| ECG-FM | 0.897 (0.887–0.906) | 0.898 (0.888–0.907) | 0.400 (0.373–0.431) | 0.425 (0.401–0.460) | 0.050 (0.048–0.053) |
| ECG-JEPA | 0.889 (0.879–0.898) | 0.890 (0.880–0.899) | 0.378 (0.349–0.408) | 0.412 (0.385–0.445) | 0.050 (0.048–0.053) |
| ECG-CPC | 0.888 (0.879–0.898) | 0.889 (0.879–0.899) | 0.370 (0.344–0.400) | 0.389 (0.364–0.423) | 0.049 (0.046–0.051) |
| CLEAR-HUG | 0.887 (0.877–0.896) | 0.888 (0.878–0.897) | 0.369 (0.342–0.398) | 0.400 (0.373–0.433) | 0.049 (0.046–0.052) |
| LVCG | 0.872 (0.862–0.881) | 0.873 (0.863–0.882) | 0.334 (0.308–0.363) | 0.347 (0.323–0.379) | 0.052 (0.050–0.055) |
| HuBERT-ECG | 0.870 (0.859–0.880) | 0.871 (0.860–0.881) | 0.326 (0.300–0.356) | 0.361 (0.335–0.393) | 0.053 (0.051–0.056) |
| xECG | 0.863 (0.852–0.873) | 0.863 (0.852–0.874) | 0.327 (0.301–0.357) | 0.337 (0.314–0.370) | 0.050 (0.048–0.053) |
| HeartLang | 0.848 (0.836–0.858) | 0.849 (0.838–0.860) | 0.297 (0.271–0.324) | 0.322 (0.299–0.355) | 0.053 (0.051–0.056) |
| **Cross-modal (ECG + text or imaging)** |  |  |  |  |  |
| TolerantECG | 0.899 (0.890–0.907) | 0.899 (0.890–0.908) | 0.362 (0.335–0.392) | 0.412 (0.387–0.445) | 0.049 (0.047–0.051) |
| MERL (ResNet18) | 0.890 (0.880–0.898) | 0.890 (0.881–0.899) | 0.390 (0.362–0.421) | 0.394 (0.369–0.427) | 0.048 (0.045–0.050) |
| ECGFM-KED | 0.882 (0.873–0.891) | 0.883 (0.873–0.892) | 0.348 (0.323–0.377) | 0.367 (0.342–0.398) | 0.049 (0.046–0.051) |
| EchoingECG | 0.865 (0.854–0.876) | 0.866 (0.855–0.877) | 0.285 (0.263–0.310) | 0.351 (0.327–0.383) | 0.069 (0.066–0.072) |
| ECG-CoCa | 0.851 (0.840–0.862) | 0.852 (0.841–0.863) | 0.284 (0.261–0.310) | 0.315 (0.293–0.346) | 0.054 (0.051–0.056) |
| SuPreME | 0.767 (0.754–0.781) | 0.768 (0.754–0.781) | 0.162 (0.148–0.179) | 0.185 (0.172–0.208) | 0.059 (0.056–0.062) |
| **Supervised (ECG only)** |  |  |  |  |  |
| ECGFounder | 0.901 (0.892–0.909) | 0.901 (0.893–0.910) | 0.398 (0.369–0.429) | 0.417 (0.392–0.450) | 0.047 (0.045–0.049) |
| **Task-specific (no pretraining)** |  |  |  |  |  |
| ECG-SMART-NET | 0.878 (0.868–0.888) | 0.879 (0.869–0.889) | 0.335 (0.308–0.363) | 0.369 (0.344–0.401) | 0.054 (0.051–0.056) |
| Du-CNN | 0.868 (0.857–0.878) | 0.869 (0.857–0.879) | 0.343 (0.315–0.371) | 0.353 (0.329–0.384) | 0.050 (0.047–0.052) |
| SwED ResNet | 0.867 (0.856–0.877) | 0.868 (0.857–0.878) | 0.316 (0.290–0.346) | 0.371 (0.346–0.405) | 0.138 (0.135–0.140) * |
| 1D-ResNet | 0.851 (0.839–0.862) | 0.852 (0.841–0.863) | 0.254 (0.232–0.280) | 0.316 (0.294–0.346) | 0.064 (0.061–0.067) |

1,151 OMI among 17,958 ECGs; 5-fold patient-level cross-validation (seed 42); 95% CIs from a patient-level bootstrap (2,000 replicates, resampling within each test *fold). Pooled AUROC: scores rank-normalised within each fold, then pooled over the five test folds; mean of folds: average of the five per-fold AUROCs. AUPRC: pooled out-of-fold probabilities, and mean of the five per-fold AUPRCs. Brier score: mean over folds. Foundation models were fine-tuned end to end; task-specific models were trained end to end from random initialisation. Bold: best in column. \* SwED ResNet had a calibration slope of 2.06 and intercept of −2.18, indicating systematic miscalibration.*
*Abbreviations: AUPRC, area under the precision–recall curve; AUROC, area under the receiver operating characteristic curve; CI, confidence interval; ECG, electrocardiogram; OMI, occlusive myocardial infarction. Values in parentheses are 95% CIs.*

**Table 3:** Discrimination and Brier scores for OMI detection: linear probe.

| **Model** | **AUROC (pooled)** | **AUROC (mean of folds)** | **AUPRC (pooled)** | **AUPRC (mean of folds)** | **Brier score** |
|---|---|---|---|---|---|
| **Self-supervised (ECG only)** |  |  |  |  |  |
| ST-MEM | 0.888 (0.879–0.897) | 0.889 (0.880–0.898) | 0.324 (0.297–0.353) | 0.372 (0.349–0.404) | 0.108 (0.107–0.110) |
| DeepECG-SSL | 0.894 (0.883–0.904) | 0.895 (0.884–0.905) | **0.402 (0.374–0.434)** | **0.436 (0.409–0.472)** | 0.094 (0.093–0.096) |
| ECG-FM | 0.866 (0.854–0.876) | 0.867 (0.856–0.878) | 0.316 (0.292–0.345) | 0.363 (0.341–0.395) | 0.087 (0.085–0.088) |
| ECG-JEPA | 0.869 (0.859–0.879) | 0.870 (0.860–0.880) | 0.313 (0.288–0.342) | 0.345 (0.322–0.377) | 0.081 (0.079–0.083) |
| ECG-CPC | 0.863 (0.851–0.874) | 0.864 (0.853–0.875) | 0.318 (0.290–0.349) | 0.358 (0.333–0.391) | 0.085 (0.083–0.087) |
| CLEAR-HUG | 0.851 (0.839–0.862) | 0.851 (0.840–0.863) | 0.274 (0.249–0.303) | 0.319 (0.297–0.351) | 0.083 (0.082–0.085) |
| LVCG | 0.844 (0.832–0.855) | 0.845 (0.833–0.856) | 0.301 (0.274–0.329) | 0.316 (0.292–0.345) | 0.052 (0.050–0.055) |
| HuBERT-ECG | 0.799 (0.786–0.811) | 0.799 (0.786–0.812) | 0.173 (0.157–0.193) | 0.230 (0.214–0.256) | 0.079 (0.077–0.081) |
| xECG | 0.885 (0.875–0.893) | 0.885 (0.876–0.894) | 0.349 (0.324–0.378) | 0.359 (0.337–0.392) | 0.049 (0.047–0.052) |
| HeartLang | 0.809 (0.796–0.821) | 0.810 (0.798–0.822) | 0.212 (0.190–0.235) | 0.256 (0.235–0.283) | 0.094 (0.092–0.096) |
| **Cross-modal (ECG + text or imaging)** |  |  |  |  |  |
| TolerantECG | 0.889 (0.880–0.897) | 0.889 (0.880–0.898) | 0.365 (0.338–0.396) | 0.376 (0.352–0.409) | 0.049 (0.046–0.051) |
| MERL (ResNet18) | 0.860 (0.848–0.871) | 0.861 (0.849–0.872) | 0.289 (0.264–0.318) | 0.341 (0.316–0.372) | 0.090 (0.089–0.092) |
| ECGFM-KED | 0.853 (0.841–0.863) | 0.853 (0.842–0.864) | 0.297 (0.274–0.325) | 0.309 (0.288–0.339) | 0.052 (0.049–0.054) |
| EchoingECG | 0.846 (0.834–0.857) | 0.847 (0.835–0.858) | 0.227 (0.208–0.252) | 0.286 (0.267–0.314) | 0.110 (0.109–0.112) |
| ECG-CoCa | 0.863 (0.852–0.872) | 0.863 (0.852–0.873) | 0.273 (0.250–0.299) | 0.316 (0.296–0.346) | 0.073 (0.071–0.075) |
| SuPreME | 0.665 (0.650–0.681) | 0.665 (0.650–0.681) | 0.090 (0.082–0.100) | 0.114 (0.106–0.130) | 0.067 (0.065–0.070) |
| **Supervised (ECG only)** |  |  |  |  |  |
| ECGFounder | **0.895 (0.886–0.903)** | **0.896 (0.887–0.904)** | 0.398 (0.369–0.429) | 0.408 (0.381–0.440) | **0.047 (0.044–0.049)** |

*1,151 OMI among 17,958 ECGs; 5-fold patient-level cross-validation (seed 42); 95% CIs from a patient-level bootstrap (2,000 replicates, resampling within each test fold). Pooled AUROC: scores rank-normalised within each fold, then pooled over the five test folds; mean of folds: average of the five per-fold AUROCs. AUPRC: pooled out-of-fold probabilities, and mean of the five per-fold AUPRCs. Brier score: mean over folds. Linear probe: frozen encoder; raw or standardised embeddings, whichever had the higher mean validation AUROC. Task-specific models are trained end to end and have no linear probe (—). Bold: best in column.*
*Abbreviations: AUPRC, area under the precision–recall curve; AUROC, area under the receiver operating characteristic curve; CI, confidence interval; ECG, electrocardiogram; OMI, occlusive myocardial infarction. Values in parentheses are 95% CIs*

In **Figure 2**, we compared each model’s discriminative ability using pooled out-of-fold AUROC with ECG-SMART-NET, the best-performing TSM, as the baseline. In the fine-tuned evaluation, 8 FMs perform better than ECG-SMART-NET, 4 perform similarly, and 5 perform worse. In the linear probe evaluation, 3 FMs perform better than ECG-SMART-NET, 3 perform similarly, and 11 perform worse. In **Figure 3**, we compared each model’s performance at the validation-selected thresholds targeting 95% sensitivity, and we also compared each model’s performance against the Chongqing dataset test partition using the online platform given by Du et al., with Du-CNN and 2 human ECG expert readers as baselines. At the threshold targeting 95% sensitivity, the best-performing FM, ST-MEM, had a positive predictive value (PPV) of 0.174 and negative predictive value (NPV) of 0.995, translating to 292 false alarms (cases wrongly detected as OMI) per 1000 ECGs. Among all false alarms for ST-MEM at this threshold, 682 (13.0%) were labelled as STEMIs, 589 (11.2%) were labelled as NSTEMIs, 1,556 (29.7%) were labelled as unstable angina, and 2,418 (46.1%) were labelled as none of these. A breakdown of false alarms is in **Table 4**. We explore various clinical operating points including 99% and 90% sensitivity and other diagnostic metrics in **Supplementary Material 3**. A sample of representative ECGs misclassified as OMI by ST-MEM is in **Supplementary Material 4**. On the withheld same-centre test partition of 1,995 ECG recordings, ST-MEM achieved the highest F1 score (0.528), compared with 0.396 for the original Du et al. CNN and 0.330 and 0.378 for the two ECG experts. We found that 20 of 21 evaluated models achieved higher F1 scores than both experts, and 18 exceeded the original CNN. Model predictions used thresholds selected to maximise validation F1, distinct from the thresholds targeting 95% sensitivity in the cross-validation analysis.

**Figure 2.**
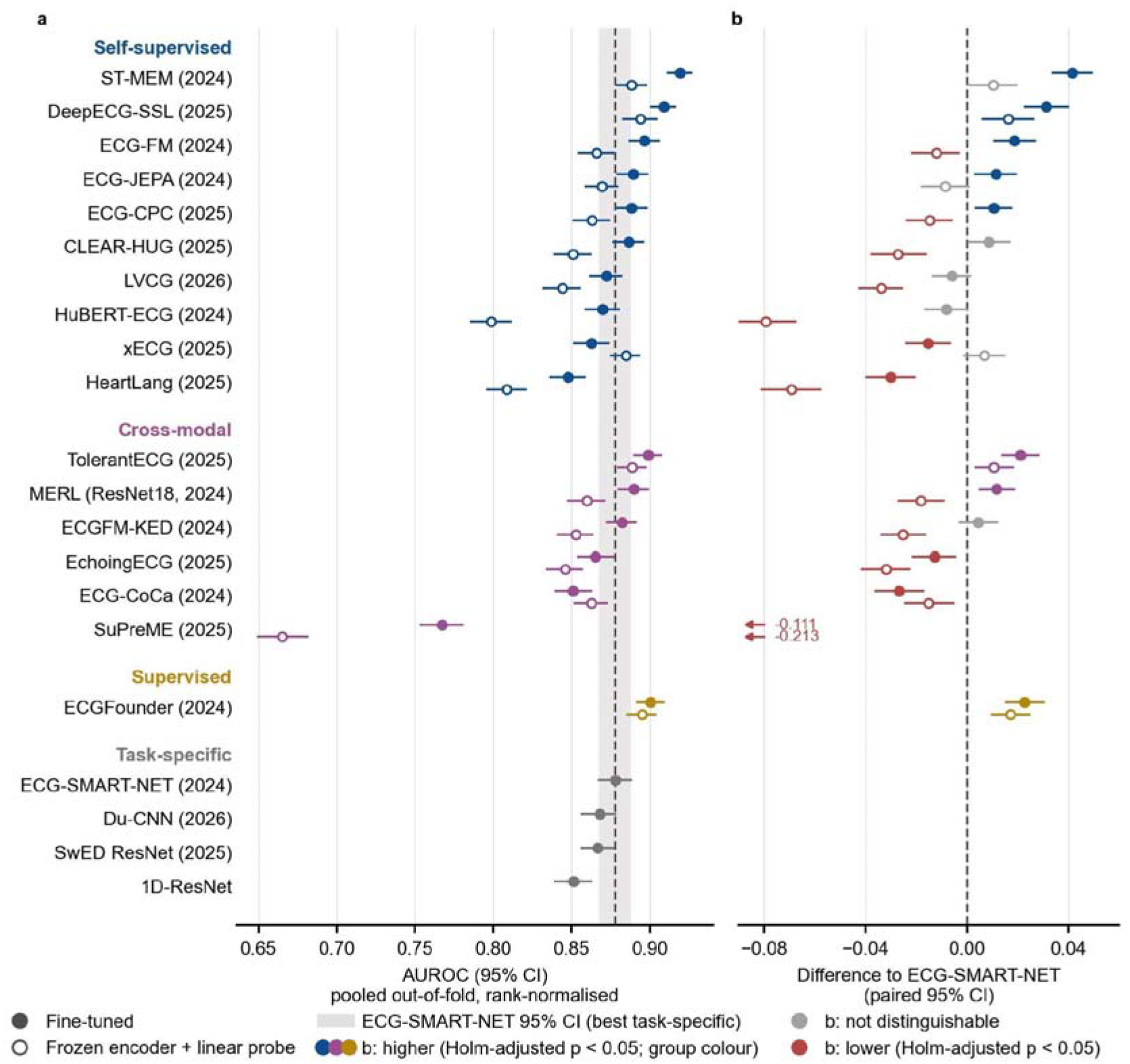
OMI discrimination and comparison with the strongest task-specific model. a, Rank-normalised pooled out-of-fold AUROCs for each model. Filled circles denote fine-tuning and open circles denote a frozen encoder with a linear probe. Horizontal bars show 95% patient-level bootstrap CIs. The dashed vertical line and grey band show the AUROC and 95% CI of ECG-SMART-NET. b, Paired AUROC differences relative to the ECG-SMART-NET comparator trained from scratch, with bootstrap 95% CIs. Group-coloured points indicate higher AUROC, red points lower AUROC, and grey points no statistically distinguishable difference, using two-sided bootstrap P values with Holm correction across 17 foundation models separately for each adaptation strategy. The zero line indicates equal AUROC. CIs derive from 2,000 paired patient-level bootstrap replicates, resampling patients within each test fold and recomputing ranks in each replicate. Holm correction applies to the comparison P values, not the displayed CIs. Analyses used one training seed (42); CIs reflect test-set sampling uncertainty rather than variation across training seeds. Arrows and labels show estimates outside the plotted range. Years indicate first public release. Abbreviations: AUROC, area under the receiver operating characteristic curve; CI, confidence interval; ECG, electrocardiogram; OMI, occlusive myocardial infarction.

**Figure 3.**
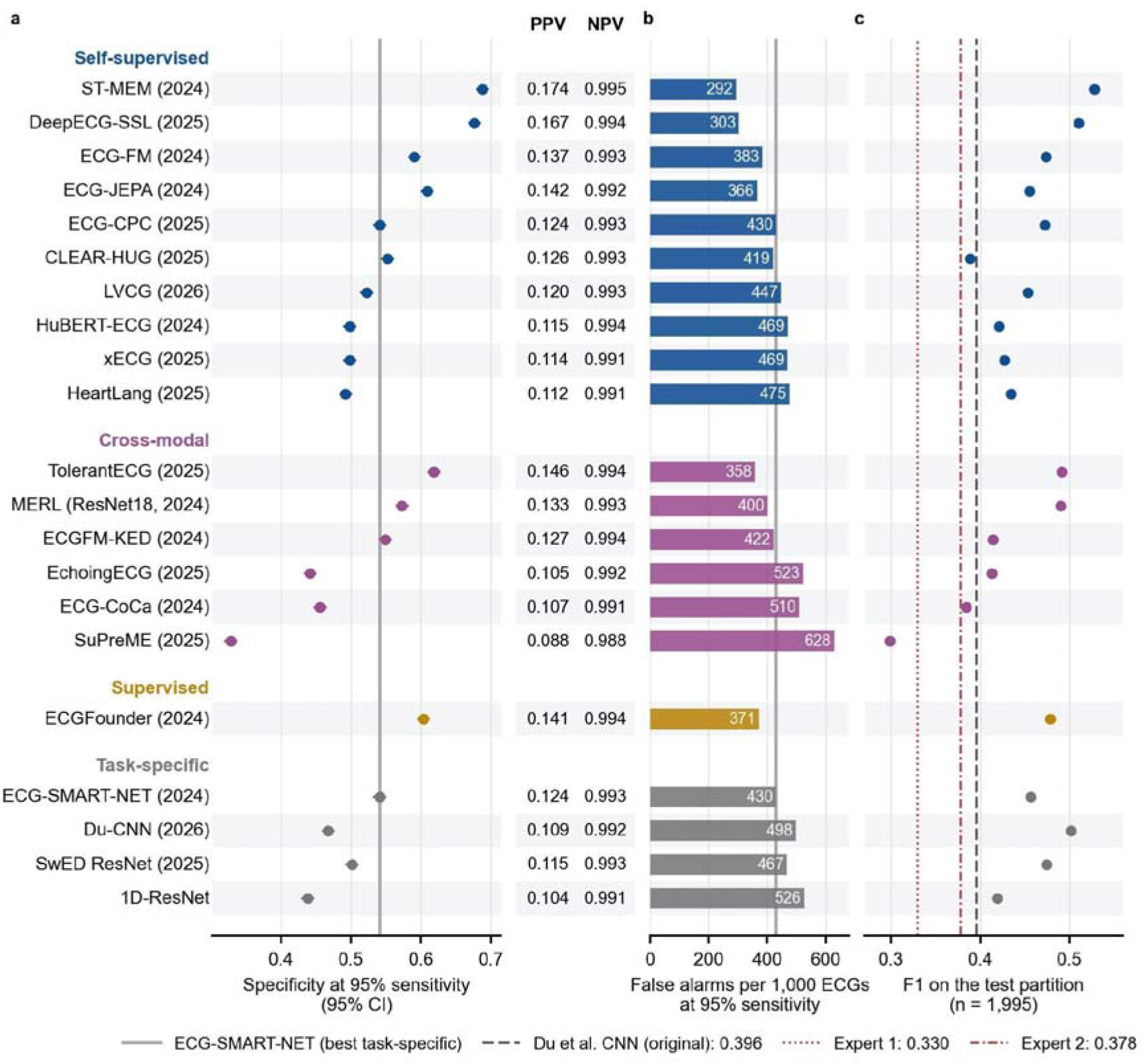
OMI operating-point performance and withheld-partition evaluation. a, Mean-fold specificity, with 95% patient-level bootstrap CIs, and mean-fold PPV and NPV at thresholds targeting 95% sensitivity on each validation fold. b, False alarms per 1,000 ECGs, pooled across the five test folds at the same thresholds. Grey reference lines in a and b indicate ECG-SMART-NET. c, F1 on the withheld partition of 1,995 ECGs, using each retrained model’s F1-optimal validation threshold. Reference lines show the original Du et al. CNN and two ECG experts reported by the dataset authors. Panel c uses a different operating point from panels a and b; all thresholds were selected without access to test labels. Colours distinguish model groups. Abbreviations: CI, confidence interval; CNN, convolutional neural network; ECG, electrocardiogram; F1, harmonic mean of precision and sensitivity; NPV, negative predictive value; OMI, occlusive myocardial infarction; PPV, positive predictive value. Model names follow Supplementary Table S1.

**Table 4:** Diagnoses of the false alarms (non-OMI ECGs flagged as OMI)

| **Non-OMI group** | **ECGs** | **ST-MEM, 99% sensitivity\*** | **Share flagged** | **ST-MEM, 95% sensitivity\*** | **Share flagged** | **ST-MEM, 90% specificity\*** | **Share flagged** | **ECG-SMART-NET, 95% sensitivity\*** | **Share flagged** |
|---|---|---|---|---|---|---|---|---|---|
| ***Discharge diagnosis (mutually exclusive)*** |  |  |  |  |  |  |  |  |  |
| STEMI (non-OMI) | 715 | 707 (7.2%) | 98.9% | 682 (13.0%) | 95.4% | 540 (31.2%) | 75.5% | 670 (8.7%) | 93.7% |
| NSTEMI (non-OMI) | 812 | 737 (7.5%) | 90.8% | 589 (11.2%) | 72.5% | 267 (15.4%) | 32.9% | 610 (7.9%) | 75.1% |
| Unstable angina | 6,213 | 3,360 (34.1%) | 54.1% | 1,556 (29.7%) | 25.0% | 371 (21.5%) | 6.0% | 2,613 (33.9%) | 42.1% |
| None of these | 9,067 | 5,058 (51.3%) | 55.8% | 2,418 (46.1%) | 26.7% | 551 (31.9%) | 6.1% | 3,825 (49.6%) | 42.2% |
| ***Overlapping flags*** |  |  |  |  |  |  |  |  |  |
| CTO | 957 | 739 (7.5%) | 77.2% | 528 (10.1%) | 55.2% | 208 (12.0%) | 21.7% | 612 (7.9%) | 63.9% |
| VF/VT flag | 792 | 659 (6.7%) | 83.2% | 448 (8.5%) | 56.6% | 146 (8.4%) | 18.4% | 533 (6.9%) | 67.3% |
| Paced rhythm flag | 320 | 245 (2.5%) | 76.6% | 165 (3.1%) | 51.6% | 32 (1.9%) | 10.0% | 198 (2.6%) | 61.9% |
| Previous PCI | 1,244 | 804 (8.2%) | 64.6% | 511 (9.7%) | 41.1% | 219 (12.7%) | 17.6% | 676 (8.8%) | 54.3% |
| PCI at this admission | 3,893 | 2,652 (26.9%) | 68.1% | 1,763 (33.6%) | 45.3% | 819 (47.4%) | 21.0% | 2,215 (28.7%) | 56.9% |
| All non-OMI ECGs | 16,807 | 9,862 (100.0%) | 58.7% | 5,245 (100.0%) | 31.2% | 1,729 (100.0%) | 10.3% | 7,718 (100.0%) | 45.9% |

*\*False alarms (% of all). Fine-tuned models, non-OMI ECGs of the five test folds pooled (thresholds from each fold's validation split). Each non-OMI ECG is assigned one discharge-diagnosis category (STEMI, then NSTEMI, then unstable angina, otherwise none of these); flags may overlap the categories and each other. % of all: share of the model's false alarms; share of group flagged: false-positive rate within that group. ST-MEM is the best foundation model and ECG-SMART-NET the best task-specific model.*
*Abbreviations: CTO, chronic total occlusion; ECG, electrocardiogram; NSTEMI, non-ST-elevation myocardial infarction; OMI, occlusive myocardial infarction; PCI, percutaneous coronary intervention; sens., sensitivity; spec., specificity; STEMI, ST-elevation myocardial infarction; VF, ventricular fibrillation; VT, ventricular tachycardia.*

In the subgroup analysis for OMI detection stratified according to STEMI and NSTEMI, we found that AUROC decreased in both subgroups for all models. Using ST-MEM as an example, AUROC decreased from 0.920 to 0.633 among STEMIs and 0.670 among NSTEMIs for ST-MEM in the fine-tuned evaluation and 0.889 to 0.582 among STEMIs and 0.632 among NSTEMIs for the linear probe evaluation. The results of this subgroup analysis can be found in **Table 5**. In our age- and sex-stratified fairness analysis of the four leading fine-tuned models, we found the lowest AUROCs in men aged 65 years and above, with best-to-worst group gaps of 0.066–0.072 (p = 0.001 for each model). The fairness analysis can be found in **Table 6**.

**Table 5:**
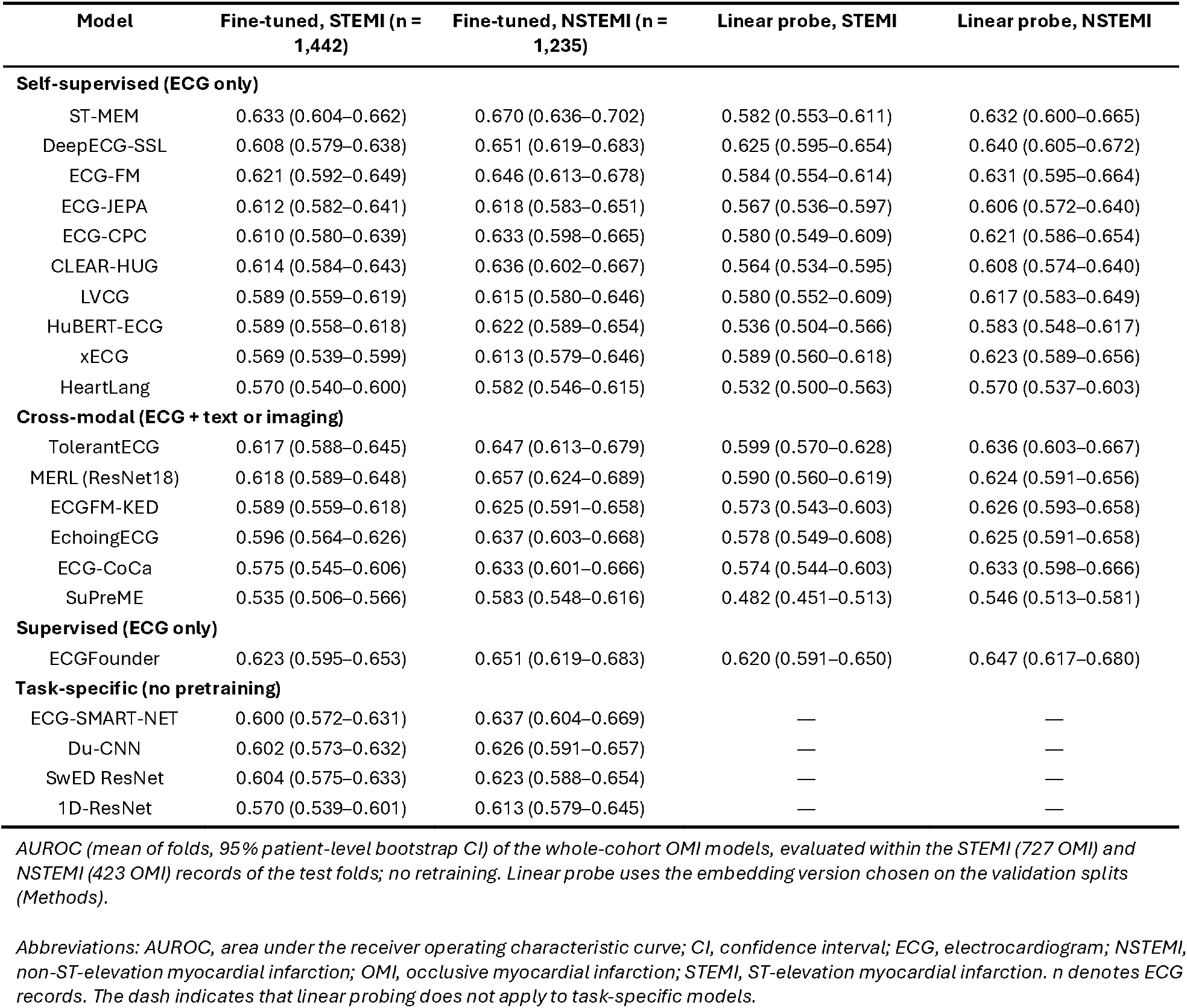
OMI discrimination within STEMI and within NSTEMI presentations.

**Table 6:** OMI discrimination by age and sex.

| **Model** | **Overall** | **Women <65** | **Men <65** | **Women ≥65** | **Men ≥65** | **Gap** |
|---|---|---|---|---|---|---|
| No. of ECGs / OMI | 17,958 / 1,151 | 2,714 / 61 | 5,478 / 475 | 4,430 / 194 | 5,336 / 421 |  |
| ST-MEM | 0.920 | 0.958 | 0.911 | 0.937 | **0.892** | 0.066 |
| DeepECG-SSL | 0.910 | 0.943 | 0.904 | 0.935 | **0.875** | 0.068 |
| ECGFounder | 0.901 | 0.942 | 0.895 | 0.915 | **0.870** | 0.072 |
| TolerantECG | 0.899 | 0.940 | 0.891 | 0.911 | **0.872** | 0.068 |

*Values are mean AUROCs across five patient-level test folds for the four leading fine-tuned models (seed 42). Bold identifies the group with the lowest AUROC for each model. Gap is the highest minus the lowest group AUROC; permutation P = 0.001 for each model. Women aged <65 years contributed 61 OMI records, limiting precision.*
*Abbreviations: AUROC, area under the receiver operating characteristic curve; ECG, electrocardiogram; OMI, occlusive myocardial infarction. Ages are in years. The count row gives ECG records followed by OMI records.*

In **Figure 4**, we compare the models based on label efficiency, calibration plots, and decision curves. In the label efficiency analysis, ECGFounder had the highest AUROC across all evaluated label fractions. For the four displayed models, calibration slopes ranged from 0.85 to 0.97, but the calibration curves departed from the ideal line, particularly at higher predicted probabilities. ST-MEM showed the highest net benefit across the evaluated threshold probabilities.

**Figure 4.**
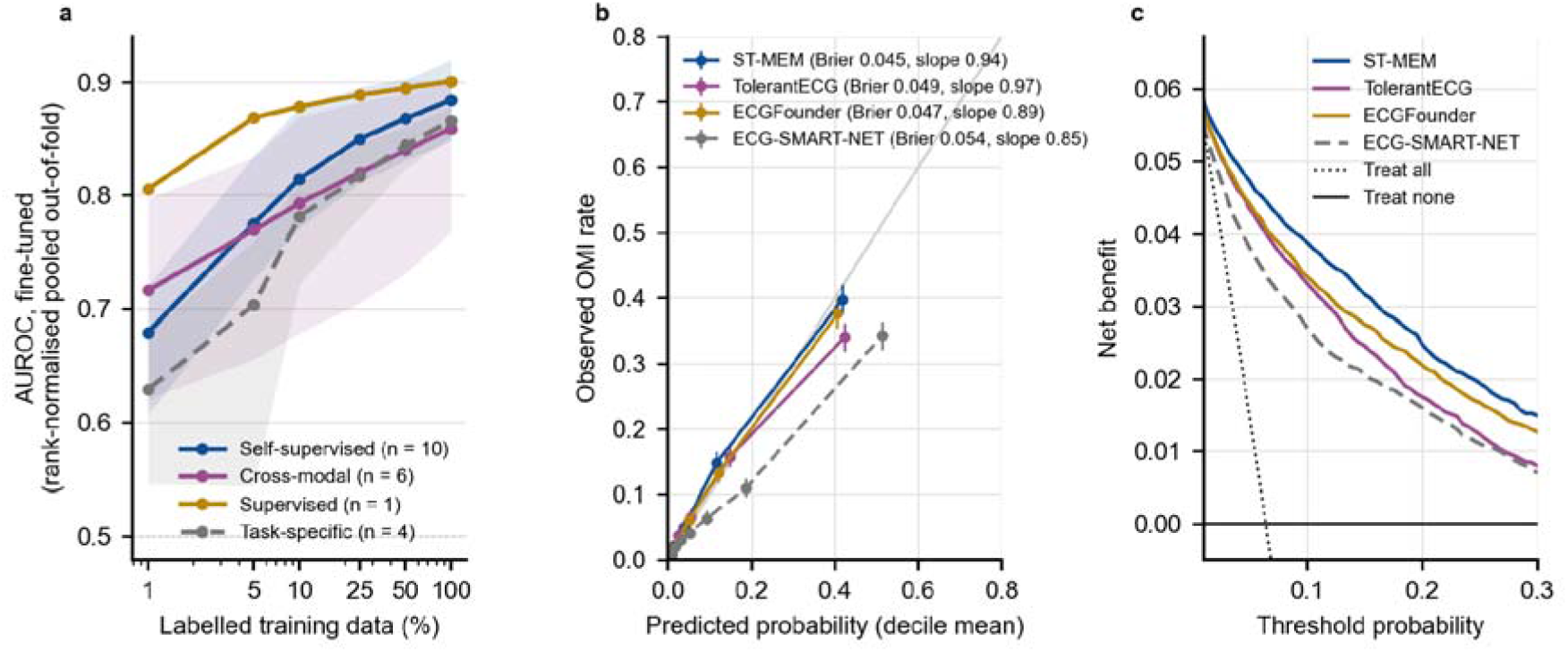
OMI label efficiency, calibration and decision curves. a, Rank-normalised pooled out-of-fold AUROC after fine-tuning with 1%, 5%, 10%, 25%, 50% and 100% of labelled training patients. Lines show the mean across models within each group and shaded bands show the range across models. The supervised group contains ECGFounder alone. Training subsets were nested and outcome-stratified; validation and test sets remained unchanged. b, Calibration for ST-MEM, TolerantECG, ECGFounder and ECG-SMART-NET, using deciles of pooled out-of-fold probabilities. Points compare mean predicted probability with the observed OMI rate; vertical bars show 95% Wilson CIs for the observed rate. The diagonal indicates ideal calibration. Brier scores and calibration slopes are given in the key. c, Decision curves showing net benefit across threshold probabilities, with treat-all and treat-none references. Abbreviations: AUROC, area under the receiver operating characteristic curve; CI, confidence interval; ECG, electrocardiogram; OMI, occlusive myocardial infarction. Model names follow Supplementary Table S1.

### Culprit vessel localisation

In **Figure 5**, we compare each model’s performance using rank-normalised pooled out-of-fold macro-AUROCs and mean-fold vessel-specific AUROCs. Across all fine-tuned models, we found the highest vessel-specific discrimination for LAD involvement, with ST-MEM achieving the best AUROC of 0.89 (95% CI 0.86-0.91). Discrimination was lower for multi-vessel involvement, with AUROCs ranging from 0.50 to 0.67. ECGFounder and TolerantECG had the highest numerical pooled macro-AUROCs. In **Figure 6**, we compare each model’s performance on label efficiency and calibration plots. In the label efficiency analysis, ECGFounder had the highest macro-AUROC across all evaluated label fractions. Calibration varied across culprit-vessel territories; no model consistently calibrated well for all culprit vessel locations.

**Figure 5.**
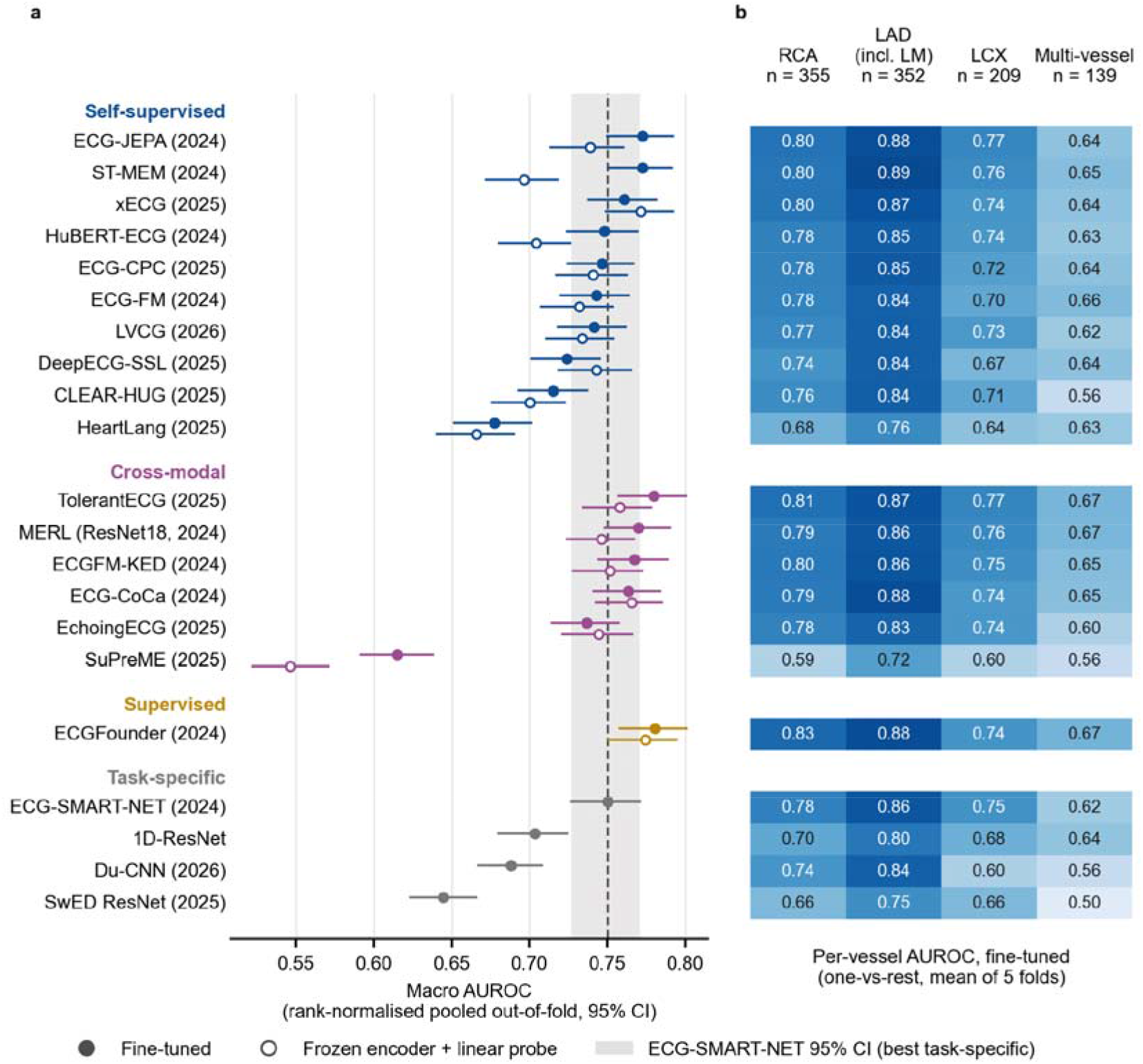
Culprit-vessel localisation across models and territories. We evaluated 1,055 OMI ECGs with an acute culprit code using five-fold patient-level cross-validation. a, Rank-normalised pooled out-of-fold macro one-versus-rest AUROCs, with 95% patient-level bootstrap CIs from 2,000 replicates, resampling patients within each test fold. Filled circles denote fine-tuning and open circles a frozen encoder with a linear probe. The dashed line and grey band indicate ECG-SMART-NET and its 95% CI. b, Mean-fold one-versus-rest AUROC for each culprit territory after fine-tuning. Territory counts are RCA 355, LAD including LM 352, LCX 209 and multi-vessel involvement 139. Localisation is conditional on reference OMI status and does not include errors from an OMI detection stage. Abbreviations: AUROC, area under the receiver operating characteristic curve; CI, confidence interval; ECG, electrocardiogram; LAD, left anterior descending artery; LCX, left circumflex artery; LM, left main coronary artery; OMI, occlusive myocardial infarction; RCA, right coronary artery. Model names follow Supplementary Table S1.

**Figure 6.**
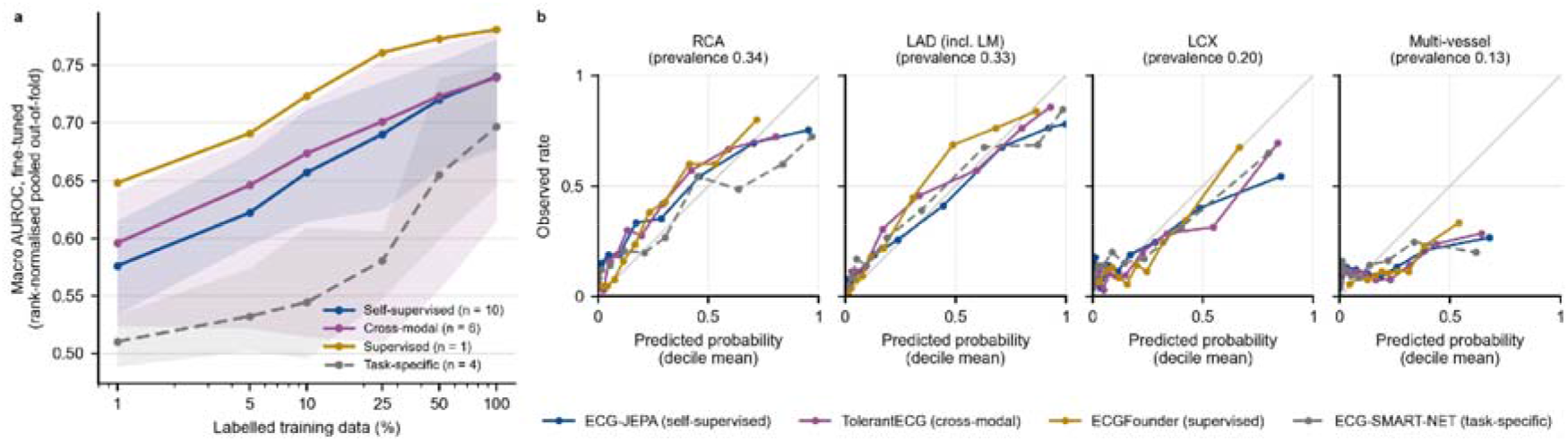
Culprit-vessel localisation label efficiency and calibration. a, Rank-normalised pooled out-of-fold macro one-versus-rest AUROC after fine-tuning with 1%, 5%, 10%, 25%, 50% and 100% of labelled training patients. Lines show the mean across models within each group and shaded bands the range across models; ECGFounder is the only supervised model. Training subsets were nested and outcome-stratified, with validation and test sets unchanged. b, Territory-specific calibration for ECG-JEPA, TolerantECG, ECGFounder and ECG-SMART-NET. Points show mean predicted probability and observed territory frequency in deciles of pooled out-of-fold probabilities. Diagonals indicate ideal calibration. Prevalences refer to the 1,055 OMI ECGs included in localisation. Abbreviations: AUROC, area under the receiver operating characteristic curve; ECG, electrocardiogram; LAD, left anterior descending artery; LCX, left circumflex artery; LM, left main coronary artery; OMI, occlusive myocardial infarction; RCA, right coronary artery. Model names follow Supplementary Table S1.

### Supplementary data

All receiver operating characteristic curves, calibration plots, and decision curves can be found in **Supplementary Material 5**. All calculated confusion matrices are in **Supplementary Material 6**. Lastly, we present the t-SNE of frozen pretrained embeddings, representations, and attributions in **Supplementary Material 7**.

## Discussion

The major contributions of our study are as follows: (1) this is the first systematic benchmark, to our knowledge, comparing a wide panel of AI-ECG models (including both FMs and TSMs) for angiographically-defined OMI detection, (2) we extend this to culprit vessel localisation, and (3) we are the first to evaluate age- and sex-based fairness for these tasks and to demonstrate that AI-ECG models may perform worse for men than women. Our results support that publicly accessible AI-ECG models can be adapted to OMI detection and subsequent localisation of culprit vessels; until now, most of the FMs in this study have not been benchmarked on the specific task of OMI detection, which has seen strong influence from proprietary algorithms such as PMCardio Queen of Hearts^31^ (QoH) and ARPI ECG Buddy^32^. Even the best human readers often struggle to perform at the task of OMI detection, despite decades of clinical experience and research within the STEMI-NSTEMI framework, with sensitivities sometimes below 50%^33^; AI, which is especially suited for subtle pattern recognition, represents an unheralded opportunity to make breakthrough progress for this elusive task. It is unclear to the medical community at large what role AI-ECG models will play in OMI detection in coming years^34^; this may range from complete replacement of the human clinician and the autonomous activation of the catheterisation laboratory to simple clinical decision support, e.g. ruling out of non-OMI ECGs using high sensitivity. Our study aims to understand the potential role of AI by evaluating the discrimination of state-of-the-art models for the OMI task, enriched by a discussion of crucial metrics including fairness, label efficiency, calibration, and net benefits, which matter to clinical implementation. We map our benchmarking of these AI-ECG models using the Chongqing dataset as the common yardstick and the possible subsequent clinical role of these models in **Figure 7**.

**Figure 7.**
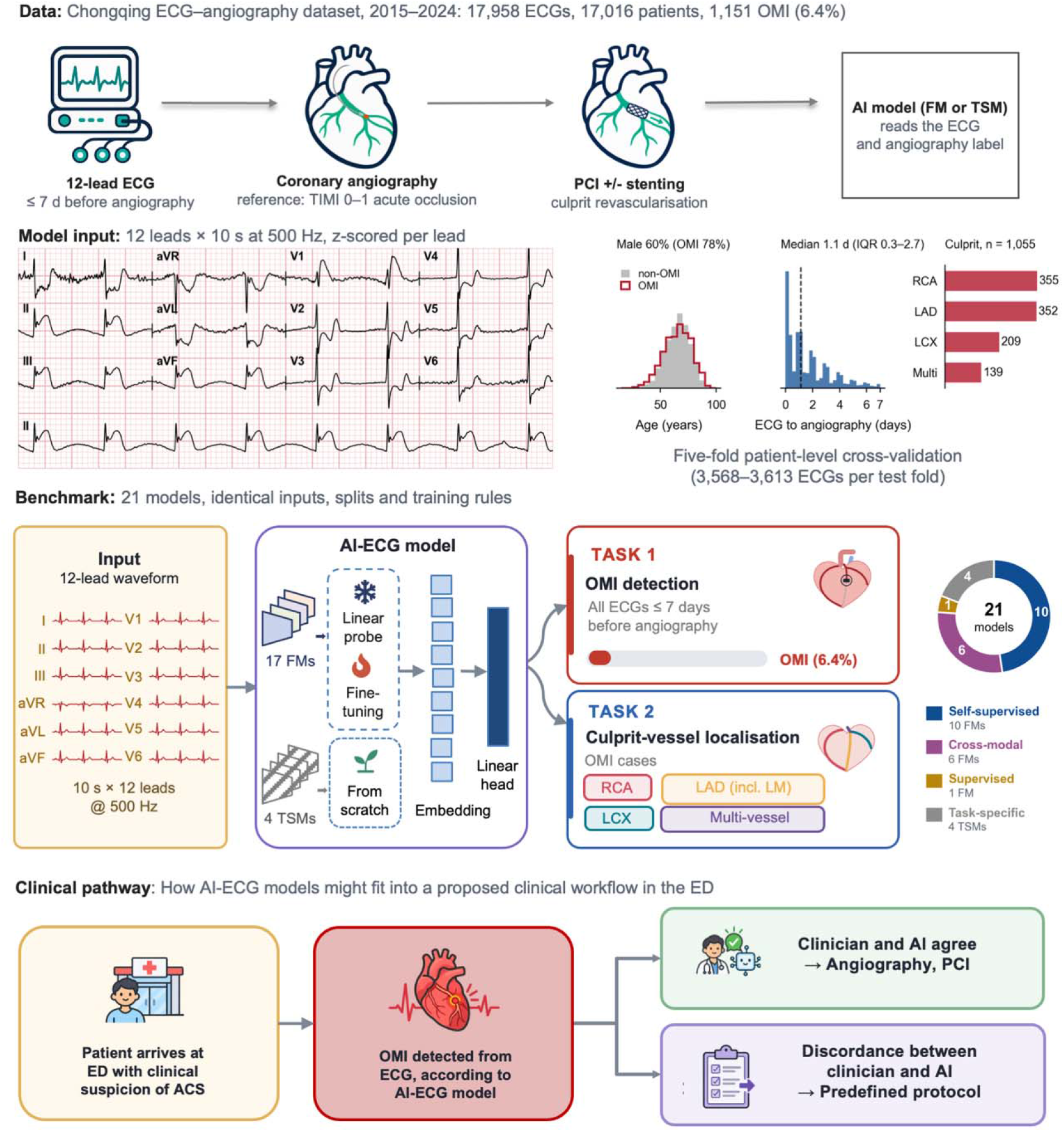
Benchmark design and proposed clinical role. The upper section places ECG acquisition within seven days before angiography in the source cohort, in which all patients underwent angiography. The middle section shows the benchmark comparing 17 foundation models and four task-specific models for OMI detection and culprit-vessel localisation. The bottom section illustrates a proposed emergency-care workflow, including a predefined protocol for discordant clinician–AI interpretations. This workflow is only conceptual and was not evaluated prospectively. Abbreviations: ACS, acute coronary syndrome; AI, artificial intelligence; aVF, augmented voltage foot lead; aVL, augmented voltage left-arm lead; aVR, augmented voltage right-arm lead; ECG, electrocardiogram; ED, emergency department; FM, foundation model; Hz, hertz; LAD, left anterior descending artery; LCX, left circumflex artery; LM, left main coronary artery; non-OMI, non-occlusive myocardial infarction; OMI, occlusive myocardial infarction; PCI, percutaneous coronary intervention; RCA, right coronary artery; s, seconds; TIMI, Thrombolysis in Myocardial Infarction; TSM, task-specific model; UA, unstable angina. I–III are standard limb leads and V1–V6 are precordial leads.

In our benchmark study, the best performing FM, ST-MEM, achieved an AUROC 0.920 (95% CI 0.912–0.927) after fine-tuning. While this result is within the range of commercial, closed-source models such as the QoH^31^, which reported an AUROC of 0.938 (95%CI 0.924-0.951), it must be noted that validation for each model was performed on different datasets and ECG input formats, thus the AUROCs cannot be directly or fairly compared. Overall, the AUROCs of benchmarked AI-ECG models range from about 0.85 to 0.92, with SuPreME as an outlier with a lower AUROC 0.768 (95% CI 0.754–0.781). This shows promising discriminative ability and technical feasibility, but there is also room for improvement. Selected FMs outperformed the strongest TSM; this advantage was not consistent across all models and increased with fine-tuning. Observed label efficiencies highlight that some FMs may be especially valuable if angiographically defined labels are scarce and expensive to obtain. These findings hence indicate good performance with fewer labelled training patients while retaining a fully labelled validation set for model selection and early stopping. It is interesting to note that the QoH is a TSM; future researchers and institutions seeking to develop AI-assisted protocols for OMI detection should evaluate if FMs are more cost-efficient in the long run^35^ by trialing resource use.

Our benchmark also highlights that at the preset sensitivity of 95% for ST-MEM, the trade-off was 292 false alarms for every 1000 ECGs. This high rate must be interpreted considering two caveats. First, due to being an angiographic cohort rather than an Emergency Department cohort, the Chongqing dataset had imbalanced data (6.41% OMI), contributing to a greater proportion of false alarms. Second, in our false alarm analysis, about a quarter were labelled as STEMI or NSTEMI, while the rest were labelled unstable angina (UA) or none of the above (non-ACS). A few ECGs contain clear red-flag features: FA02 (labelled STEMI) and FA16 (labelled non-ACS) show ECG patterns suggestive of inferior OMI but are labelled as non-OMI. The Chongqing dataset is limited due to the lack of numerical troponin values and a strict OMI definition (not including TIMI flow grade 2-3 with high peak troponin); we attempted to contact the authors for clarification but were unsuccessful. ECGs were recorded within the 7-day time interval before CAG, hence some OMIs might have received non-OMI labels instead because of recanalisation, whether spontaneous or facilitated. Some false alarms may ultimately represent cases of NSTEMI or unstable angina with active ischaemia. While these are treated as false positives for the strict endpoint of TIMI 0-1 flow, these alarms may still act as clinical alerts for high-risk ECGs requiring prompt care. Regardless, future implementations of AI-ECG models will benefit from better explainability to bridge the gap between AI and clinical knowledge.

ST-MEM achieved the lowest Brier score (0.045; 95% CI 0.042–0.047), although its calibration curve showed departures from ideal calibration, while for the decision curve analysis, the model provided the highest net benefit across the threshold probabilities. Strong results from ST-MEM across the board could be because of the model’s learned spatio-temporal representations, which especially aid the OMI task. For the STEMI and NSTEMI subgroups, AUROC was lower than in the full cohort for every model, indicating that distinguishing OMI from non-OMI is harder among patients already having AMI. ECG patterns within these subgroups may be more similar and AI-ECG models may rely on STEMI features for OMI diagnosis to some extent. We also went on to evaluate fairness; there was reduced discrimination in men, especially older men. We postulate that this might reflect a higher prevalence of baseline confounders, such as prior infarctions and inherent physiological differences such as naturally higher baseline ST-segment amplitudes found in males. These factors may mimic or mask subtle occlusion patterns, aligning with recent literature highlighting such systematic vulnerabilities in AI-ECG models^12^. However, the exact reasons for these disparities and effective strategies to mitigate this require future investigation. Finally, culprit vessel localisation also achieved useful discrimination, particularly for the LAD. In OMIs with concomitant chronic total occlusions, accurate culprit vessel predictions may guide the interventional cardiologist in the choice of vessel for PCI^11^.

The major strengths of our study are: (1) This is the first benchmark using a public OMI dataset with a common evaluation pipeline, (2) the large number of AI-ECG models included within this benchmark, representing the plethora of model approaches in the present literature, and (3) the depth of analysis into the relevant and specific clinical task of OMI detection. We highlight that even though performance at the F1-optimal threshold seemed to exceed the human experts in this study, the rate of false alarms was numerically high; false alarms increase cognitive load, and at worst, may lead to unnecessary and harmful interventions^36^. Hence, AUROC is not the full story; previous evaluations of AI-ECG models focus heavily on AUROC, but we urge that AUROC must be interpreted carefully with other diagnostic measures including precision, following the guidance from recent literature for use of medical AI^37^. In populations with low OMI prevalence, AI-ECG models with high AUROC may have unacceptable false alarm rates. The implications for these findings are that clinical pathways using AI-ECG models should (1) maximise pre-test probability through a carefully selected patient population, such as patients with high suspicion of ACS, (2) have a predefined protocol for discordant clinician-AI ECG interpretations, such as serial ECGs, and (3) deliberately tune the operating thresholds to match the intended clinical use case; e.g. a high-sensitivity threshold for preventing missed OMIs, or a high-specificity threshold for autonomously triggering catheterisation laboratory activation pathways.

The major limitations of our study are, following from the Chongqing dataset: (1) the missing data on troponins, (2) the inclusion of ECGs recorded up to 7 days prior to an angiography also introduces significant temporal confounding, (3) the cohort comprised patients who underwent CAG at one centre, which was not representative of a more general ED population, and (4) there was no independent external cohort. Despite the limitations of the Chongqing dataset, at present, it is the only publicly available dataset to our knowledge which can be used for benchmarking the OMI detection task. We also did not evaluate three eligible FMs, ESI, ProbMED, and MoRE because of computational constraints, although each model shared its pretraining paradigm and backbone with a model included in this benchmark. Lastly, we did not evaluate proprietary models in a head-to-head comparison with the open-source AI-ECG models.

In conclusion, we found that AI-ECG models could be adapted to detect angiographically defined OMI, where selected FMs outperform TSMs under a common evaluation protocol, and may assist culprit vessel localisation. However, the substantial false-alarm burden at higher sensitivities and reduced discrimination for older men limit immediate clinical use. There was also limited discrimination for STEMI and NSTEMI subgroups. External, prospective evaluation is urgently needed to decide if AI-ECG models can improve OMI detection within emergency care pathways.

## Methods

### Benchmarks and dataset

We conducted a retrospective benchmark for the two main clinical tasks, OMI detection and culprit vessel localisation, using the public ECG dataset reported by Du et al.^14^. This dataset represented a retrospective cohort of patients who underwent CAG at the First Affiliated Hospital of Chongqing Medical University from December 2015 to May 2024, with 10-second, 12-lead ECGs recorded within 7 days before CAG sampled at 500 Hz. This dataset comprised a publicly available partition which could be used for development or training and a test partition withheld by the study authors. We conducted 5-fold patient-level cross-validation on the development partition, with patients stratified by age band and sex and assigned deterministically using an MD5 hash with salt 42. For each fold, three groups were used for training (60%), the next group for validation (20%), and the last for testing (20%). All ECGs from each unique patient remained within the same fold, every ECG was tested once, and all models used identical splits. We then also used the online platform by Du et al. to compare models against the withheld test partition; only OMI detection was assessed as the platform’s vessel endpoint did not match our acute culprit territory definition.

### Model selection, adaptation, and training

We screened 146 candidate FMs, of which 19 met the eligibility criteria and 16 were evaluated. We included FMs for which: (1) code and pretrained weights were publicly downloadable without request; (2) the released weights represented a pretrained encoder rather than a downstream fine-tuned model; (3) the encoder accepted raw ECG waveforms alone at inference and had been evaluated on at least two downstream tasks or datasets; (4) pretraining used adult ECGs with at least eight leads; and (5) the model was first publicly released between 1 January 2024 and 30 September 2026. We retained one model per pretraining group and encoder lineage. We excluded single-lead, wearable, ECG-image and ECG–language generative models, inaccessible weights and models outside the eligibility period. PCLR and MMCL-ECG-CMR were excluded because their first public releases preceded the eligibility window. Three eligible FMs, ESI, ProbMED and MoRE, were not evaluated because of computational constraints. We additionally included LVCG, an internally developed model with non-public weights, as an exception to the public-weight requirement, giving 17 FMs. Following a recent review^35^, we grouped FMs as self-supervised ECG-only (n = 10), cross-modal (n = 6), or supervised ECG-only (n = 1). We screened 35 candidate TSMs and evaluated all 4 eligible models. We included TSMs that: (1) had been developed and validated for OMI detection against angiography or served as the reference model in the source dataset publication; (2) could be trained on raw 12-lead ECG waveforms using publicly available code or a fully specified architecture; and (3) required ECG-only input. These comprised ECG-SMART-NET, SwED ResNet from Gustafsson et al.^11^, the 1D-ResNet comparator from the ECG-SMART-NET study, and Du-CNN, our implementation of the model proposed by Du et al. All TSMs were trained from random initialisation. A flowchart for model selection is in **Supplementary Material 8.**

Each recording was standardised per lead to mean 0 and standard deviation 1. Model-specific wrappers then applied the required sampling rate, duration or crop, lead order and lead subset. SuPreME also applied native record-wise minimum–maximum scaling. For each FM, we trained a linear classifier over a frozen encoder or the same classifier with end-to-end fine-tuning. Fine-tuning adapts a pretrained ECG model to detect OMI by updating some or all of its internal parameters, whereas linear probing keeps the pretrained model fixed. We included both approaches to examine how well pretrained ECG features already separate OMI from non-OMI (linear probe) and how much performance improves when those features are adapted to the task (fine-tuning). We used Adam without weight decay, a head learning rate of 10−3 and encoder learning rate of 10−4, halved on a validation plateau. If loss remained flat after two epochs, all folds were repeated at 10−5; this applied to ECG-FM and DeepECG-SSL. Batch size was 128, or 32 where required for ST-MEM, ECG-JEPA and xECG. Training stopped after 8 epochs without validation-AUROC improvement, up to 50 epochs. We used unweighted binary cross-entropy for OMI and class-balanced cross-entropy for localisation. TSMs were trained end-to-end. All runs used seed 42. For linear probing, we compared native embeddings with embeddings standardised per dimension using the corresponding training partition’s mean and standard deviation. For each model and task, we selected one embedding version using the mean validation AUROC across all five cross-validation rotations at 100% training labels and used that version across all rotations and training-label fractions. Label-efficiency analyses used nested, outcome-stratified samples of 1%, 5%, 10%, 25%, 50% and 100% of training patients, with validation and test sets unchanged.

For the hidden-label test, each fine-tuned model was retrained using 14,359 development ECGs, with 3,599 ECGs reserved for validation. We selected the F1-maximising validation threshold and submitted binary predictions for the 1,995 withheld ECGs. Lastly, we compared F1 with the CNN and two ECG experts in Du et al.

### Endpoints and metrics

The primary endpoint was the released binary OMI label, defined as acute culprit-vessel occlusion with TIMI flow grade 0–1 before PCI. The secondary endpoint was the acute culprit location for each OMI-labelled ECG. We mapped the released coronary segments to RCA, LAD (including left main and diagonal branches), LCX (including obtuse marginal branches), or multi-vessel involvement. OMI-labelled ECGs without an acute code-1 vessel were excluded from the localisation analysis. For both clinical tasks, we sought to assess performance based on discrimination and calibration, in keeping with guidance by Van Calster et al^37^.

For OMI detection, our primary metrics were mean-fold AUROC and pooled out-of-fold AUROC after within-fold rank normalization, mean-fold and pooled out-of-fold AUPRC, mean-fold Brier score for overall probabilistic performance, and performance at a specified clinical operating point. We chose to set the operating point to achieve a sensitivity of 95% to reflect the clinical importance of detecting OMI; we also explored various operating points using target sensitivities of 99% and 90%. Thresholds for clinical operating points were selected on each validation fold and applied unchanged to its test fold. For evaluation using the test partition, the operating point was the F1-optimal threshold. We conducted a further analysis of false alarms, grouped hierarchically as STEMI, NSTEMI, unstable angina or none of these, with other clinical features treated as overlapping flags. We also evaluated the discrimination of OMI within the released STEMI and NSTEMI diagnostic subgroups. Our secondary metrics included label efficiency analysis, calibration plots and indices, and decision-curve analysis with net benefit. Calibration plots used deciles of pooled out-of-fold probabilities. We also performed a fairness analysis for OMI detection stratifying by age and sex. For culprit-vessel localisation, we evaluated by cross-validation only, and our primary outcomes were macro one-versus-rest and territory-specific AUROCs. Our secondary outcomes included label efficiency and calibration; decision-curve analysis was not performed.

### Statistical analysis

Continuous baseline variables were summarised as mean±standard deviation or median and interquartile range, and categorical variables as counts and percentages per ECG. Baseline comparisons used Welch’s t-test for age and χ^2^ tests for categorical variables without adjustment for repeated ECGs. We obtained 95% confidence intervals from 2,000 patient-level bootstrap replicates, resampling patients within each test fold and retaining their ECGs. The same replicates were used for all models, with rank normalisation and ranks recomputed each time. These intervals reflect test-set sampling but not training-seed uncertainty. Each FM was compared with ECG-SMART-NET using the paired bootstrap difference in pooled AUROC and a two-sided bootstrap P value. We applied Holm correction^38^ across the 17 comparisons separately for fine-tuning and linear probing; adjusted P < 0.05 defined better or worse performance, and other comparisons were considered statistically indistinguishable. As a supplementary analysis, we applied paired DeLong tests to pooled rank-normalised scores with Holm correction. Because conventional DeLong inference assumes independent observations and approximately 5% of patients contributed multiple ECGs, we treated this analysis as supportive. Analyses used Python with PyTorch 2.13.0, NumPy 2.5.2, scikit-learn 1.9.0, SciPy 1.18.0 and pandas 3.0.5.

### Ethics statement

The source study for the Chongqing dataset held its own ethics approval; written informed consent was waived since the study was retrospective with no identifiers. We analysed the publicly released, de-identified dataset. There was no participant contact or new data collection. Generative artificial intelligence was used for assistance with manuscript editing, but the final manuscript and its scientific content, analyses, and interpretations were reviewed and approved by the authors.

## Data Availability

The dataset analysed in this study was released by Du et al. (Sci Data 2026;13:1009; doi:10.1038/s41597-026-07278-0) and is publicly available for access from the Figshare platform (https://doi.org/10.6084/m9.figshare.29925314). It contains 19,955 12-lead ECGs from the First Affiliated Hospital of Chongqing Medical University, with angiography-based labels. Labels of the held-out test partition (1,995 ECGs) are withheld by the dataset providers; our predictions for this partition were scored on the providers’ online evaluation platform (http://39.105.59.221:8080/). No new patient data were collected for this study. Aggregate results (all metrics with confidence intervals, and the summary data needed to redraw every figure) are provided in the code repository. Patient-level predictions and fine-tuned model weights are derived from the dataset and are not redistributed.

## Code Availability

The code for data preparation, model training and evaluation, statistical analysis, all figures and tables are available on request from https://github.com/ekkichen2002/OMI-bench. The pretrained weights of each FM were obtained from the source listed in the repository, pinned to a fixed revision and verified by SHA-256 checksum. Code written for this study is released under the MIT licence; third-party model code keeps its own licence. Analyses used Python with PyTorch 2.13.0, NumPy 2.5.2, scikit-learn 1.9.0, SciPy 1.18.0 and pandas 3.0.5.

## Data Availability

The dataset analysed in this study was released by Du et al. (Sci Data 2026;13:1009; doi:10.1038/s41597-026-07278-0) and is publicly available for access from Figshare platform (https://doi.org/10.6084/m9.figshare.29925314). It contains 19,955 12-lead ECGs from the First Affiliated Hospital of Chongqing Medical University, with angiography-based labels. Labels of the held-out test partition (1,995 ECGs) are withheld by the dataset providers; our predictions for this partition were scored on the providers' online evaluation platform (http://39.105.59.221:8080/). No new patient data were collected for this study. Aggregate results (all metrics with confidence intervals, and the summary data needed to redraw every figure) are provided in the code repository. Patient-level predictions and fine-tuned model weights are derived from the dataset and are not redistributed.

## Acknowledgements

The authors have no additional acknowledgements.

