## Supplementary Material 1 for "Benchmarking electrocardiogram foundation and task-specific models for occlusive myocardial infarction detection and culprit vessel localisation"

**Supplementary Material 1. Benchmarked foundation models and task-specific models**

**Table S1. Training signal, pretraining objective and size of the 21 ECG models**

| **Model** | **Pretraining modality** | **Backbone** | **Pretraining objective** | **Pretraining samples** | **Parameters** |
| --- | --- | --- | --- | --- | --- |
| ***Self-supervised (ECG only)*** | | | | | |
| *Masked reconstruction* | | | | | |
| ST-MEM | ECG | Transformer | Masked autoencoder | 188k^c^ | 85.2M |
| CLEAR-HUG | ECG | Transformer | Masked autoencoder (heartbeat tokens) | 800k^b^ | 47.7M |
| LVCG ‡ | ECG | CNN + GRU | Masked-lead reconstruction (latent vectorcardiogram) | 800k^b^ | 14.6M |
| HeartLang | ECG | Transformer | Masked prediction of VQ tokens | 720k^b^ | 38.3M |
| HuBERT-ECG | ECG | CNN + Transformer | Masked prediction of cluster targets | 9.1M^d^ | 92.8M § |
| *Masked + contrastive* | | | | | |
| ECG-FM | ECG | CNN + Transformer | wav2vec 2.0 | 699k^e^ | 90.4M |
| DeepECG-SSL | ECG | CNN + Transformer | wav2vec 2.0 | 1.9M^i^ | 90.4M |
| *Masked + latent prediction / self-distillation* | | | | | |
| ECG-JEPA | ECG | Transformer | Joint-embedding predictive architecture | 174k^c^ | 85.4M |
| xECG | ECG | xLSTM | SimDINOv2: self-distillation + masked-patch latent prediction | 8.2M^f^ | 57.0M |
| *Contrastive* | | | | | |
| ECG-CPC | ECG | SSM | Contrastive predictive coding | 10.7M^a^ | 2.9M |
| ***Cross-modal (ECG + text or imaging)*** | | | | | |
| MERL | ECG + report text | CNN (ResNet-18) | ECG–report and ECG–ECG contrastive | 772k^b^ | 3.8M |
| ECG-CoCa | ECG + report text | Transformer | ECG–report contrastive + captioning | 805k^g^ | 86.0M |
| ECGFM-KED | ECG + report text | CNN | Signal–text–label contrastive + label classification | 800k^b^ | 7.9M |
| TolerantECG | ECG + report text | CNN | ECG–report contrastive + masked self-distillation | 800k^b^ | 26.8M |
| EchoingECG | ECG + text, echo | CNN | Probabilistic contrastive distillation from an echo vision–language teacher | 88k^h^ | 125.8M |
| SuPreME | ECG + label text | Transformer | Classification on 295 LLM-extracted report labels, text label queries | 772k^b^ | 5.4M |
| ***Supervised (ECG only)*** | | | | | |
| ECGFounder | ECG | CNN | Classification on 150 physician-confirmed labels | 10.8M^a^ | 30.6M |
| ***Task-specific (no pretraining)*** | | | | | |
| ECG-SMART-NET | — | CNN | — | — | 7.0M |
| Du-CNN | — | CNN | — | — | 0.89M |
| SwED ResNet | — | CNN | — | — | 6.9M |
| 1D-ResNet | — | CNN | — | — | 3.8M |

Models are grouped by the training signal of pretraining (ECG alone, ECG paired with another modality, or diagnostic labels); within self-supervised models, sub-headings give the objective (Supplementary Fig. 8). Cross-modal models are pretrained with paired report text or imaging; two of them (ECGFM-KED, SuPreME) also use labels derived from the paired reports, with the label text as queries. Supervised: classification on diagnostic labels from the ECG alone. Parameters: encoder parameters used in the forward pass in this study (pretraining-only modules such as decoders, quantisers and mask tokens, and the task head, excluded). Pretraining data: a HEEDB; b MIMIC-IV-ECG; c Chapman, Ningbo, CODE-15; d multiple sources including CODE and MIMIC-IV-ECG; e MIMIC-IV-ECG, PhysioNet 2021; f CODE, Chapman, Ningbo, INCART; g MIMIC-IV-ECG, CSN, SPH (paper reports 805k pairs; dataset counts sum to 850k); h MIMIC-IV-ECG + MIMIC-ECHO pairs; i MHI (private), CODE-15%, MIMIC-IV-ECG. ‡ LVCG weights not public (developed by the authors). § Counted by module (93.1M total minus the pretraining-only projection, label and mask embeddings), because LayerDrop skips Transformer layers in any single training-mode forward pass.

Abbreviations: CNN, convolutional neural network; CODE, Clinical Outcomes in Digital Electrocardiology; CSN, Chapman–Shaoxing–Ningbo; ECG, electrocardiogram; GRU, gated recurrent unit; HEEDB, Harvard–Emory ECG Database; INCART, St Petersburg Institute of Cardiological Technics database; k, thousand; LLM, large language model; M, million; MHI, Montreal Heart Institute; MIMIC, Medical Information Mart for Intensive Care; SPH, Shandong Provincial Hospital; SSM, state-space model; VQ, vector quantisation; xLSTM, extended long short-term memory. Echo denotes echocardiography. Model and dataset names retain their published forms. CODE-15% denotes the released 15% subset of CODE. The dash indicates not applicable.
