## Supplementary Material 2 for "Benchmarking electrocardiogram foundation and task-specific models for occlusive myocardial infarction detection and culprit vessel localisation"

**Supplementary Material 2. OMI detection: foundation models versus the best task-specific model**

**Table S2. Each foundation model versus the best task-specific model (ECG-SMART-NET) for OMI detection**

| **Model** | **Fine-tuned: AUROC difference (95% CI)** | **p (Holm)** | **Linear probe: AUROC difference (95% CI)** | **p (Holm)** |
| --- | --- | --- | --- | --- |
| ***Self-supervised (ECG only)*** | | | | |
| ST-MEM | +0.041 (+0.034 to +0.049) | <0.01 | +0.010 (+0.001 to +0.019) | 0.102 |
| DeepECG-SSL | +0.031 (+0.023 to +0.040) | <0.01 | +0.016 (+0.006 to +0.026) | <0.01 |
| ECG-FM | +0.019 (+0.011 to +0.027) | <0.01 | -0.012 (-0.022 to -0.003) | 0.040 |
| ECG-JEPA | +0.011 (+0.003 to +0.019) | 0.028 | -0.009 (-0.018 to +0.000) | 0.116 |
| ECG-CPC | +0.010 (+0.004 to +0.017) | 0.030 | -0.015 (-0.024 to -0.006) | <0.01 |
| CLEAR-HUG | +0.009 (+0.001 to +0.017) | 0.160 | -0.027 (-0.038 to -0.016) | <0.01 |
| LVCG | -0.006 (-0.013 to +0.001) | 0.230 | -0.034 (-0.042 to -0.026) | <0.01 |
| HuBERT-ECG | -0.008 (-0.016 to -0.000) | 0.160 | -0.079 (-0.091 to -0.068) | <0.01 |
| xECG | -0.015 (-0.024 to -0.007) | 0.009 | +0.007 (-0.001 to +0.015) | 0.116 |
| HeartLang | -0.030 (-0.040 to -0.021) | <0.01 | -0.069 (-0.081 to -0.058) | <0.01 |
| ***Cross-modal (ECG + text or imaging)*** | | | | |
| TolerantECG | +0.021 (+0.014 to +0.028) | <0.01 | +0.011 (+0.003 to +0.018) | 0.030 |
| MERL (ResNet18) | +0.012 (+0.005 to +0.019) | 0.009 | -0.018 (-0.027 to -0.009) | <0.01 |
| ECGFM-KED | +0.004 (-0.003 to +0.012) | 0.262 | -0.025 (-0.034 to -0.016) | <0.01 |
| EchoingECG | -0.013 (-0.021 to -0.005) | 0.030 | -0.032 (-0.041 to -0.023) | <0.01 |
| ECG-CoCa | -0.027 (-0.036 to -0.017) | <0.01 | -0.015 (-0.024 to -0.006) | <0.01 |
| SuPreME | -0.111 (-0.123 to -0.097) | <0.01 | -0.213 (-0.230 to -0.196) | <0.01 |
| ***Supervised (ECG only)*** | | | | |
| ECGFounder | +0.023 (+0.015 to +0.030) | <0.01 | +0.017 (+0.010 to +0.025) | <0.01 |

Difference in rank-normalised pooled out-of-fold AUROC to ECG-SMART-NET (fine-tuned), with 95% CI and two-sided p from a paired patient-level bootstrap (2,000 replicates, patients resampled within each test fold); p values Holm-adjusted over the 17 foundation models of each column. With 2,000 replicates the smallest attainable adjusted p is 0.0085, shown as <0.01. A paired DeLong test on the same pooled scores (which treats ECGs as independent) gave the same conclusion for every comparison.

Abbreviations: AUROC, area under the receiver operating characteristic curve; CI, confidence interval; ECG, electrocardiogram; OMI, occlusive myocardial infarction. P values are Holm-adjusted. Model names follow Supplementary Table S1.
