## Supplementary Material 3 for "Benchmarking electrocardiogram foundation and task-specific models for occlusive myocardial infarction detection and culprit vessel localisation"

**Supplementary Material 3. Further operating points and secondary metrics**

**Table S3. Operating points of the fine-tuned models for OMI detection**

| **Model** | **Specificity at 95% sensitivity** | **PPV** | **NPV** | **False alarms per 1,000** | **Sensitivity at 90% specificity** | **PPV** | **NPV** | **Missed OMI per 1,000** |
| --- | --- | --- | --- | --- | --- | --- | --- | --- |
| ***Self-supervised (ECG only)*** | | | | | | | | |
| ST-MEM | **0.688 (0.681–0.695)** | **0.174** | **0.995** | **292** | **0.775 (0.750–0.799)** | **0.340** | **0.983** | **14.5** |
| DeepECG-SSL | 0.676 (0.669–0.684) | 0.167 | 0.994 | 303 | 0.730 (0.704–0.756) | 0.330 | 0.980 | 17.3 |
| ECG-FM | 0.590 (0.583–0.598) | 0.137 | 0.993 | 383 | 0.709 (0.682–0.735) | 0.325 | 0.978 | 18.9 |
| ECG-JEPA | 0.609 (0.602–0.616) | 0.142 | 0.992 | 366 | 0.679 (0.650–0.705) | 0.312 | 0.976 | 20.7 |
| ECG-CPC | 0.541 (0.533–0.549) | 0.124 | 0.993 | 430 | 0.698 (0.671–0.725) | 0.318 | 0.977 | 19.4 |
| CLEAR-HUG | 0.552 (0.544–0.560) | 0.126 | 0.993 | 419 | 0.669 (0.641–0.695) | 0.317 | 0.975 | 21.3 |
| LVCG | 0.522 (0.515–0.530) | 0.120 | 0.993 | 447 | 0.623 (0.593–0.650) | 0.303 | 0.972 | 24.3 |
| HuBERT-ECG | 0.498 (0.490–0.506) | 0.115 | 0.994 | 469 | 0.621 (0.591–0.648) | 0.296 | 0.972 | 24.4 |
| xECG | 0.499 (0.491–0.506) | 0.114 | 0.991 | 469 | 0.608 (0.581–0.636) | 0.295 | 0.971 | 25.1 |
| HeartLang | 0.493 (0.485–0.500) | 0.112 | 0.991 | 475 | 0.567 (0.538–0.597) | 0.274 | 0.968 | 27.8 |
| ***Cross-modal (ECG + text or imaging)*** | | | | | | | | |
| TolerantECG | 0.618 (0.611–0.626) | 0.146 | 0.994 | 358 | 0.694 (0.667–0.721) | 0.317 | 0.977 | 19.7 |
| MERL (ResNet18) | 0.573 (0.565–0.581) | 0.133 | 0.993 | 400 | 0.681 (0.653–0.708) | 0.318 | 0.976 | 20.6 |
| ECGFM-KED | 0.549 (0.541–0.557) | 0.127 | 0.994 | 422 | 0.636 (0.608–0.664) | 0.314 | 0.973 | 23.3 |
| EchoingECG | 0.442 (0.434–0.449) | 0.105 | 0.992 | 523 | 0.621 (0.594–0.649) | 0.300 | 0.972 | 24.3 |
| ECG-CoCa | 0.456 (0.449–0.464) | 0.107 | 0.991 | 510 | 0.569 (0.540–0.598) | 0.289 | 0.968 | 27.7 |
| SuPreME | 0.329 (0.321–0.336) | 0.088 | 0.988 | 628 | 0.366 (0.338–0.393) | 0.195 | 0.954 | 40.7 |
| ***Supervised (ECG only)*** | | | | | | | | |
| ECGFounder | 0.604 (0.597–0.612) | 0.141 | 0.994 | 371 | 0.713 (0.685–0.740) | 0.328 | 0.979 | 18.5 |
| ***Task-specific (no pretraining)*** | | | | | | | | |
| ECG-SMART-NET | 0.541 (0.533–0.549) | 0.124 | 0.993 | 430 | 0.654 (0.627–0.681) | 0.309 | 0.974 | 22.2 |
| Du-CNN | 0.468 (0.460–0.475) | 0.109 | 0.992 | 498 | 0.631 (0.602–0.657) | 0.301 | 0.973 | 23.7 |
| SwED ResNet | 0.501 (0.493–0.509) | 0.115 | 0.993 | 467 | 0.601 (0.572–0.630) | 0.287 | 0.970 | 25.7 |
| 1D-ResNet | 0.438 (0.431–0.447) | 0.104 | 0.991 | 526 | 0.570 (0.541–0.598) | 0.282 | 0.968 | 27.6 |

1,151 OMI among 17,958 ECGs; 5-fold patient-level cross-validation (seed 42); 95% CIs from a patient-level bootstrap (2,000 replicates, resampling within each test fold). Thresholds were chosen on each fold's validation split to reach the target sensitivity or specificity and applied unchanged to its test split, so the achieved test values can differ slightly from the target. Specificity, sensitivity, PPV and NPV: mean over folds (95% CI for the first of each block). Counts per 1,000 ECGs: pooled over the five test folds. Further operating points: Table S4. Bold: best in column.

Abbreviations: CI, confidence interval; ECG, electrocardiogram; NPV, negative predictive value; OMI, occlusive myocardial infarction; PPV, positive predictive value. Model names follow Supplementary Table S1.

**Table S4. Further operating points of the fine-tuned models**

| **Model** | **Sensitivity at 95% specificity** | **Sensitivity at 85% specificity** | **Sensitivity at 80% specificity** | **Specificity at 99% sensitivity** | **Specificity at 90% sensitivity** | **Achieved sensitivity (target 99%)** | **Achieved sensitivity (target 95%)** | **Achieved sensitivity (target 90%)** |
| --- | --- | --- | --- | --- | --- | --- | --- | --- |
| ***Self-supervised (ECG only)*** | | | | | | | | |
| ST-MEM | 0.568 | 0.850 | 0.891 | 0.414 | 0.803 | 0.987 | 0.953 | 0.888 |
| DeepECG-SSL | 0.519 | 0.824 | 0.885 | 0.305 | 0.775 | 0.987 | 0.944 | 0.899 |
| ECG-FM | 0.526 | 0.799 | 0.853 | 0.206 | 0.740 | 0.993 | 0.940 | 0.885 |
| ECG-JEPA | 0.517 | 0.776 | 0.835 | 0.272 | 0.718 | 0.986 | 0.927 | 0.881 |
| ECG-CPC | 0.495 | 0.790 | 0.840 | 0.239 | 0.705 | 0.989 | 0.944 | 0.903 |
| CLEAR-HUG | 0.489 | 0.772 | 0.831 | 0.281 | 0.691 | 0.990 | 0.941 | 0.895 |
| LVCG | 0.426 | 0.727 | 0.780 | 0.275 | 0.648 | 0.988 | 0.946 | 0.898 |
| HuBERT-ECG | 0.461 | 0.714 | 0.787 | 0.200 | 0.635 | 0.991 | 0.953 | 0.897 |
| xECG | 0.434 | 0.729 | 0.787 | 0.236 | 0.647 | 0.982 | 0.935 | 0.894 |
| HeartLang | 0.397 | 0.666 | 0.733 | 0.193 | 0.629 | 0.989 | 0.935 | 0.876 |
| ***Cross-modal (ECG + text or imaging)*** | | | | | | | | |
| TolerantECG | 0.512 | 0.803 | 0.854 | 0.272 | 0.735 | 0.991 | 0.944 | 0.900 |
| MERL (ResNet18) | 0.507 | 0.780 | 0.840 | 0.269 | 0.725 | 0.987 | 0.938 | 0.889 |
| ECGFM-KED | 0.443 | 0.739 | 0.821 | 0.239 | 0.704 | 0.986 | 0.950 | 0.892 |
| EchoingECG | 0.439 | 0.725 | 0.790 | 0.137 | 0.632 | 0.990 | 0.952 | 0.889 |
| ECG-CoCa | 0.389 | 0.674 | 0.765 | 0.151 | 0.654 | 0.988 | 0.943 | 0.874 |
| SuPreME | 0.228 | 0.479 | 0.565 | 0.103 | 0.458 | 0.989 | 0.945 | 0.887 |
| ***Supervised (ECG only)*** | | | | | | | | |
| ECGFounder | 0.512 | 0.796 | 0.863 | 0.292 | 0.749 | 0.991 | 0.947 | 0.892 |
| ***Task-specific (no pretraining)*** | | | | | | | | |
| ECG-SMART-NET | 0.482 | 0.761 | 0.808 | 0.241 | 0.689 | 0.987 | 0.942 | 0.888 |
| Du-CNN | 0.446 | 0.734 | 0.788 | 0.170 | 0.654 | 0.991 | 0.946 | 0.894 |
| SwED ResNet | 0.447 | 0.710 | 0.767 | 0.248 | 0.633 | 0.989 | 0.946 | 0.903 |
| 1D-ResNet | 0.409 | 0.677 | 0.759 | 0.173 | 0.594 | 0.988 | 0.945 | 0.903 |

Thresholds from each fold's validation split; values are means over the five test folds. With about 230 OMI per validation split, the 99% sensitivity threshold rests on two or three cases, so the achieved test sensitivity is reported.

Abbreviations: ECG, electrocardiogram; OMI, occlusive myocardial infarction. Model names follow Supplementary Table S1.

**Table S5. Secondary metrics of the fine-tuned models for OMI detection**

| **Model** | **F1** | **MCC** | **Balanced accuracy** | **ECE** | **Log loss** | **Calibration slope** | **Calibration intercept** |
| --- | --- | --- | --- | --- | --- | --- | --- |
| ***Self-supervised (ECG only)*** | | | | | | | |
| ST-MEM | 0.480 | 0.451 | 0.770 | 0.016 | 0.152 | 0.94 | +0.11 |
| DeepECG-SSL | 0.458 | 0.426 | 0.746 | 0.042 | 0.196 | 0.61 | -0.31 |
| ECG-FM | 0.468 | 0.435 | 0.765 | 0.030 | 0.183 | 0.62 | -0.08 |
| ECG-JEPA | 0.444 | 0.411 | 0.753 | 0.031 | 0.179 | 0.75 | -0.06 |
| ECG-CPC | 0.451 | 0.418 | 0.755 | 0.025 | 0.195 | 0.59 | +0.66 |
| CLEAR-HUG | 0.436 | 0.400 | 0.726 | 0.021 | 0.174 | 0.94 | +0.35 |
| LVCG | 0.408 | 0.371 | 0.726 | 0.022 | 0.184 | 0.73 | -0.19 |
| HuBERT-ECG | 0.409 | 0.371 | 0.711 | 0.028 | 0.187 | 0.76 | -0.21 |
| xECG | 0.393 | 0.351 | 0.703 | 0.013 | 0.180 | 0.85 | +0.06 |
| HeartLang | 0.367 | 0.327 | 0.695 | 0.028 | 0.197 | 0.70 | +0.15 |
| ***Cross-modal (ECG + text or imaging)*** | | | | | | | |
| TolerantECG | 0.449 | 0.414 | 0.747 | 0.028 | 0.171 | 0.97 | +0.04 |
| MERL (ResNet18) | 0.445 | 0.410 | 0.734 | 0.015 | 0.169 | 0.84 | -0.16 |
| ECGFM-KED | 0.414 | 0.376 | 0.714 | 0.014 | 0.172 | 0.95 | +0.06 |
| EchoingECG | 0.413 | 0.377 | 0.733 | 0.067 | 0.226 | 0.82 | -1.13 |
| ECG-CoCa | 0.379 | 0.341 | 0.716 | 0.026 | 0.196 | 0.84 | +0.10 |
| SuPreME | 0.249 | 0.194 | 0.627 | 0.029 | 0.224 | 0.71 | +0.07 |
| ***Supervised (ECG only)*** | | | | | | | |
| ECGFounder | 0.454 | 0.424 | 0.763 | 0.018 | 0.164 | 0.89 | +0.04 |
| ***Task-specific (no pretraining)*** | | | | | | | |
| ECG-SMART-NET | 0.432 | 0.395 | 0.734 | 0.042 | 0.194 | 0.85 | -0.39 |
| Du-CNN | 0.418 | 0.379 | 0.724 | 0.018 | 0.183 | 0.75 | +0.05 |
| SwED ResNet | 0.406 | 0.367 | 0.716 | 0.248 | 0.415 | 2.06 | -2.18 |
| 1D-ResNet | 0.384 | 0.343 | 0.700 | 0.060 | 0.233 | 0.78 | -0.43 |

Mean over the five test folds. F1, MCC and balanced accuracy at the F1-optimal threshold of each fold's validation split. ECE: 10 equal-frequency bins. Calibration slope and intercept from logistic recalibration (ideal 1 and 0).

Abbreviations: ECG, electrocardiogram; ECE, expected calibration error; F1, harmonic mean of precision and sensitivity; MCC, Matthews correlation coefficient; OMI, occlusive myocardial infarction. Model names follow Supplementary Table S1.
