## Supplementary Material 4 for "Benchmarking electrocardiogram foundation and task-specific models for occlusive myocardial infarction detection and culprit vessel localisation"

FA01  STEMI (non-OMI)  |  ST-MEM probability 0.91 (threshold 0.01, fold 1)  |  flags: Previous PCI, PCI at this admission

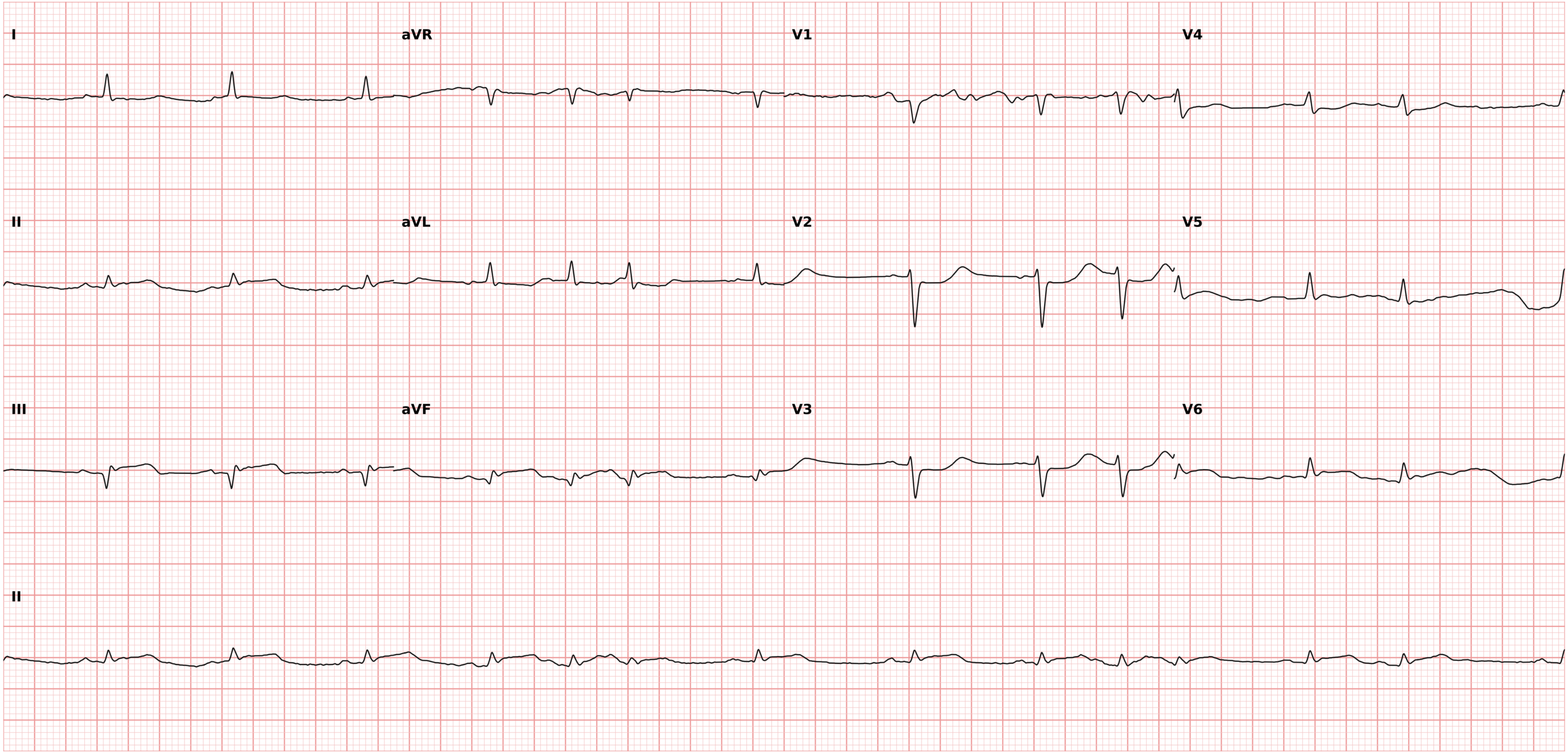


Supplementary Material 4. Representative non-OMI ECGs flagged as OMI by ST-MEM. FA denotes false alarm. Clinical labels are from the released dataset.
ECG, electrocardiogram; OMI, occlusive myocardial infarction; STEMI, ST-elevation myocardial infarction; NSTEMI, non-ST-elevation myocardial infarction; CTO, chronic total occlusion; PCI, percutaneous coronary intervention; VF, ventricular fibrillation; VT, ventricular tachycardia.
aVR, aVL and aVF denote augmented voltage right-arm, left-arm and foot leads. I–III are standard limb leads and V1–V6 are precordial leads.

FA02  STEMI (non-OMI)  |  ST-MEM probability 0.90 (threshold 0.01, fold 1)  |  flags: VF/VT flag

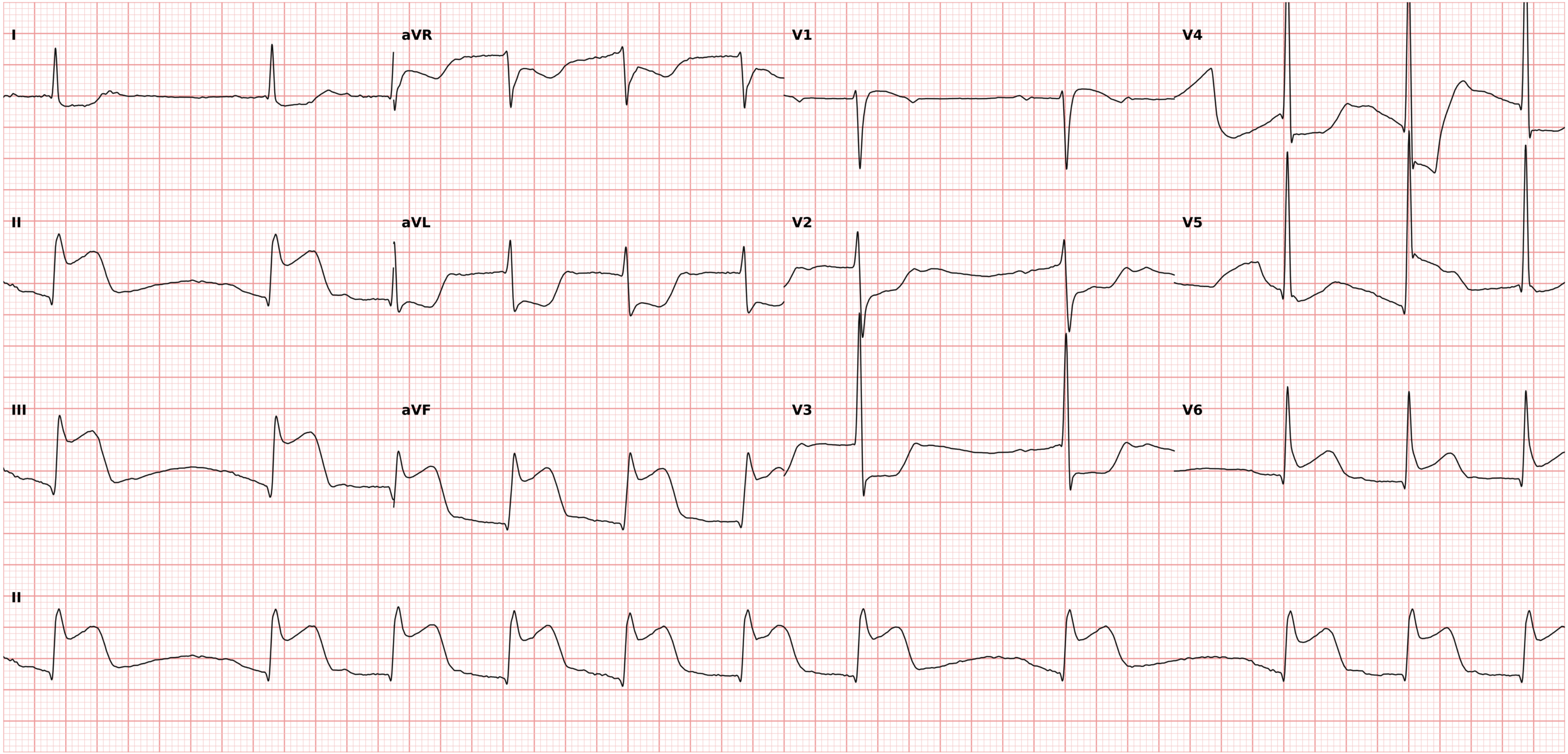


Supplementary Material 4. Representative non-OMI ECGs flagged as OMI by ST-MEM. FA denotes false alarm. Clinical labels are from the released dataset.
ECG, electrocardiogram; OMI, occlusive myocardial infarction; STEMI, ST-elevation myocardial infarction; NSTEMI, non-ST-elevation myocardial infarction;
CTO, chronic total occlusion; PCI, percutaneous coronary intervention; VF, ventricular fibrillation; VT, ventricular tachycardia.
aVR, aVL and aVF denote augmented voltage right-arm, left-arm and foot leads. I–III are standard limb leads and V1–V6 are precordial leads.

FA03  STEMI (non-OMI)  |  ST-MEM probability 0.88 (threshold 0.01, fold 1)  |  flags: none

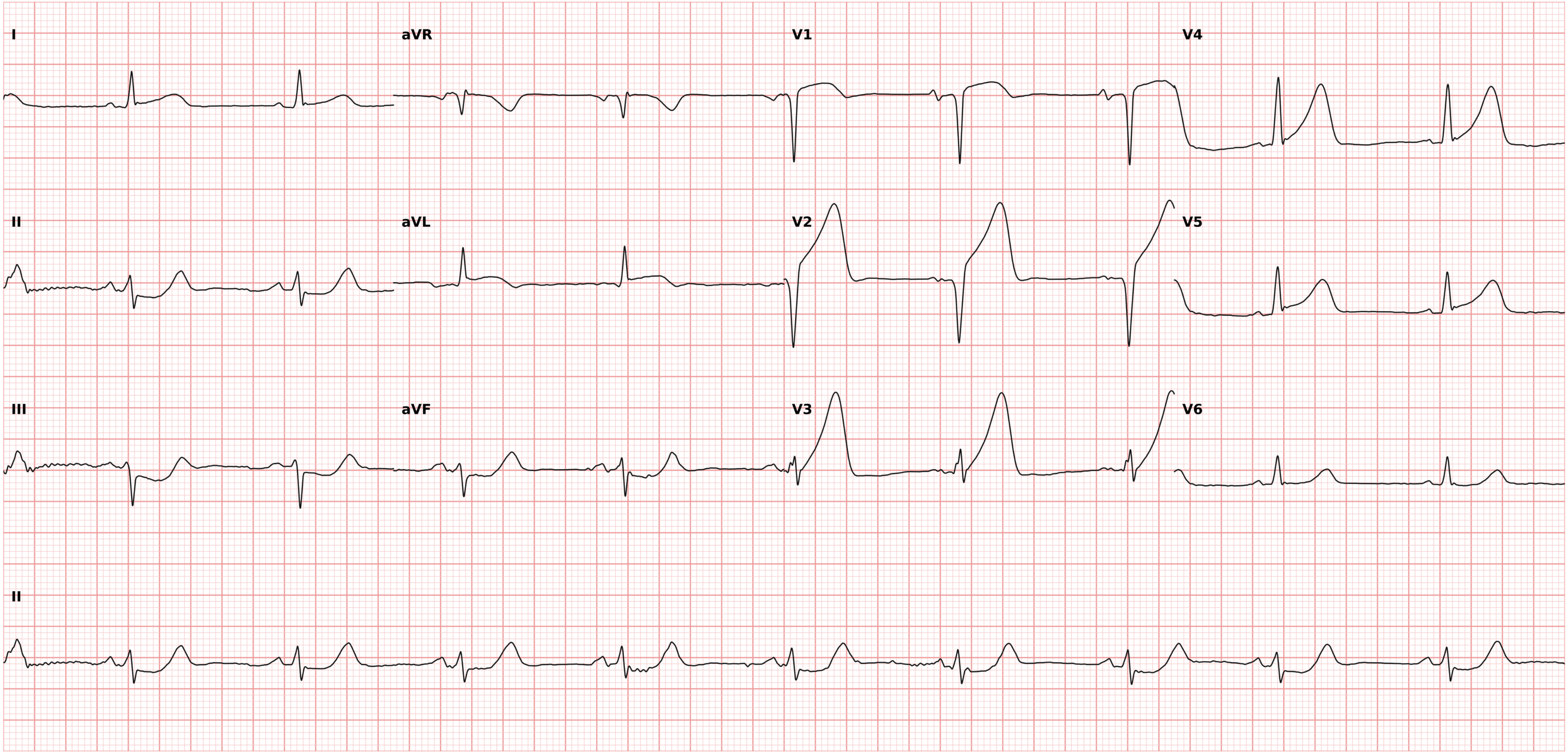


Supplementary Material 4. Representative non-OMI ECGs flagged as OMI by ST-MEM. FA denotes false alarm. Clinical labels are from the released dataset.
ECG, electrocardiogram; OMI, occlusive myocardial infarction; STEMI, ST-elevation myocardial infarction; NSTEMI, non-ST-elevation myocardial infarction; CTO, chronic total occlusion; PCI, percutaneous coronary intervention; VF, ventricular fibrillation; VT, ventricular tachycardia.
aVR, aVL and aVF denote augmented voltage right-arm, left-arm and foot leads. I–III are standard limb leads and V1–V6 are precordial leads.

FA04  STEMI (non-OMI)  |  ST-MEM probability 0.87 (threshold 0.01, fold 2)  |  flags: PCI at this admission

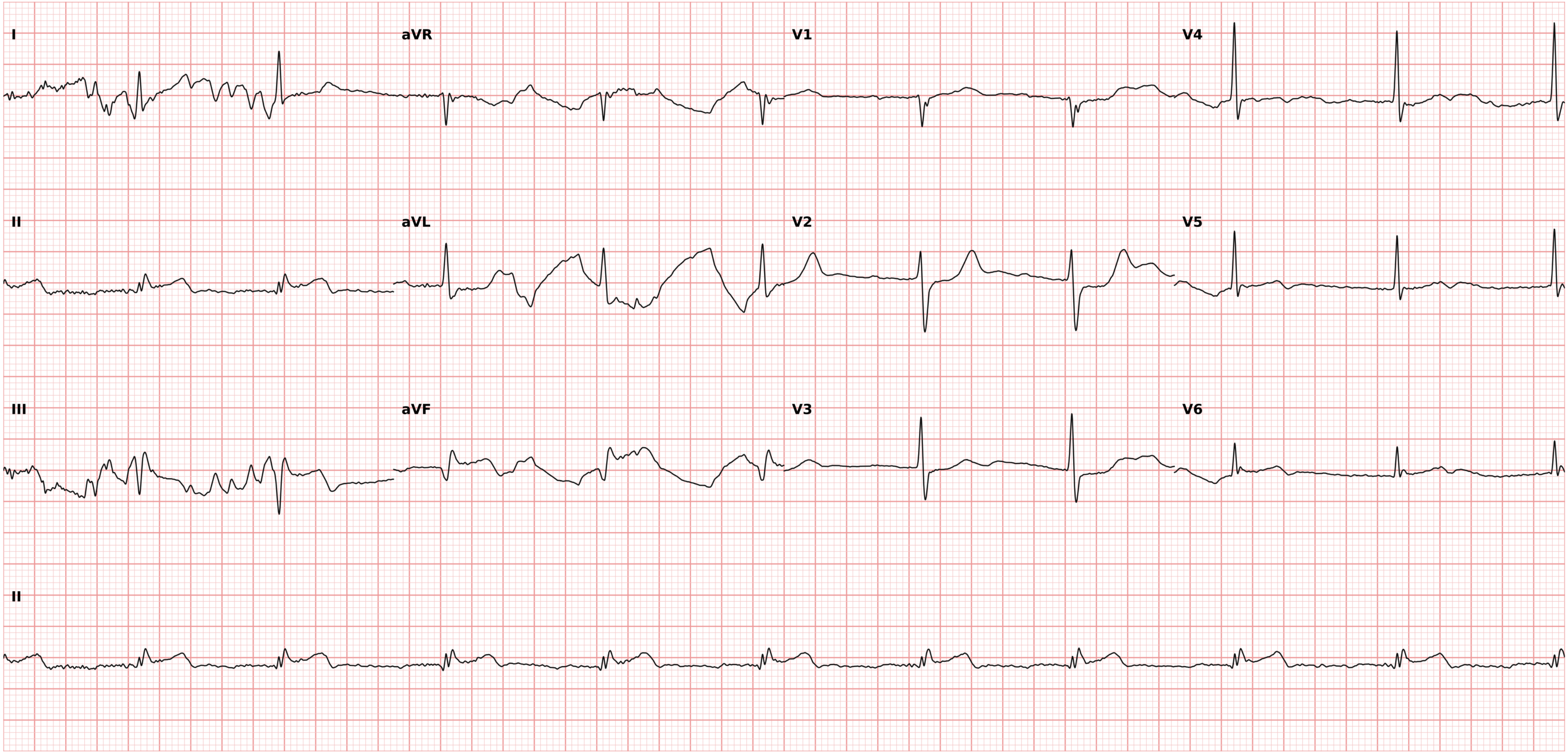


Supplementary Material 4. Representative non-OMI ECGs flagged as OMI by ST-MEM. FA denotes false alarm. Clinical labels are from the released dataset.
ECG, electrocardiogram; OMI, occlusive myocardial infarction; STEMI, ST-elevation myocardial infarction; NSTEMI, non-ST-elevation myocardial infarction;
CTO, chronic total occlusion; PCI, percutaneous coronary intervention; VF, ventricular fibrillation; VT, ventricular tachycardia.
aVR, aVL and aVF denote augmented voltage right-arm, left-arm and foot leads. I–III are standard limb leads and V1–V6 are precordial leads.

FA05 STEMI (non-OMI) | ST-MEM probability 0.87 (threshold 0.01, fold 1) | flags: PCI at this admission

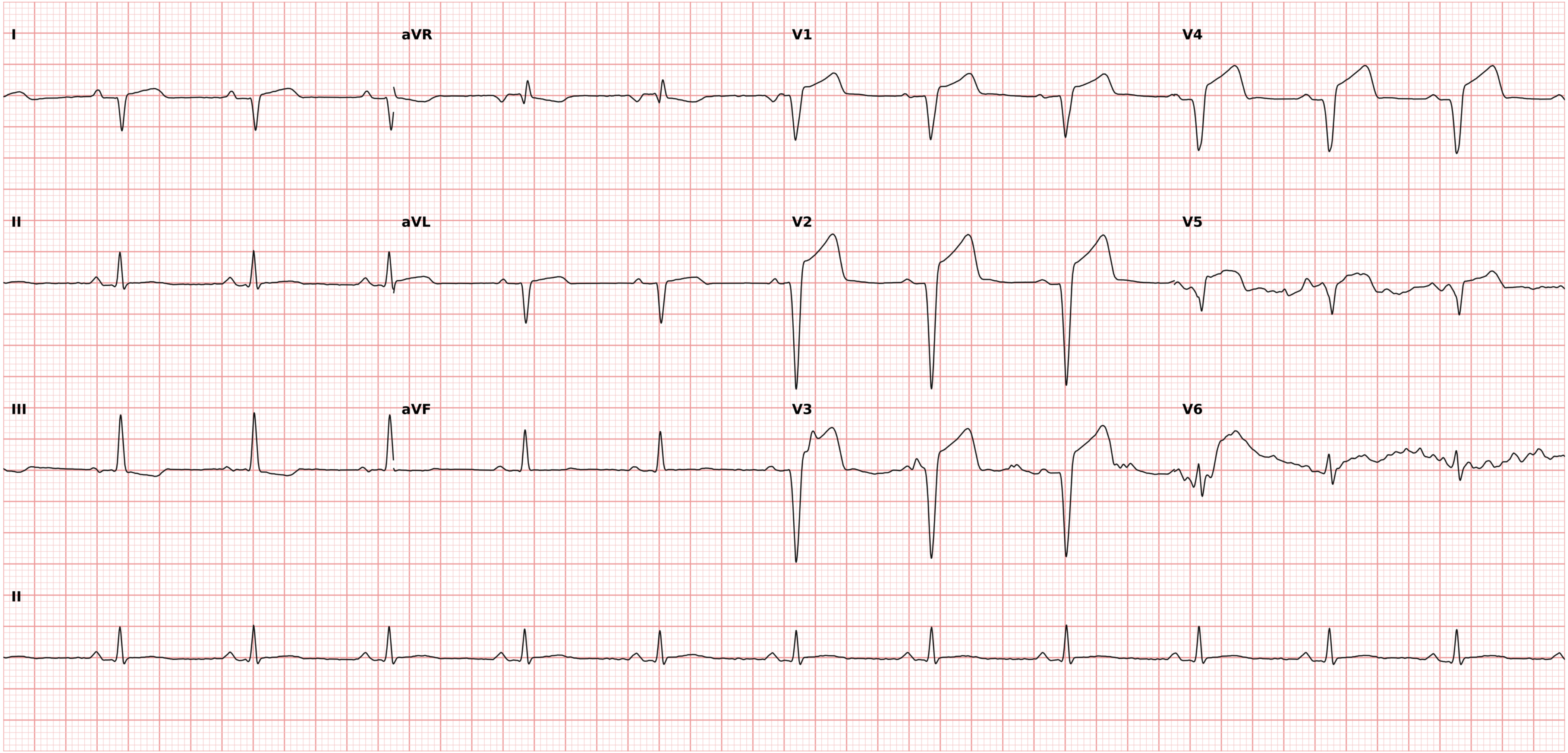


Supplementary Material 4. Representative non-OMI ECGs flagged as OMI by ST-MEM. FA denotes false alarm. Clinical labels are from the released dataset.
ECG, electrocardiogram; OMI, occlusive myocardial infarction; STEMI, ST-elevation myocardial infarction; NSTEMI, non-ST-elevation myocardial infarction; CTO, chronic total occlusion; PCI, percutaneous coronary intervention; VF, ventricular fibrillation; VT, ventricular tachycardia.
aVR, aVL and aVF denote augmented voltage right-arm, left-arm and foot leads. I–III are standard limb leads and V1–V6 are precordial leads.

FA06 NSTEMI (non-OMI) | ST-MEM probability 0.82 (threshold 0.01, fold 1) | flags: PCI at this admission

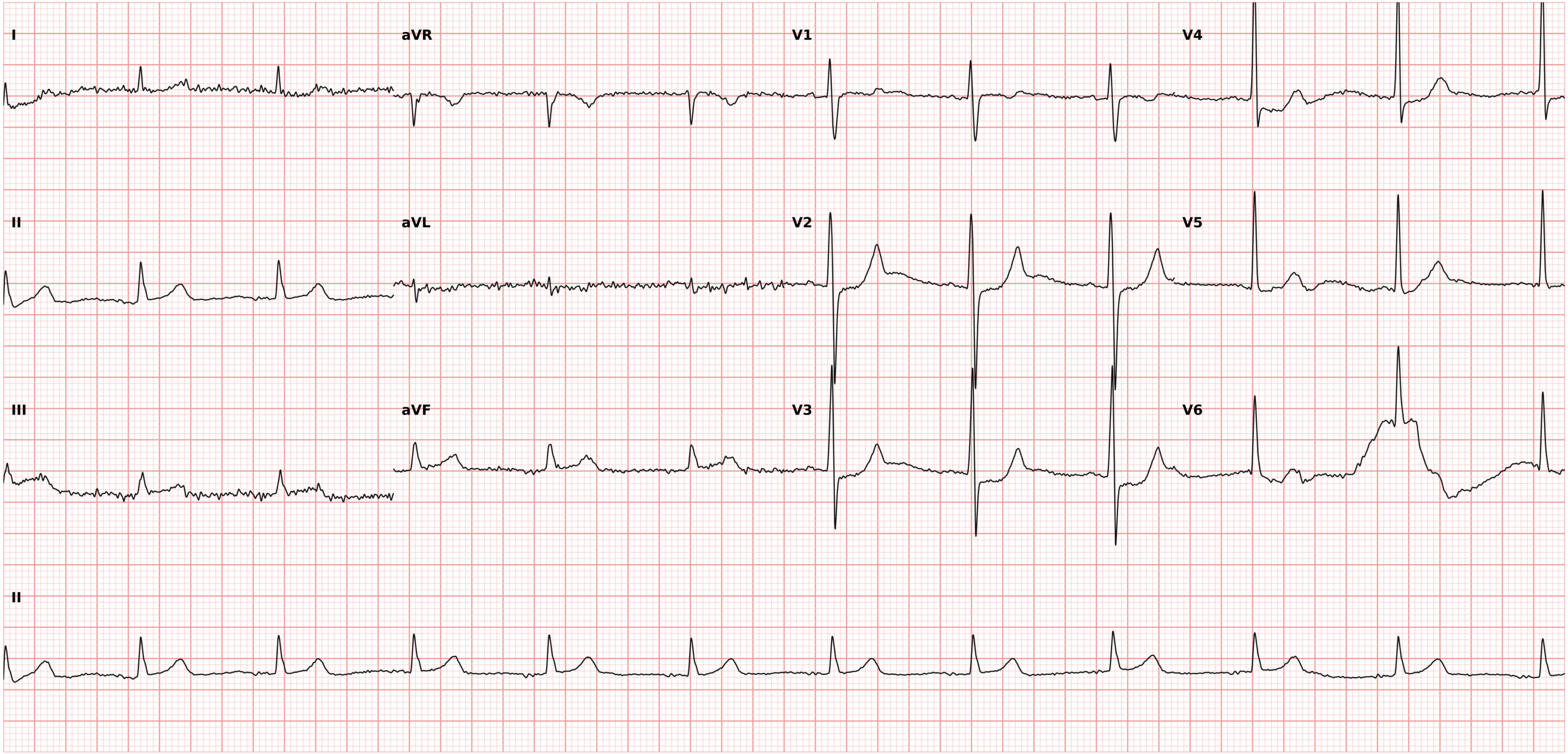


Supplementary Material 4. Representative non-OMI ECGs flagged as OMI by ST-MEM. FA denotes false alarm. Clinical labels are from the released dataset.
ECG, electrocardiogram; OMI, occlusive myocardial infarction; STEMI, ST-elevation myocardial infarction; NSTEMI, non-ST-elevation myocardial infarction; CTO, chronic total occlusion; PCI, percutaneous coronary intervention; VF, ventricular fibrillation; VT, ventricular tachycardia.
aVR, aVL and aVF denote augmented voltage right-arm, left-arm and foot leads. I–III are standard limb leads and V1–V6 are precordial leads.

FA07  NSTEMI (non-OMI)  |  ST-MEM probability 0.81 (threshold 0.02, fold 0)  |  flags: none

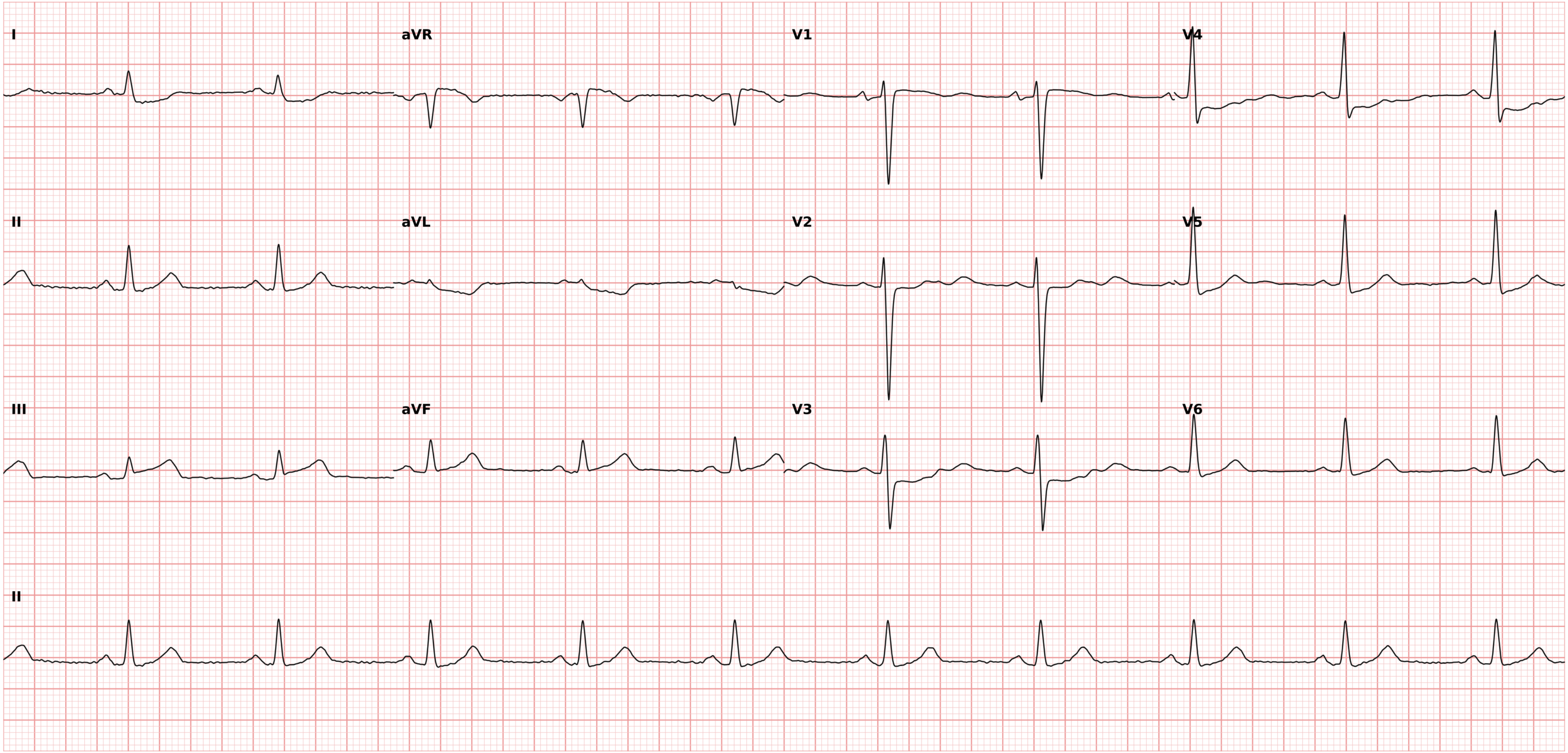


Supplementary Material 4. Representative non-OMI ECGs flagged as OMI by ST-MEM. FA denotes false alarm. Clinical labels are from the released dataset.
ECG, electrocardiogram; OMI, occlusive myocardial infarction; STEMI, ST-elevation myocardial infarction; NSTEMI, non-ST-elevation myocardial infarction; CTO, chronic total occlusion; PCI, percutaneous coronary intervention; VF, ventricular fibrillation; VT, ventricular tachycardia.
aVR, aVL and aVF denote augmented voltage right-arm, left-arm and foot leads. I–III are standard limb leads and V1–V6 are precordial leads.

FA08  NSTEMI (non-OMI)  |  ST-MEM probability 0.77 (threshold 0.01, fold 1)  |  flags: none

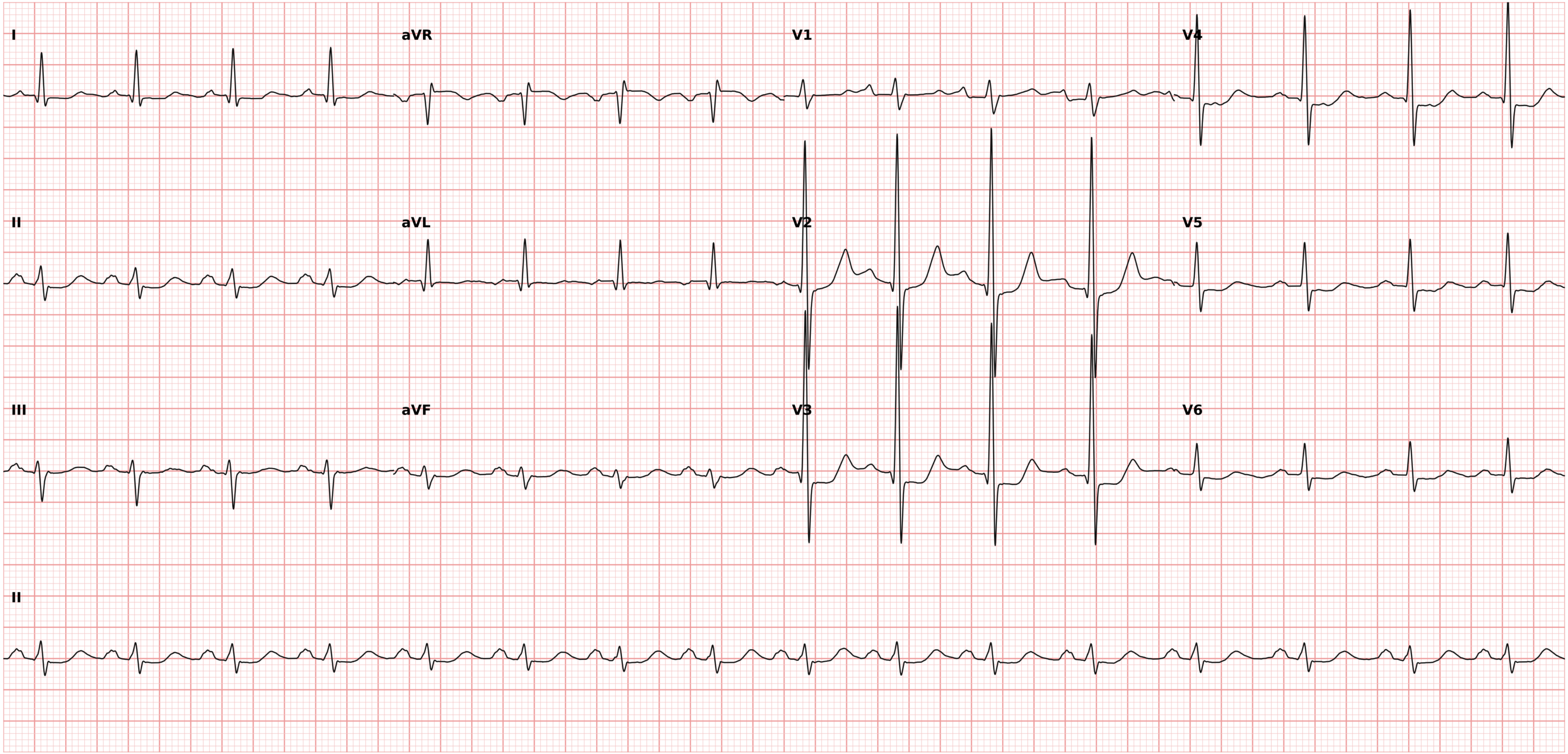


Supplementary Material 4. Representative non-OMI ECGs flagged as OMI by ST-MEM. FA denotes false alarm. Clinical labels are from the released dataset.
ECG, electrocardiogram; OMI, occlusive myocardial infarction; STEMI, ST-elevation myocardial infarction; NSTEMI, non-ST-elevation myocardial infarction; CTO, chronic total occlusion; PCI, percutaneous coronary intervention; VF, ventricular fibrillation; VT, ventricular tachycardia.
aVR, aVL and aVF denote augmented voltage right-arm, left-arm and foot leads. I–III are standard limb leads and V1–V6 are precordial leads.

FA09  NSTEMI (non-OMI)  |  ST-MEM probability 0.76 (threshold 0.01, fold 2)  |  flags: PCI at this admission

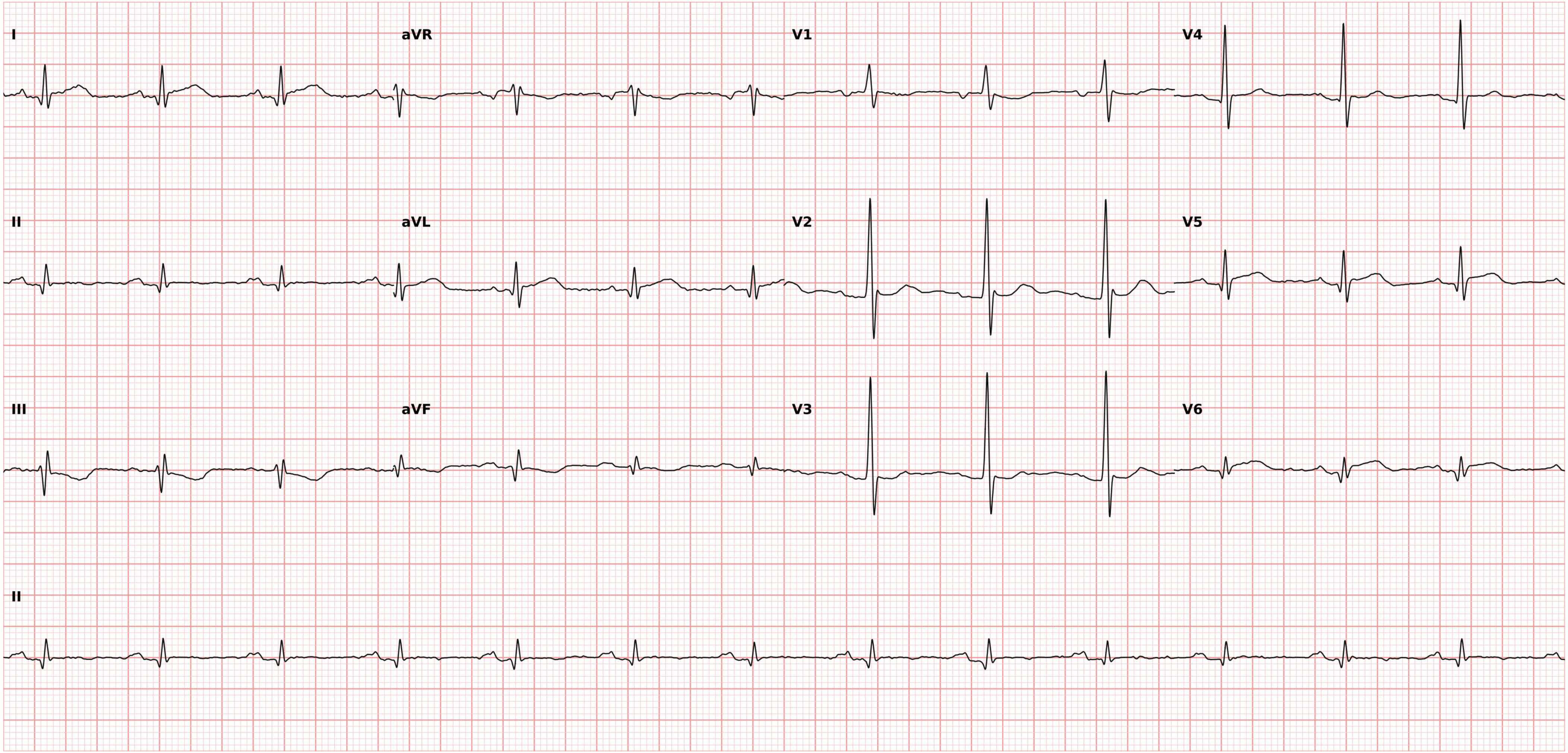


Supplementary Material 4. Representative non-OMI ECGs flagged as OMI by ST-MEM. FA denotes false alarm. Clinical labels are from the released dataset.
ECG, electrocardiogram; OMI, occlusive myocardial infarction; STEMI, ST-elevation myocardial infarction; NSTEMI, non-ST-elevation myocardial infarction; CTO, chronic total occlusion; PCI, percutaneous coronary intervention; VF, ventricular fibrillation; VT, ventricular tachycardia.
aVR, aVL and aVF denote augmented voltage right-arm, left-arm and foot leads. I–III are standard limb leads and V1–V6 are precordial leads.

FA10  NSTEMI (non-OMI)  |  ST-MEM probability 0.75 (threshold 0.02, fold 4)  |  flags: none

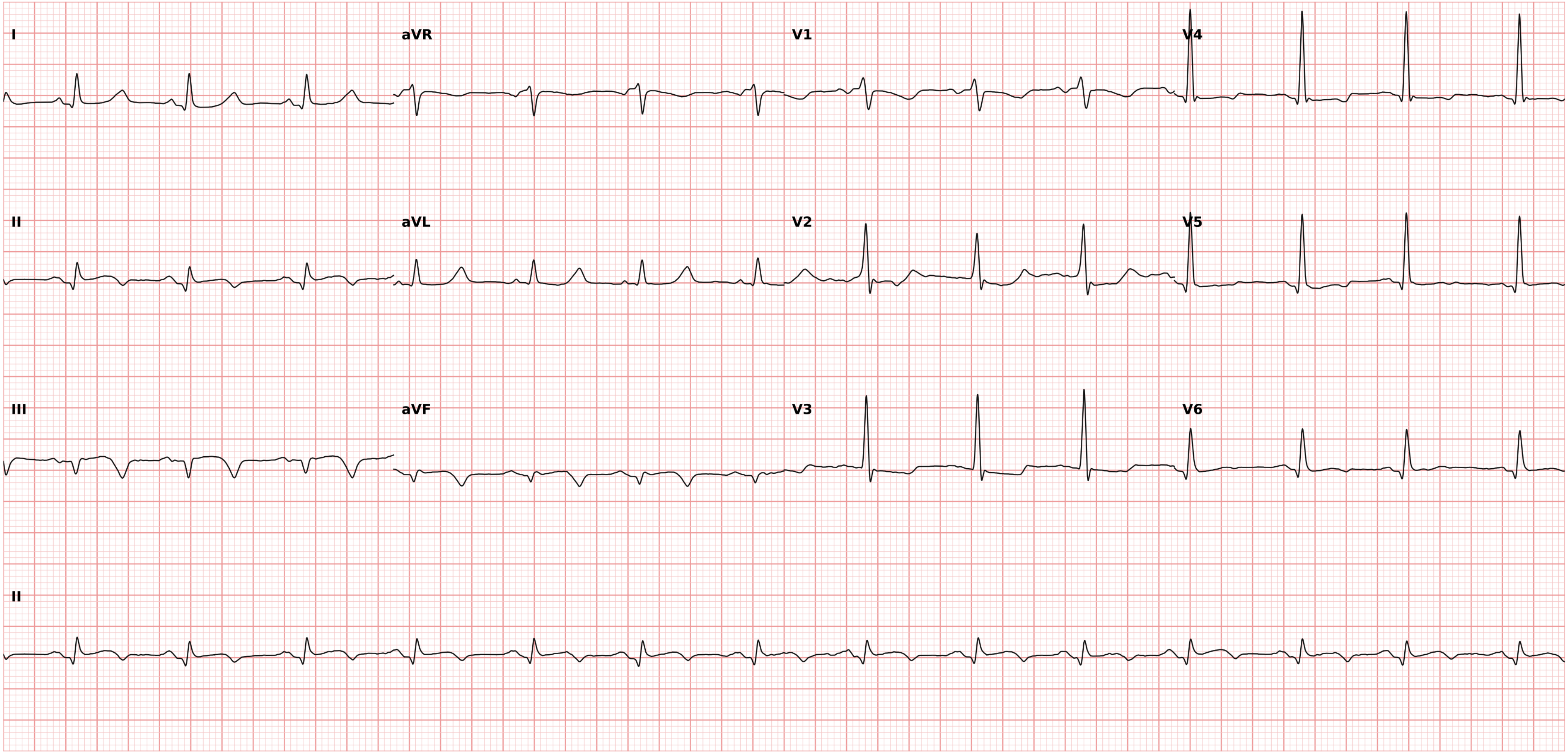


Supplementary Material 4. Representative non-OMI ECGs flagged as OMI by ST-MEM. FA denotes false alarm. Clinical labels are from the released dataset.
ECG, electrocardiogram; OMI, occlusive myocardial infarction; STEMI, ST-elevation myocardial infarction; NSTEMI, non-ST-elevation myocardial infarction; CTO, chronic total occlusion; PCI, percutaneous coronary intervention; VF, ventricular fibrillation; VT, ventricular tachycardia.
aVR, aVL and aVF denote augmented voltage right-arm, left-arm and foot leads. I–III are standard limb leads and V1–V6 are precordial leads.

FA11  Unstable angina  |  ST-MEM probability 0.85 (threshold 0.01, fold 1)  |  flags: CTO, PCI at this admission

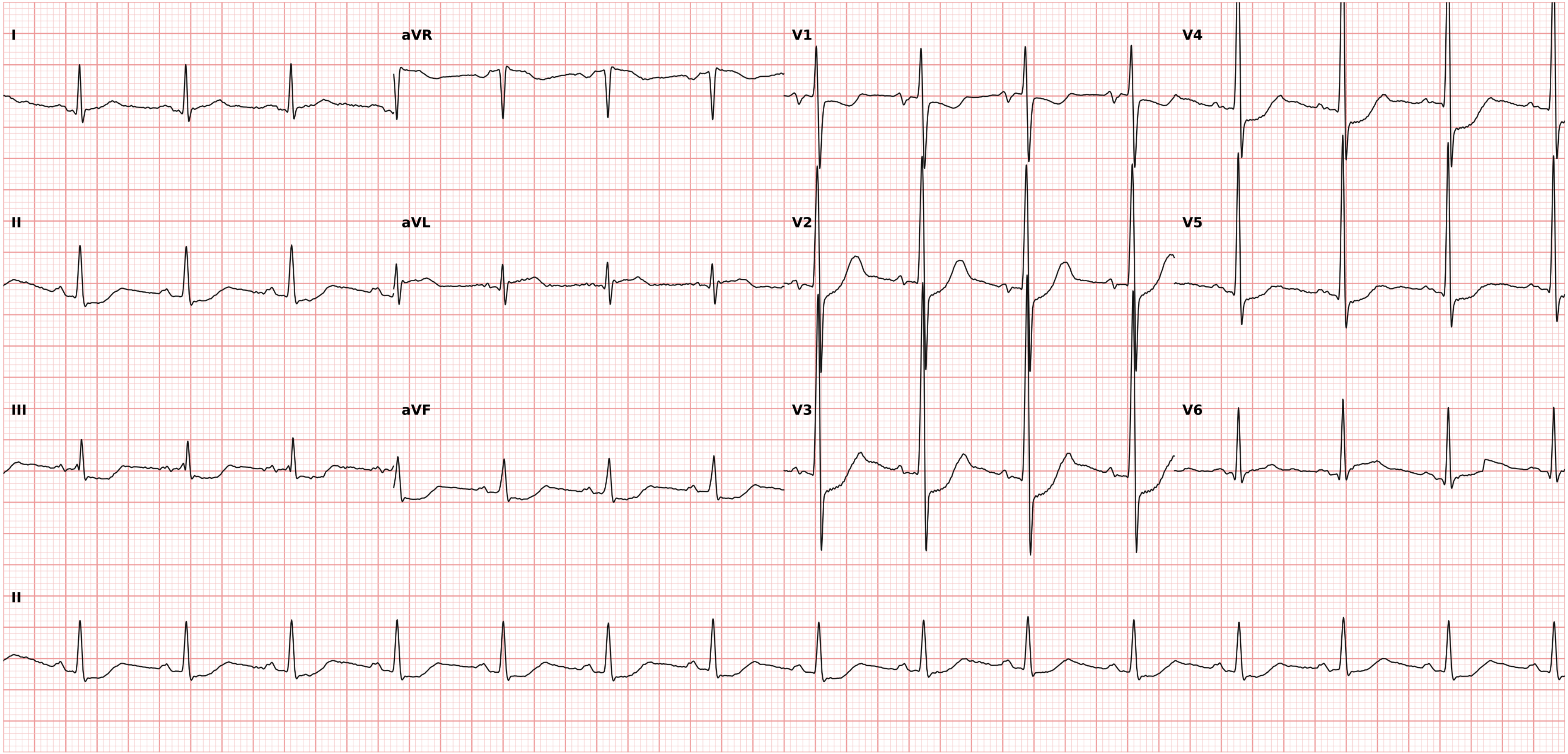


Supplementary Material 4. Representative non-OMI ECGs flagged as OMI by ST-MEM. FA denotes false alarm. Clinical labels are from the released dataset.
ECG, electrocardiogram; OMI, occlusive myocardial infarction; STEMI, ST-elevation myocardial infarction; NSTEMI, non-ST-elevation myocardial infarction;
CTO, chronic total occlusion; PCI, percutaneous coronary intervention; VF, ventricular fibrillation; VT, ventricular tachycardia.
aVR, aVL and aVF denote augmented voltage right-arm, left-arm and foot leads. I–III are standard limb leads and V1–V6 are precordial leads.

FA12  Unstable angina  |  ST-MEM probability 0.76 (threshold 0.02, fold 4)  |  flags: Previous PCI, PCI at this admission

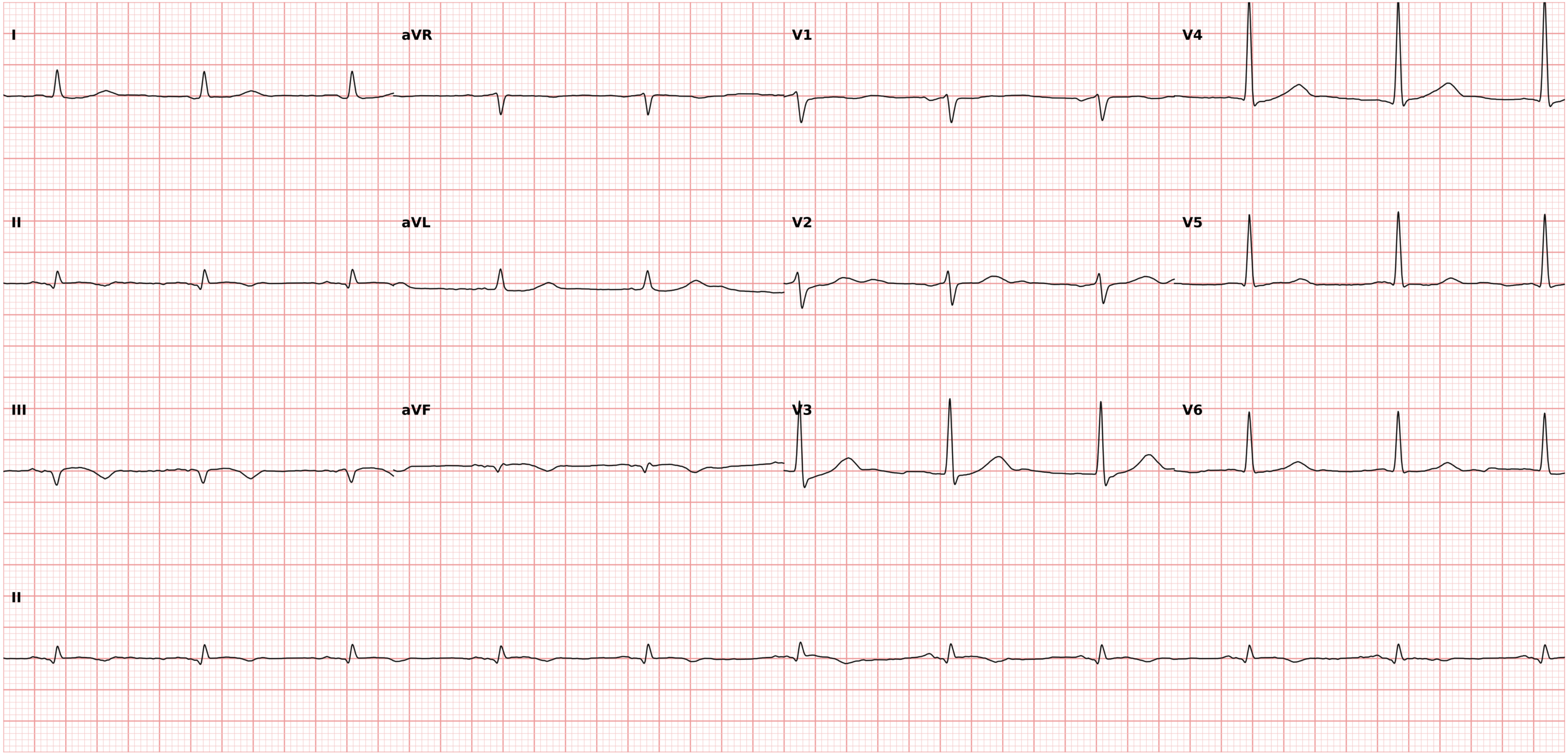


Supplementary Material 4. Representative non-OMI ECGs flagged as OMI by ST-MEM. FA denotes false alarm. Clinical labels are from the released dataset.
ECG, electrocardiogram; OMI, occlusive myocardial infarction; STEMI, ST-elevation myocardial infarction; NSTEMI, non-ST-elevation myocardial infarction; CTO, chronic total occlusion; PCI, percutaneous coronary intervention; VF, ventricular fibrillation; VT, ventricular tachycardia.
aVR, aVL and aVF denote augmented voltage right-arm, left-arm and foot leads. I–III are standard limb leads and V1–V6 are precordial leads.

FA13  Unstable angina  |  ST-MEM probability 0.68 (threshold 0.01, fold 1)  |  flags: CTO, Previous PCI, PCI at this admission

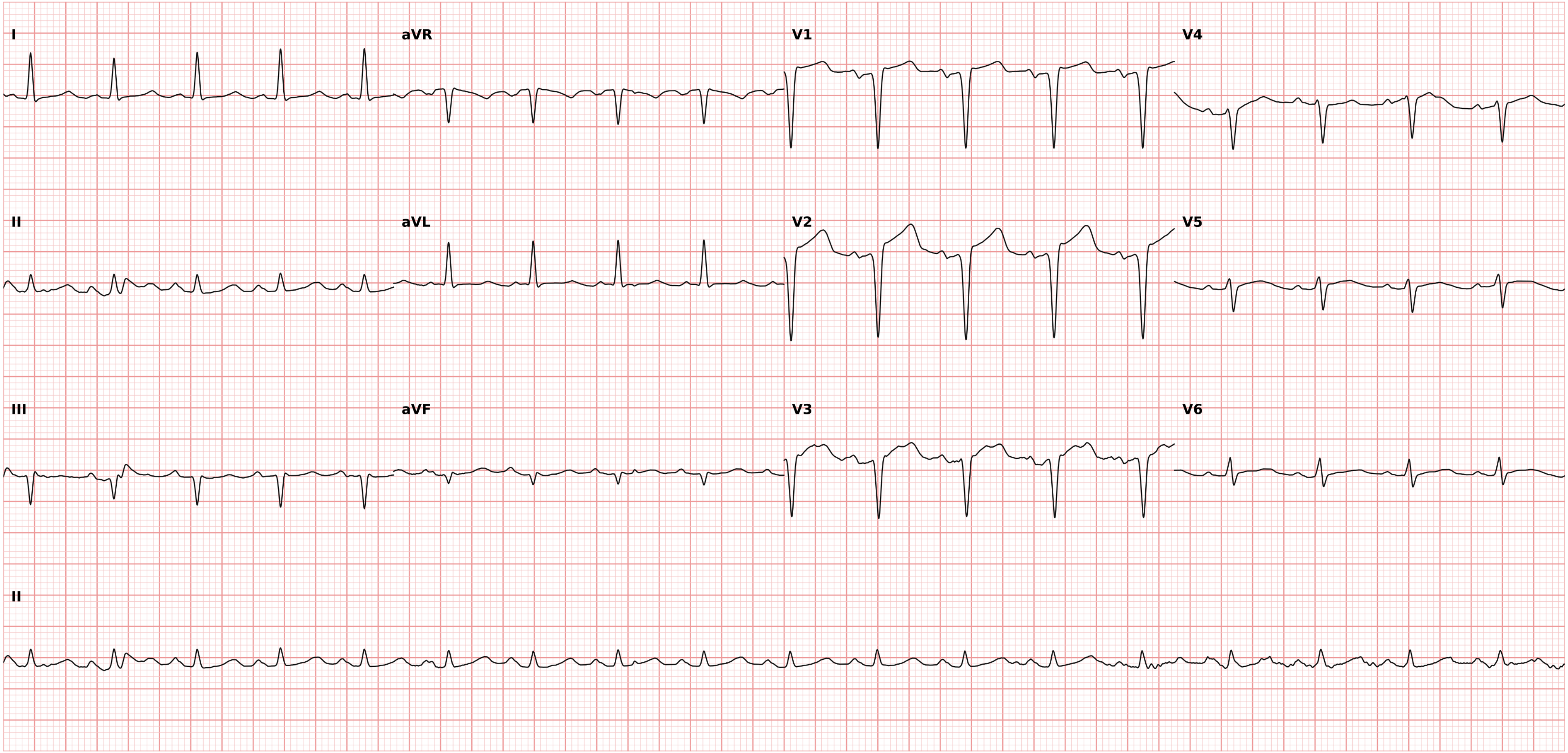


Supplementary Material 4. Representative non-OMI ECGs flagged as OMI by ST-MEM. FA denotes false alarm. Clinical labels are from the released dataset.
ECG, electrocardiogram; OMI, occlusive myocardial infarction; STEMI, ST-elevation myocardial infarction; NSTEMI, non-ST-elevation myocardial infarction; CTO, chronic total occlusion; PCI, percutaneous coronary intervention; VF, ventricular fibrillation; VT, ventricular tachycardia.
aVR, aVL and aVF denote augmented voltage right-arm, left-arm and foot leads. I–III are standard limb leads and V1–V6 are precordial leads.

FA14  Unstable angina  |  ST-MEM probability 0.63 (threshold 0.02, fold 4)  |  flags: none

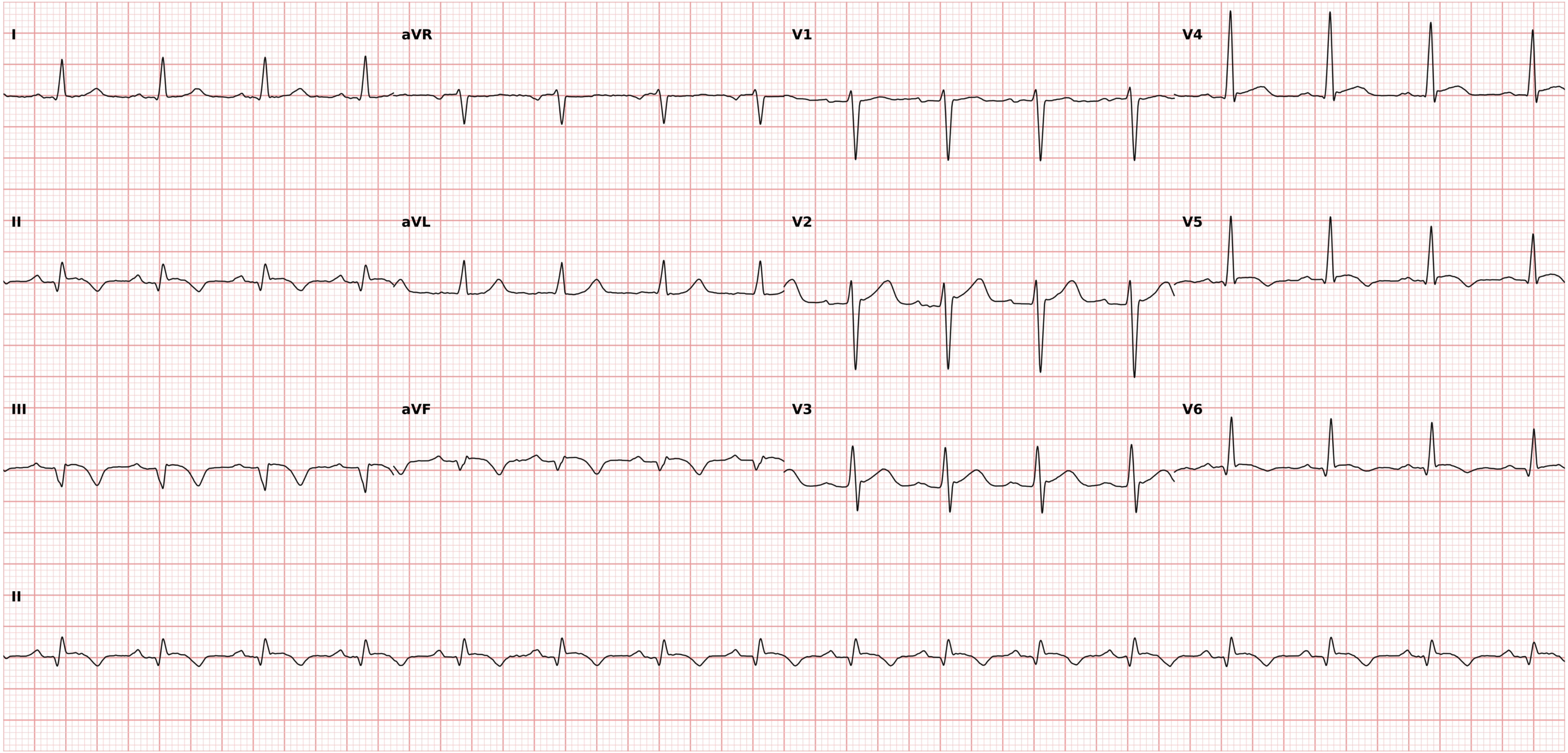


Supplementary Material 4. Representative non-OMI ECGs flagged as OMI by ST-MEM. FA denotes false alarm. Clinical labels are from the released dataset.
ECG, electrocardiogram; OMI, occlusive myocardial infarction; STEMI, ST-elevation myocardial infarction; NSTEMI, non-ST-elevation myocardial infarction;
CTO, chronic total occlusion; PCI, percutaneous coronary intervention; VF, ventricular fibrillation; VT, ventricular tachycardia.
aVR, aVL and aVF denote augmented voltage right-arm, left-arm and foot leads. I–III are standard limb leads and V1–V6 are precordial leads.

FA15  Unstable angina  |  ST-MEM probability 0.62 (threshold 0.01, fold 1)  |  flags: CTO, PCI at this admission

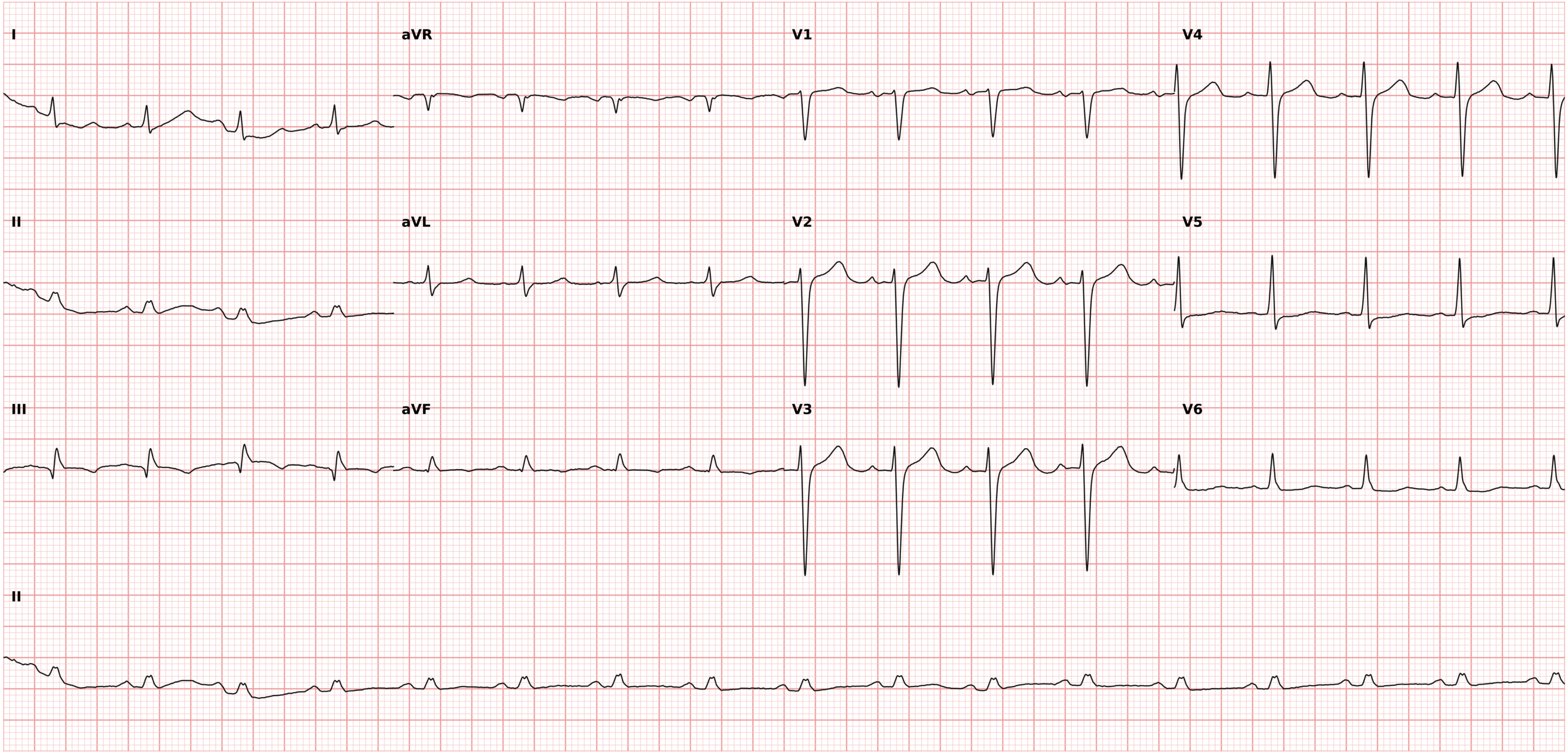


Supplementary Material 4. Representative non-OMI ECGs flagged as OMI by ST-MEM. FA denotes false alarm. Clinical labels are from the released dataset.
ECG, electrocardiogram; OMI, occlusive myocardial infarction; STEMI, ST-elevation myocardial infarction; NSTEMI, non-ST-elevation myocardial infarction;
CTO, chronic total occlusion; PCI, percutaneous coronary intervention; VF, ventricular fibrillation; VT, ventricular tachycardia.
aVR, aVL and aVF denote augmented voltage right-arm, left-arm and foot leads. I–III are standard limb leads and V1–V6 are precordial leads.

FA16 None of these | ST-MEM probability 0.84 (threshold 0.02, fold 0) | flags: none

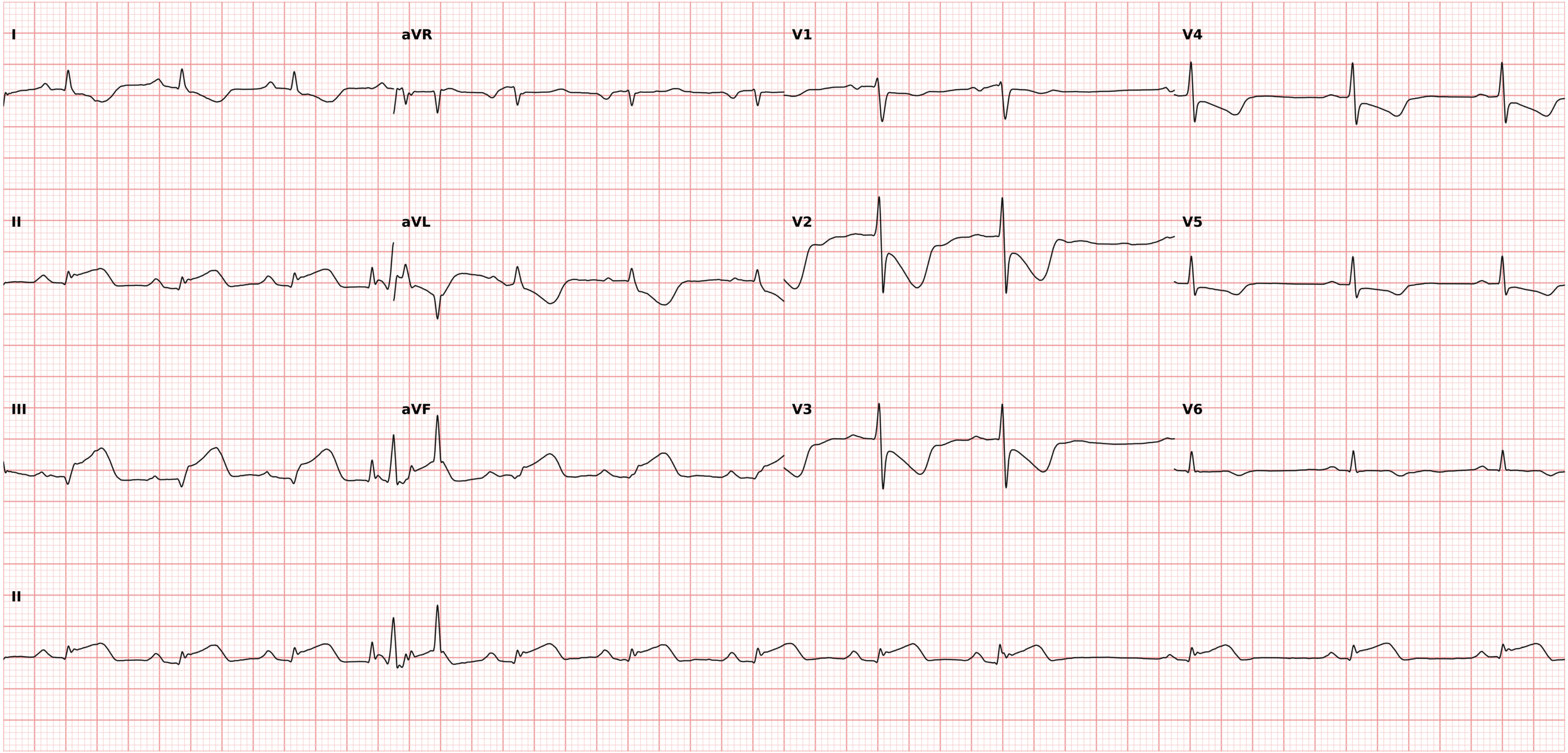


Supplementary Material 4. Representative non-OMI ECGs flagged as OMI by ST-MEM. FA denotes false alarm. Clinical labels are from the released dataset.
ECG, electrocardiogram; OMI, occlusive myocardial infarction; STEMI, ST-elevation myocardial infarction; NSTEMI, non-ST-elevation myocardial infarction;
CTO, chronic total occlusion; PCI, percutaneous coronary intervention; VF, ventricular fibrillation; VT, ventricular tachycardia.
aVR, aVL and aVF denote augmented voltage right-arm, left-arm and foot leads. I–III are standard limb leads and V1–V6 are precordial leads.

FA17  None of these  |  ST-MEM probability 0.72 (threshold 0.01, fold 1)  |  flags: CTO, PCI at this admission

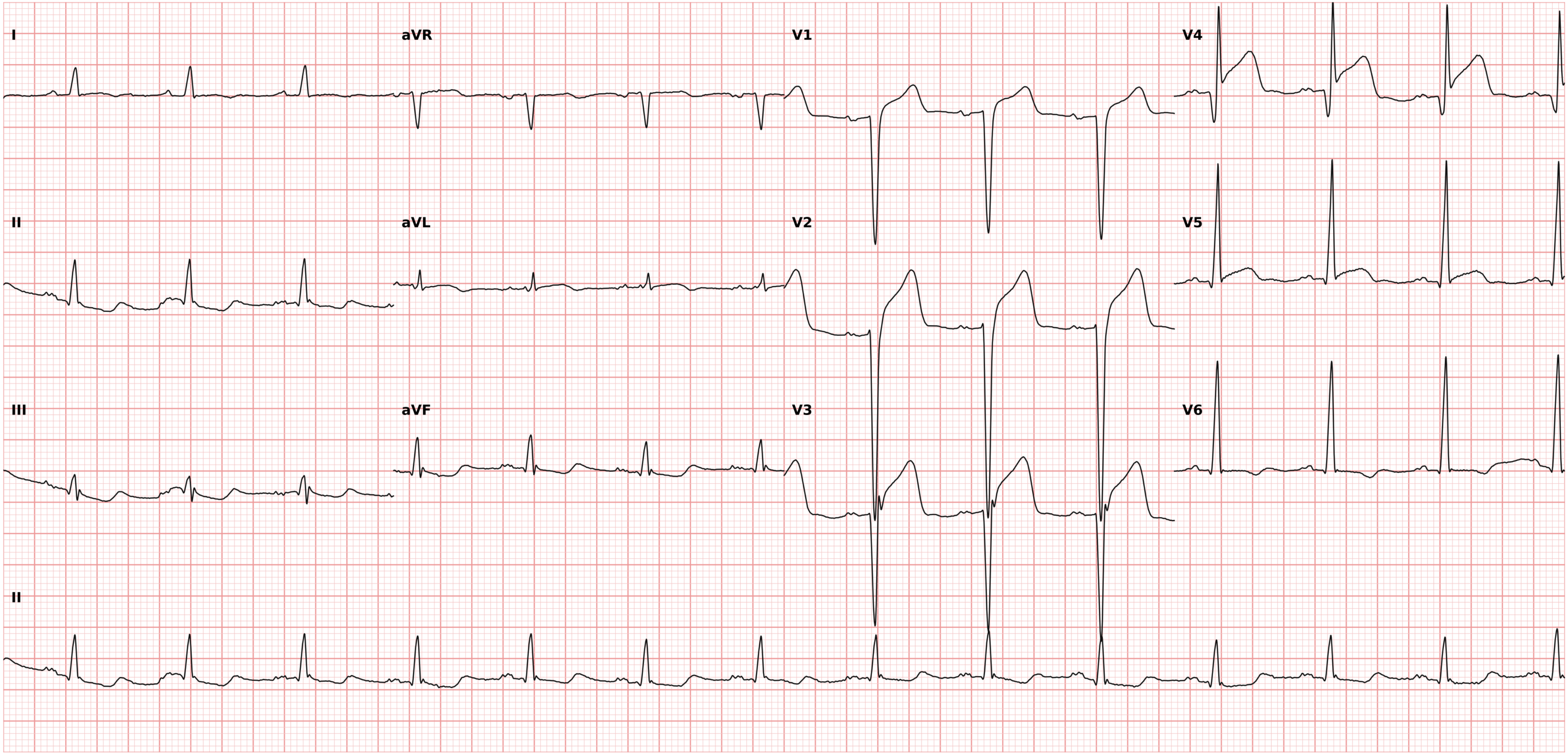


Supplementary Material 4. Representative non-OMI ECGs flagged as OMI by ST-MEM. FA denotes false alarm. Clinical labels are from the released dataset.
ECG, electrocardiogram; OMI, occlusive myocardial infarction; STEMI, ST-elevation myocardial infarction; NSTEMI, non-ST-elevation myocardial infarction;
CTO, chronic total occlusion; PCI, percutaneous coronary intervention; VF, ventricular fibrillation; VT, ventricular tachycardia.
aVR, aVL and aVF denote augmented voltage right-arm, left-arm and foot leads. I–III are standard limb leads and V1–V6 are precordial leads.

FA18  None of these  |  ST-MEM probability 0.66 (threshold 0.02, fold 4)  |  flags: none

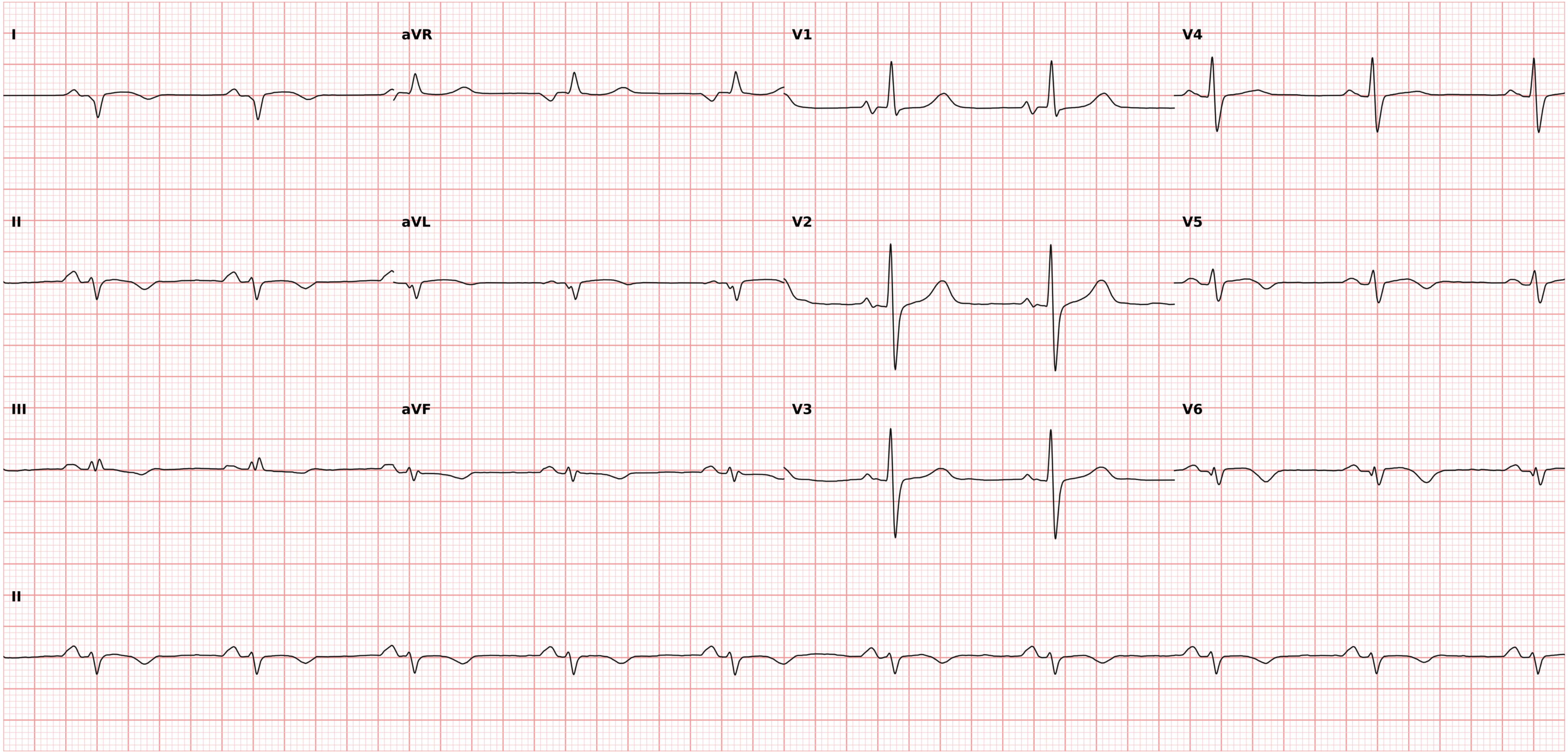


Supplementary Material 4. Representative non-OMI ECGs flagged as OMI by ST-MEM. FA denotes false alarm. Clinical labels are from the released dataset.
ECG, electrocardiogram; OMI, occlusive myocardial infarction; STEMI, ST-elevation myocardial infarction; NSTEMI, non-ST-elevation myocardial infarction; CTO, chronic total occlusion; PCI, percutaneous coronary intervention; VF, ventricular fibrillation; VT, ventricular tachycardia.
aVR, aVL and aVF denote augmented voltage right-arm, left-arm and foot leads. I–III are standard limb leads and V1–V6 are precordial leads.

FA19 None of these | ST-MEM probability 0.65 (threshold 0.02, fold 4) | flags: VF/VT flag

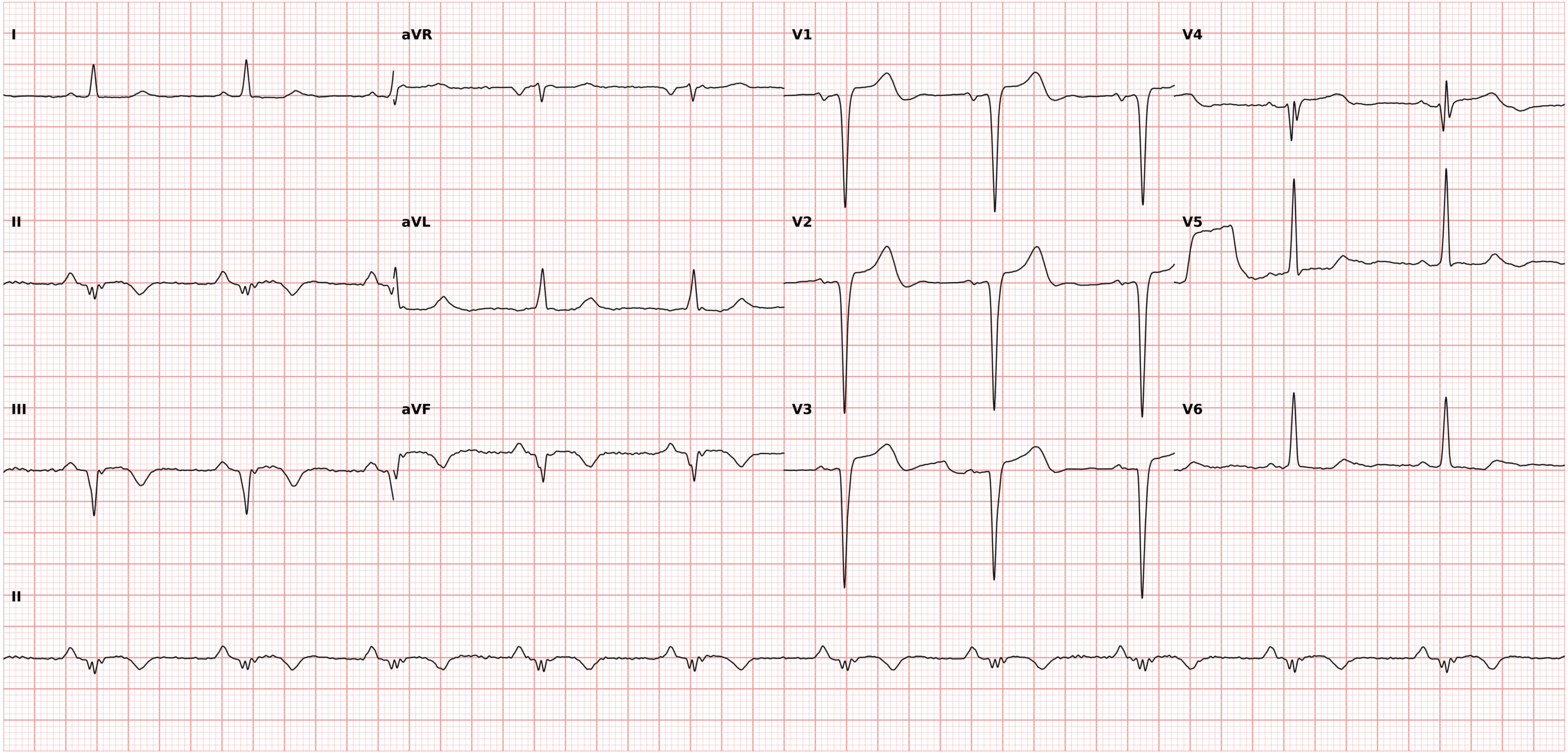


Supplementary Material 4. Representative non-OMI ECGs flagged as OMI by ST-MEM. FA denotes false alarm. Clinical labels are from the released dataset.
ECG, electrocardiogram; OMI, occlusive myocardial infarction; STEMI, ST-elevation myocardial infarction; NSTEMI, non-ST-elevation myocardial infarction; CTO, chronic total occlusion; PCI, percutaneous coronary intervention; VF, ventricular fibrillation; VT, ventricular tachycardia.
aVR, aVL and aVF denote augmented voltage right-arm, left-arm and foot leads. I–III are standard limb leads and V1–V6 are precordial leads.

FA20  None of these  |  ST-MEM probability 0.64 (threshold 0.02, fold 0)  |  flags: CTO

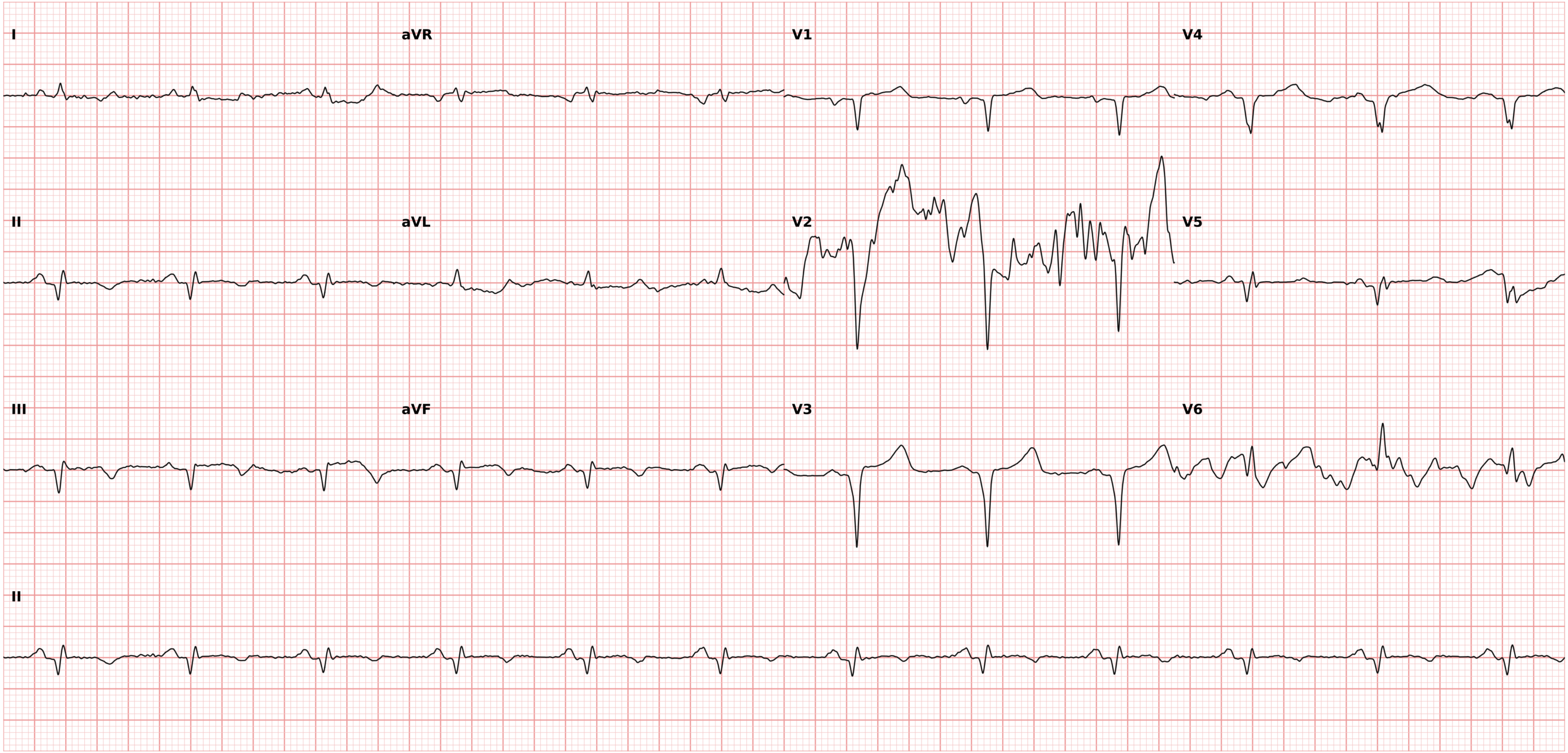


Supplementary Material 4. Representative non-OMI ECGs flagged as OMI by ST-MEM. FA denotes false alarm. Clinical labels are from the released dataset.
ECG, electrocardiogram; OMI, occlusive myocardial infarction; STEMI, ST-elevation myocardial infarction; NSTEMI, non-ST-elevation myocardial infarction;
CTO, chronic total occlusion; PCI, percutaneous coronary intervention; VF, ventricular fibrillation; VT, ventricular tachycardia.
aVR, aVL and aVF denote augmented voltage right-arm, left-arm and foot leads. I–III are standard limb leads and V1–V6 are precordial leads.
