## Supplementary Material 5 for "Benchmarking electrocardiogram foundation and task-specific models for occlusive myocardial infarction detection and culprit vessel localisation"

**Supplementary Material 5. ROC, calibration and decision curves**

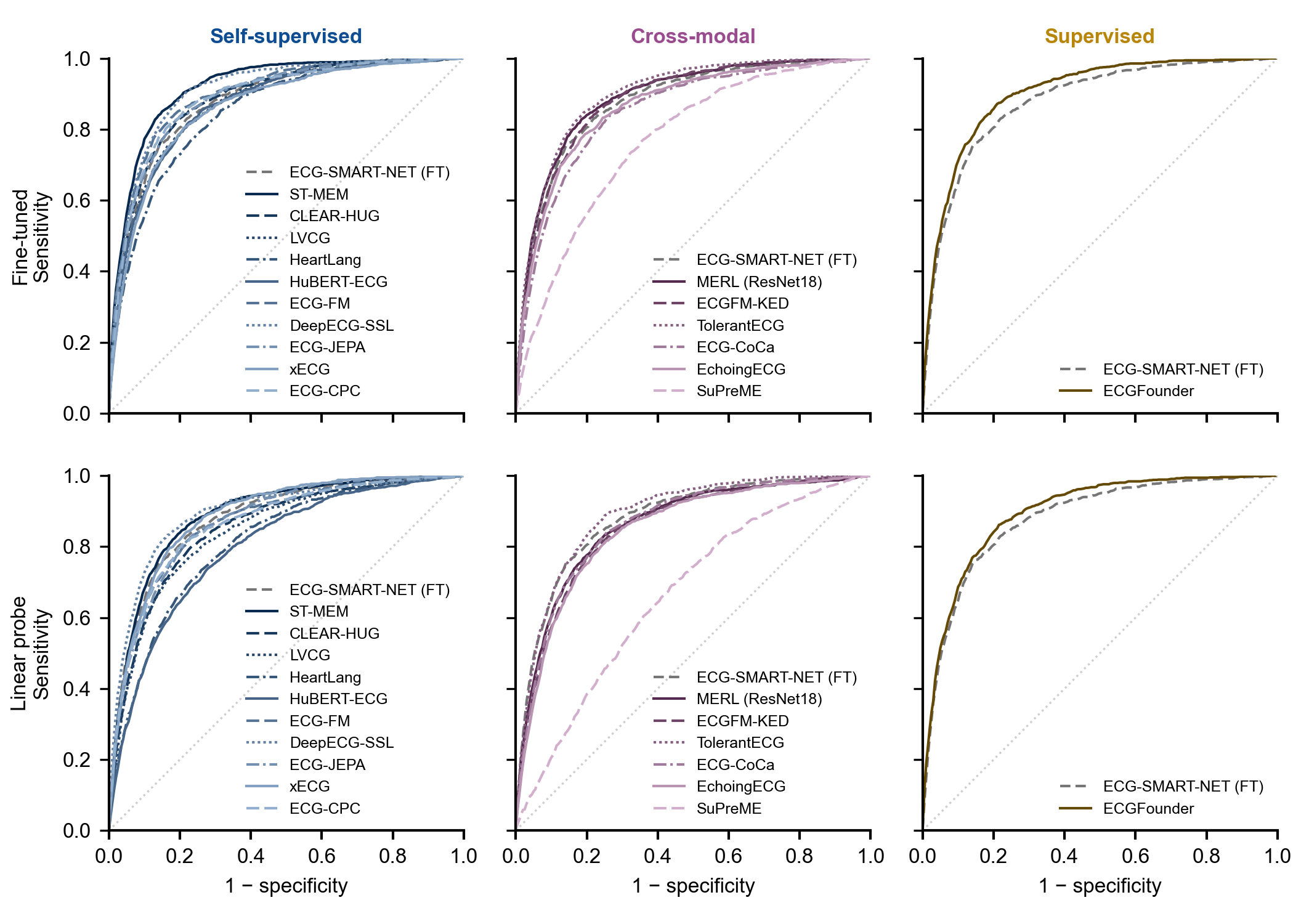

**Supplementary Fig. 1. ROC curves for OMI detection.** Mean of the five per-fold ROC curves of every model, by group; fine-tuned (top) and frozen encoder with linear probe (bottom).

Abbreviations: ECG, electrocardiogram; FT, fine-tuned; OMI, occlusive myocardial infarction; ROC, receiver operating characteristic. Model names follow Supplementary Table S1.

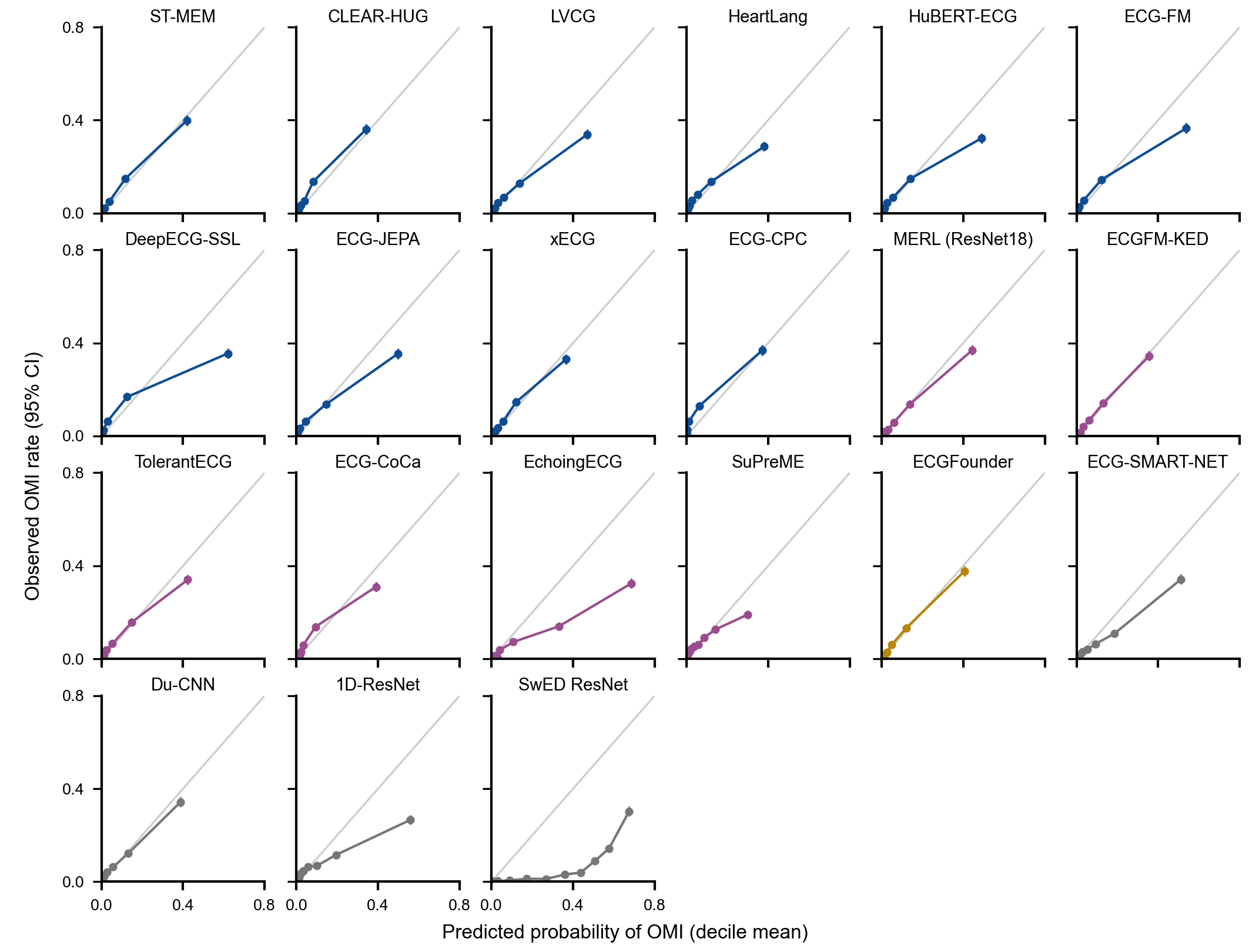

**Supplementary Fig. 2. Calibration of every fine-tuned model for OMI detection.** Deciles of pooled out-of-fold probabilities against the observed OMI rate (95% Wilson interval).

Abbreviations: CI, confidence interval; ECG, electrocardiogram; OMI, occlusive myocardial infarction. Model names follow Supplementary Table S1.

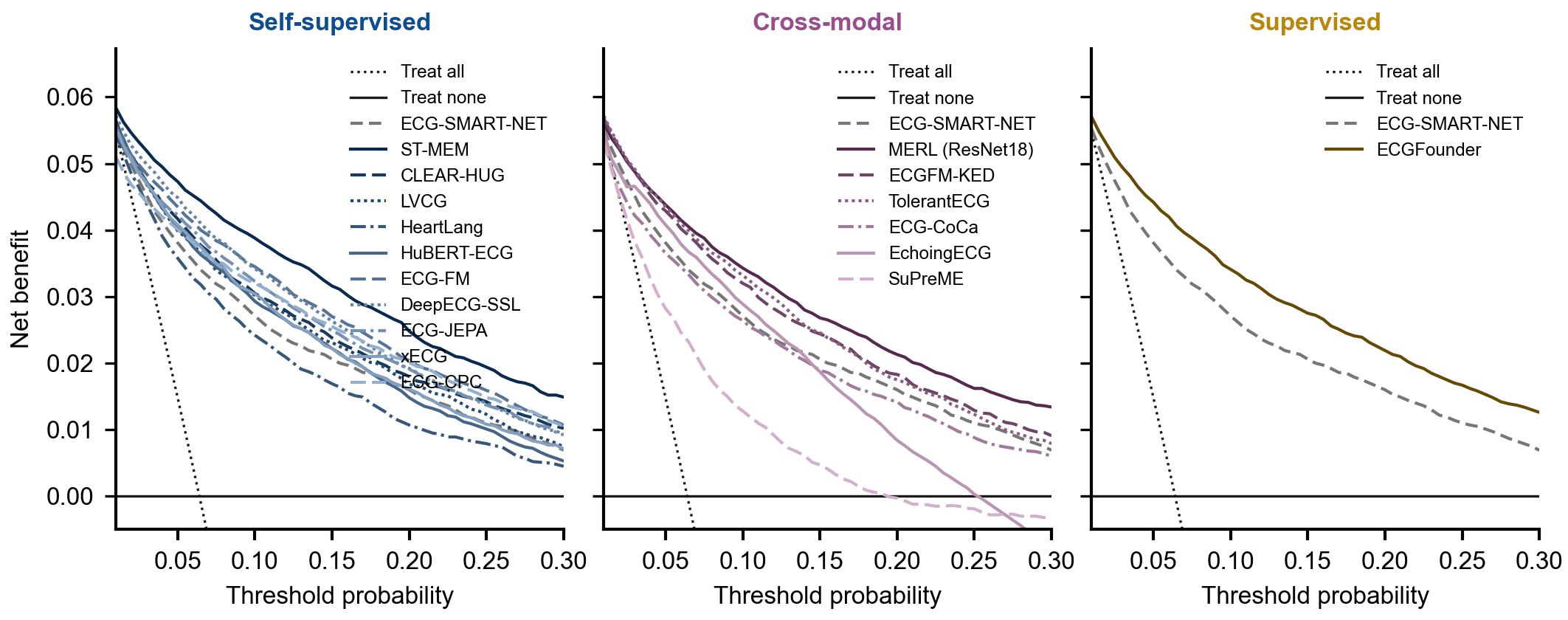

**Supplementary Fig. 3. Decision curves of every fine-tuned model for OMI detection.** Net benefit for threshold probabilities 1–30%, by group; dashed grey, ECG-SMART-NET (best task-specific model).

Abbreviations: ECG, electrocardiogram; OMI, occlusive myocardial infarction. Model names follow Supplementary Table S1.

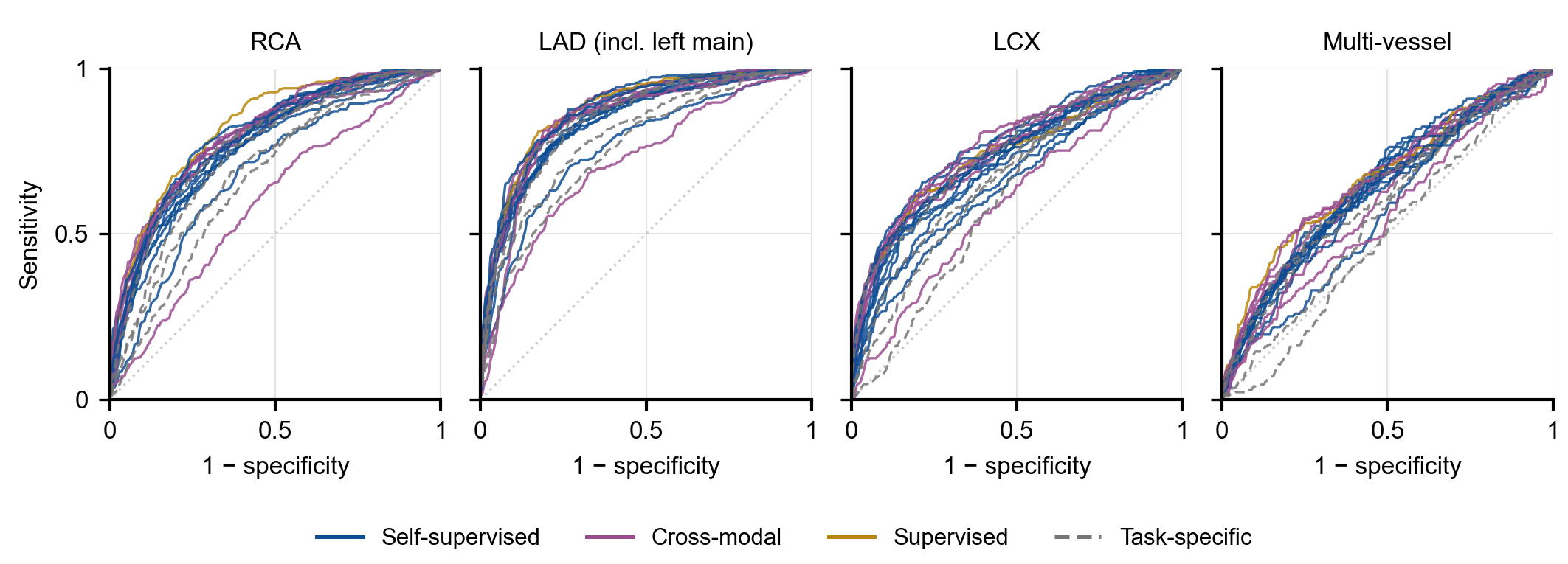

**Supplementary Fig. 4. Per-vessel ROC curves for culprit-vessel localisation.** One-vs-rest ROC curves of the fine-tuned models for RCA, LAD (including left main), LCX and multi-vessel culprits; mean of the five per-fold curves.

Abbreviations: ECG, electrocardiogram; LAD, left anterior descending artery; LCX, left circumflex artery; LM, left main coronary artery; OMI, occlusive myocardial infarction; RCA, right coronary artery; ROC, receiver operating characteristic. Model names follow Supplementary Table S1.
