## Supplementary Material 6 for "Benchmarking electrocardiogram foundation and task-specific models for occlusive myocardial infarction detection and culprit vessel localisation"

**Supplementary Material 6. Confusion matrices**

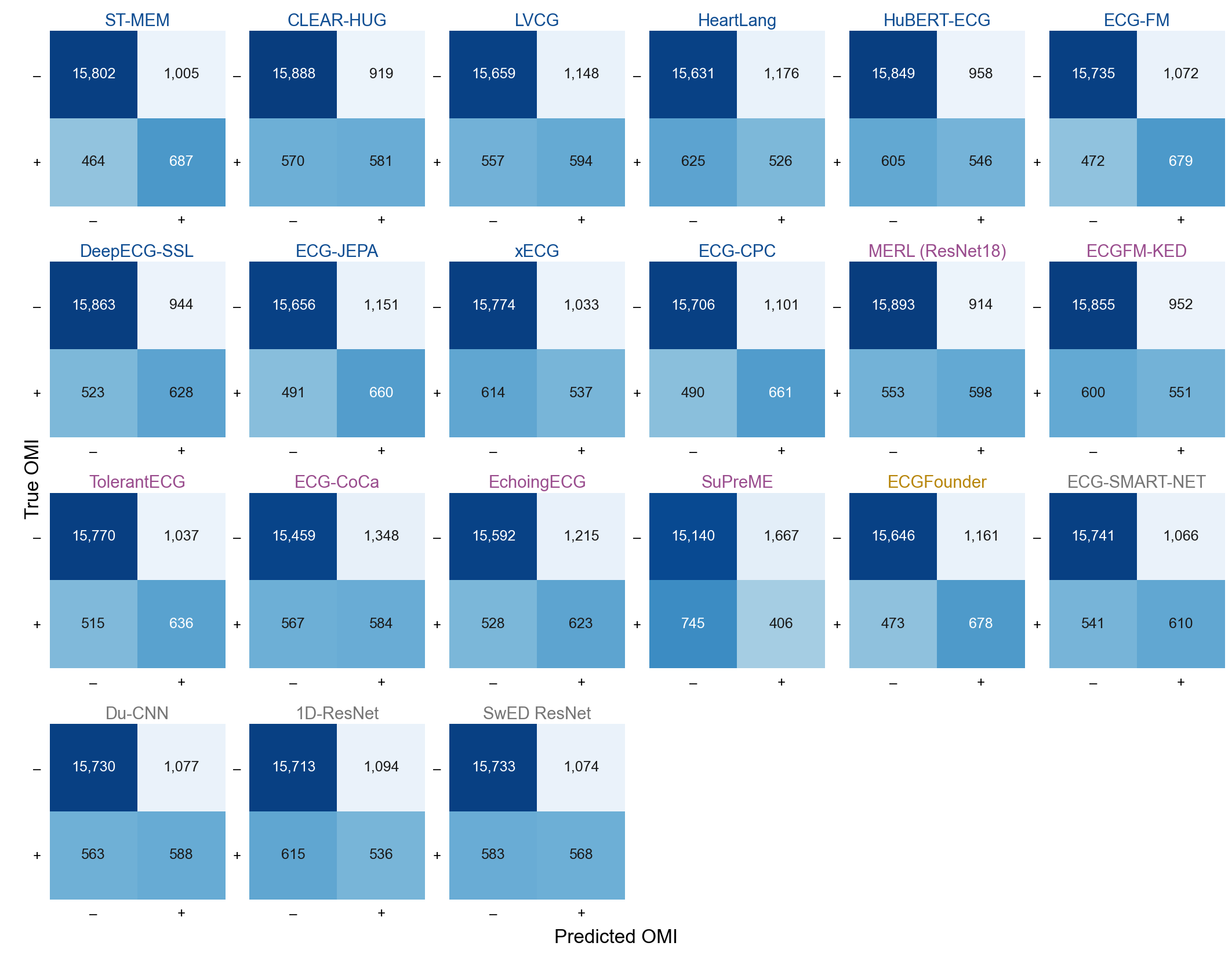

**Supplementary Fig. 5. OMI confusion matrices at the F1-optimal threshold.** Fine-tuned models; threshold chosen on each fold's validation split; counts summed over the five test folds. Rows show reference status and columns predicted status; − denotes non-OMI and + denotes OMI. Cell entries are ECG counts.

Abbreviations: ECG, electrocardiogram; F1, harmonic mean of precision and sensitivity; FN, false negative; FP, false positive; OMI, occlusive myocardial infarction; TN, true negative; TP, true positive. Model names follow Supplementary Table S1.

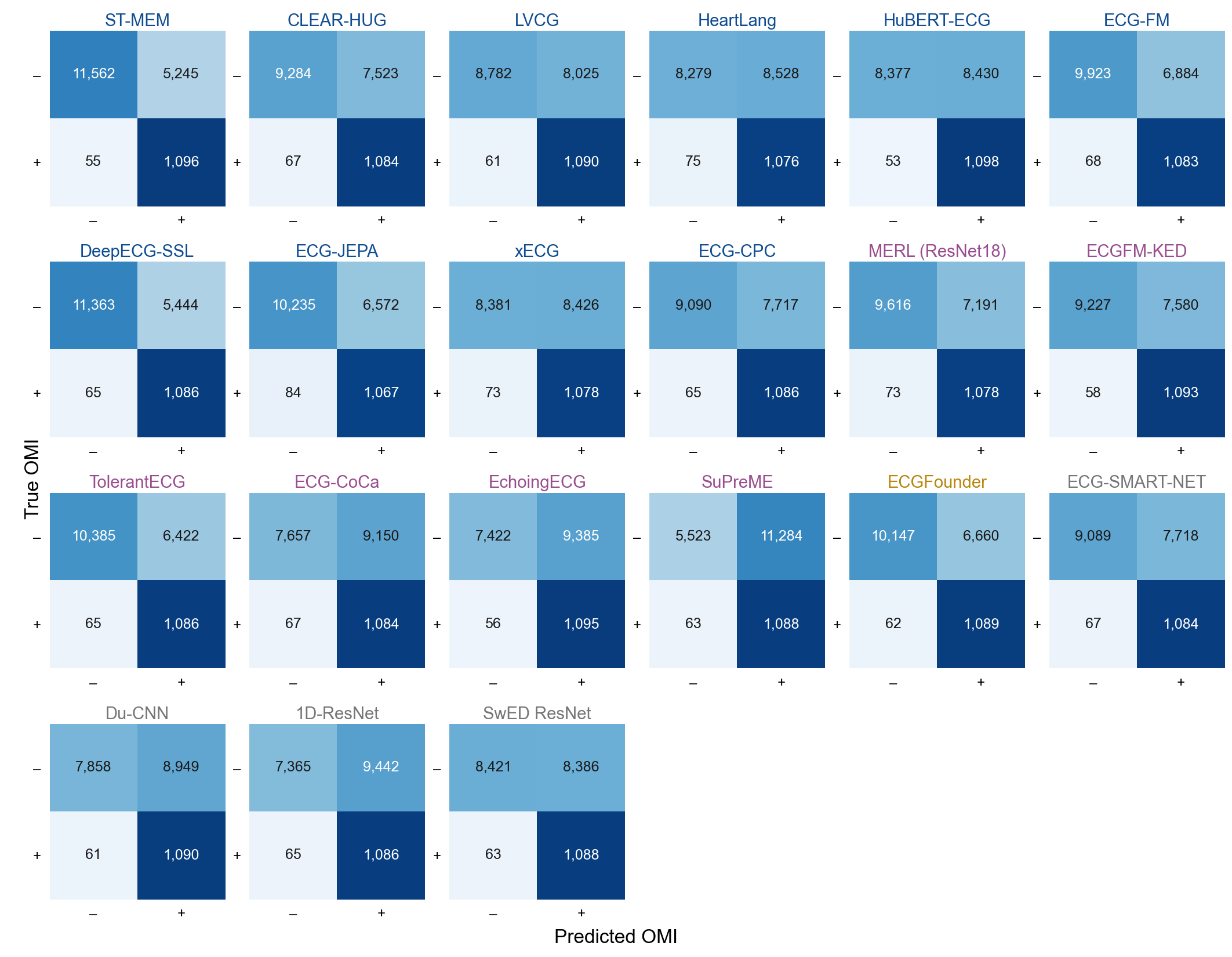

**Supplementary Fig. 6. OMI confusion matrices at 95% sensitivity.** Fine-tuned models; threshold for 95% sensitivity chosen on each fold's validation split; counts summed over the five test folds. Rows show reference status and columns predicted status; − denotes non-OMI and + denotes OMI. Cell entries are ECG counts.

Abbreviations: ECG, electrocardiogram; FN, false negative; FP, false positive; OMI, occlusive myocardial infarction; TN, true negative; TP, true positive. Model names follow Supplementary Table S1.

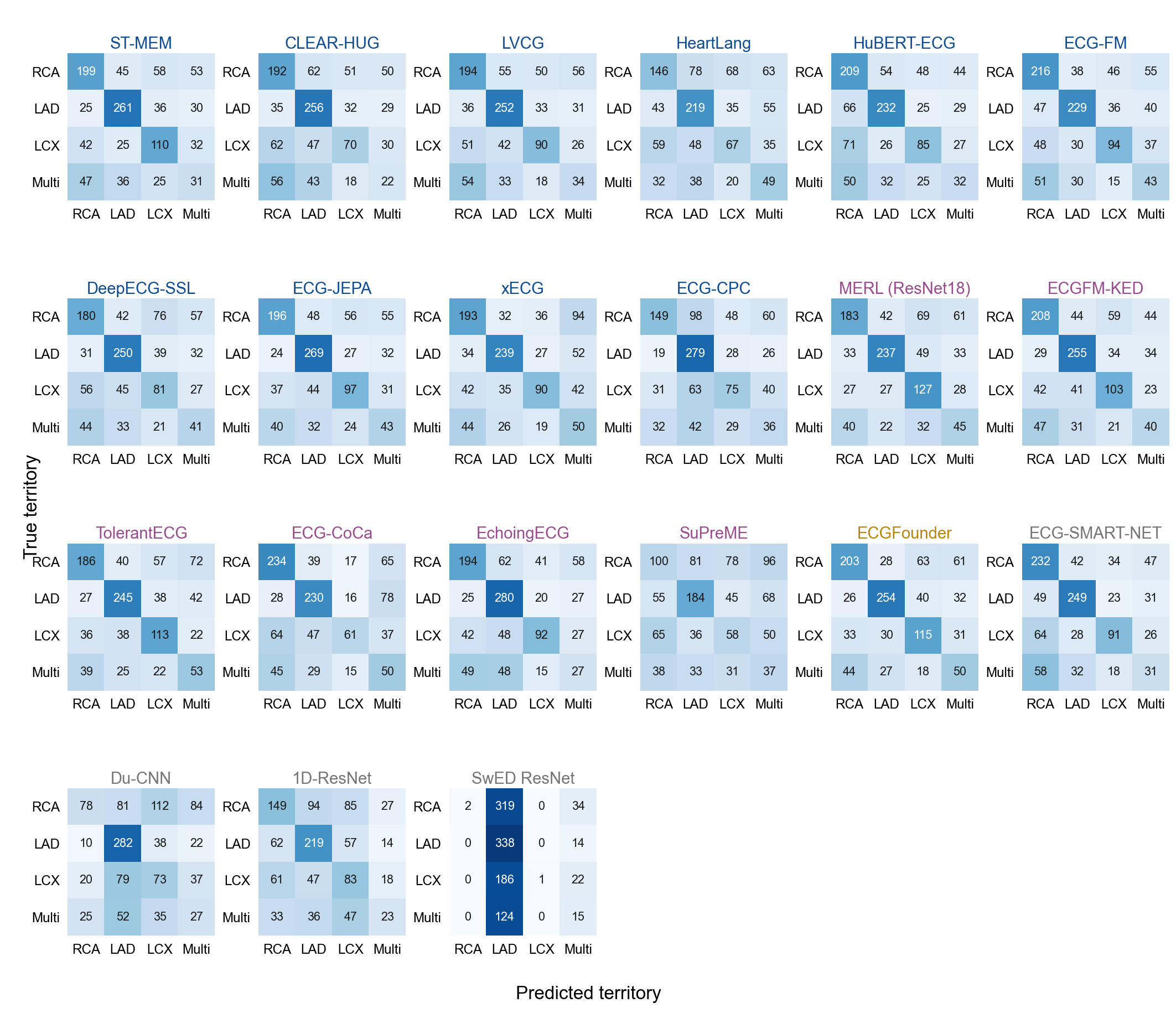

**Supplementary Fig. 7. Culprit-vessel confusion matrices.** Fine-tuned models; predicted class = highest probability; counts summed over the five test folds. Rows show reference territory and columns predicted territory. Multi denotes multi-vessel involvement. Cell entries are ECG counts.

Abbreviations: ECG, electrocardiogram; LAD, left anterior descending artery; LCX, left circumflex artery; LM, left main coronary artery; OMI, occlusive myocardial infarction; RCA, right coronary artery. Model names follow Supplementary Table S1.
