## Supplementary Material 7 for "Benchmarking electrocardiogram foundation and task-specific models for occlusive myocardial infarction detection and culprit vessel localisation"

**Supplementary Material 7. Representations and interpretability**

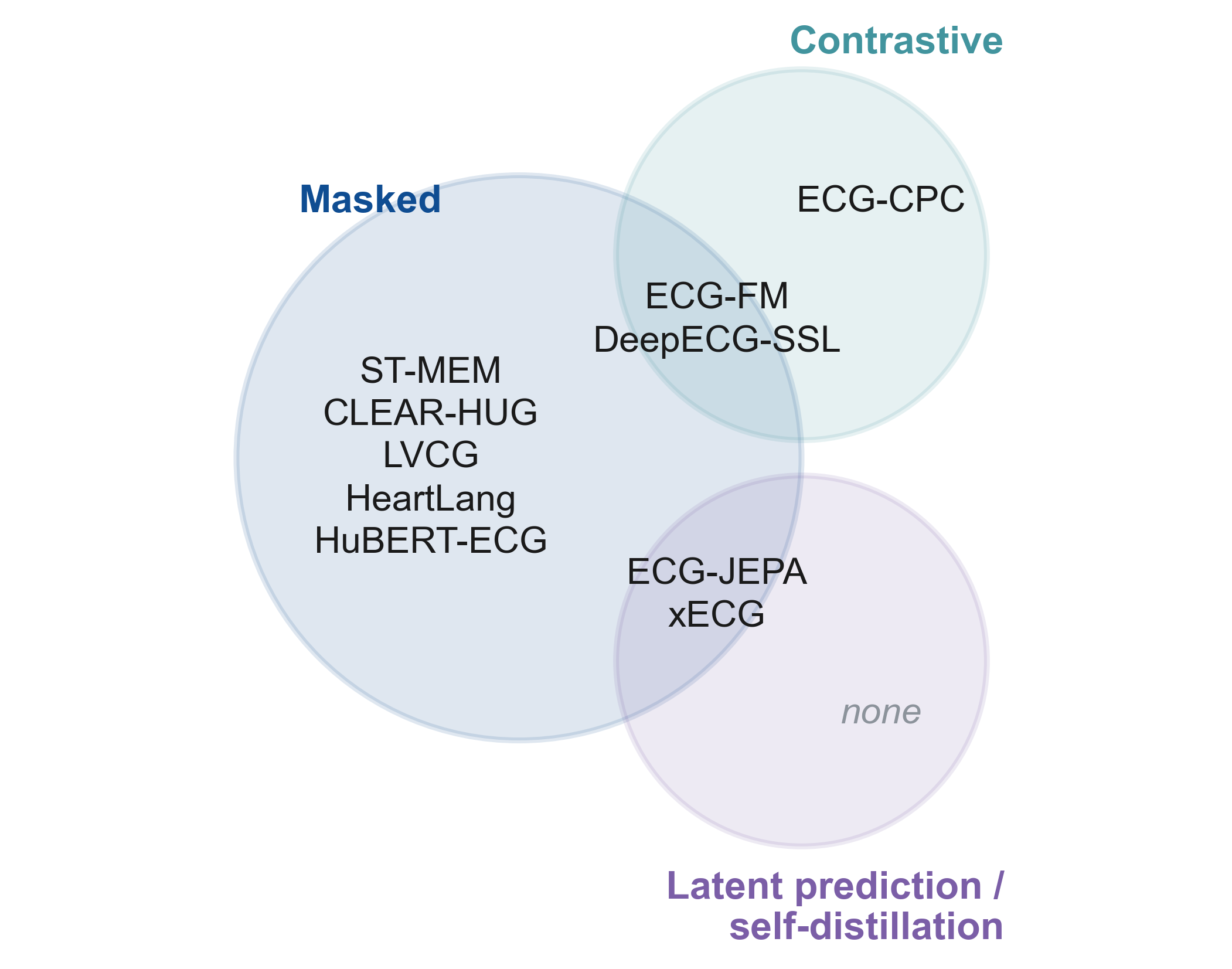

**Supplementary Fig. 8. Pretraining objectives of the self-supervised models.** Masked: part of the input is hidden and recovered (as signal, tokens or representations); contrastive: the true target is contrasted with negatives; latent prediction / self-distillation: a teacher's representation is predicted without negatives.

Abbreviations: ECG, electrocardiogram. Model names follow Supplementary Table S1.

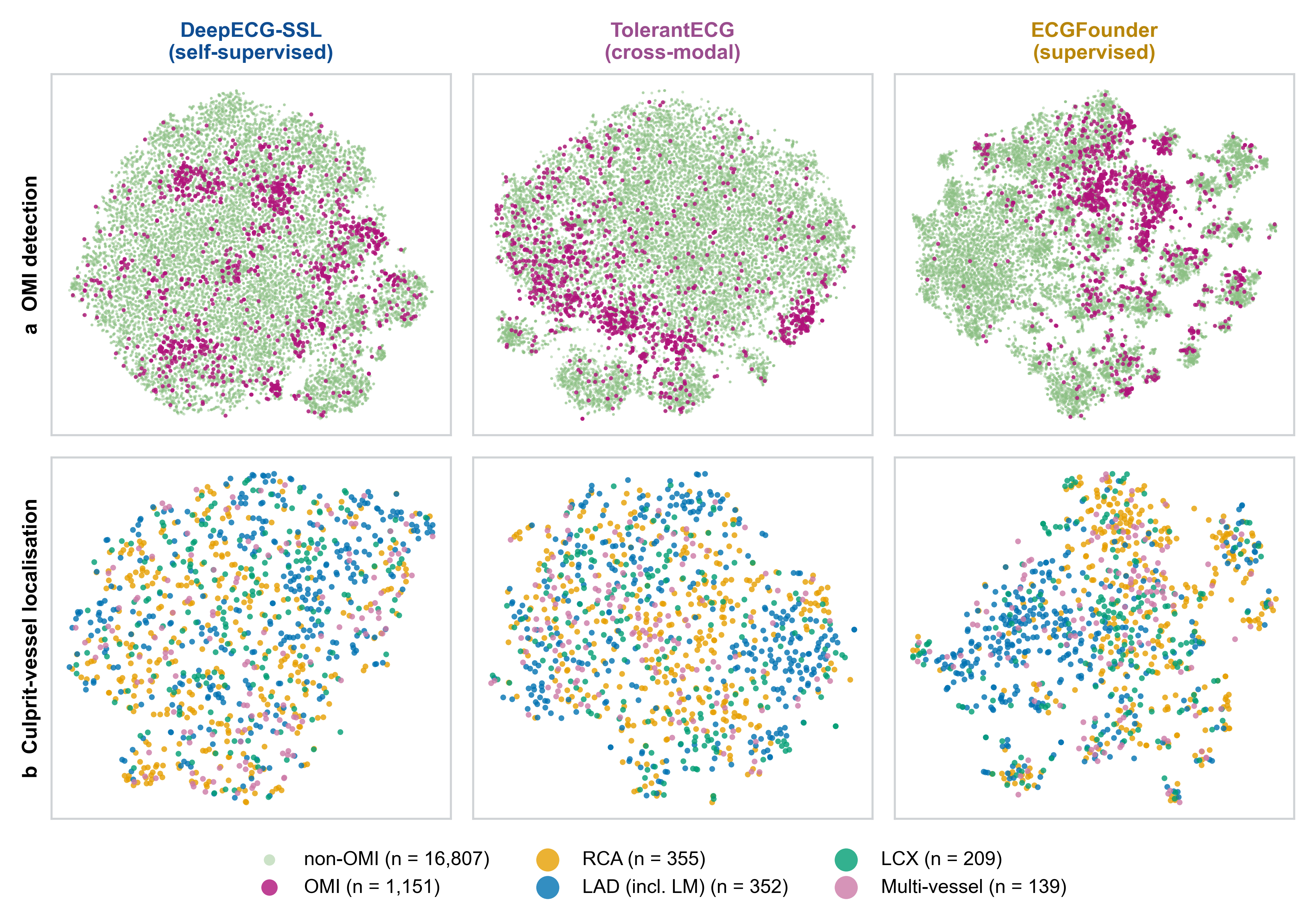

**Supplementary Fig. 9. t-SNE of frozen pretrained embeddings.** One foundation model per group, chosen by validation AUROC of the linear probe (DeepECG-SSL, TolerantECG, ECGFounder). Test-split embeddings of the five folds, standardised, 50 principal components, t-SNE (perplexity 30). a, all ECGs coloured by OMI; b, OMI ECGs coloured by culprit territory. These plots provide a qualitative assessment of representation structure.

Abbreviations: AUROC, area under the receiver operating characteristic curve; ECG, electrocardiogram; LAD, left anterior descending artery; LCX, left circumflex artery; LM, left main coronary artery; OMI, occlusive myocardial infarction; PCA, principal component analysis; RCA, right coronary artery; t-SNE, t-distributed stochastic neighbour embedding. Model names follow Supplementary Table S1.

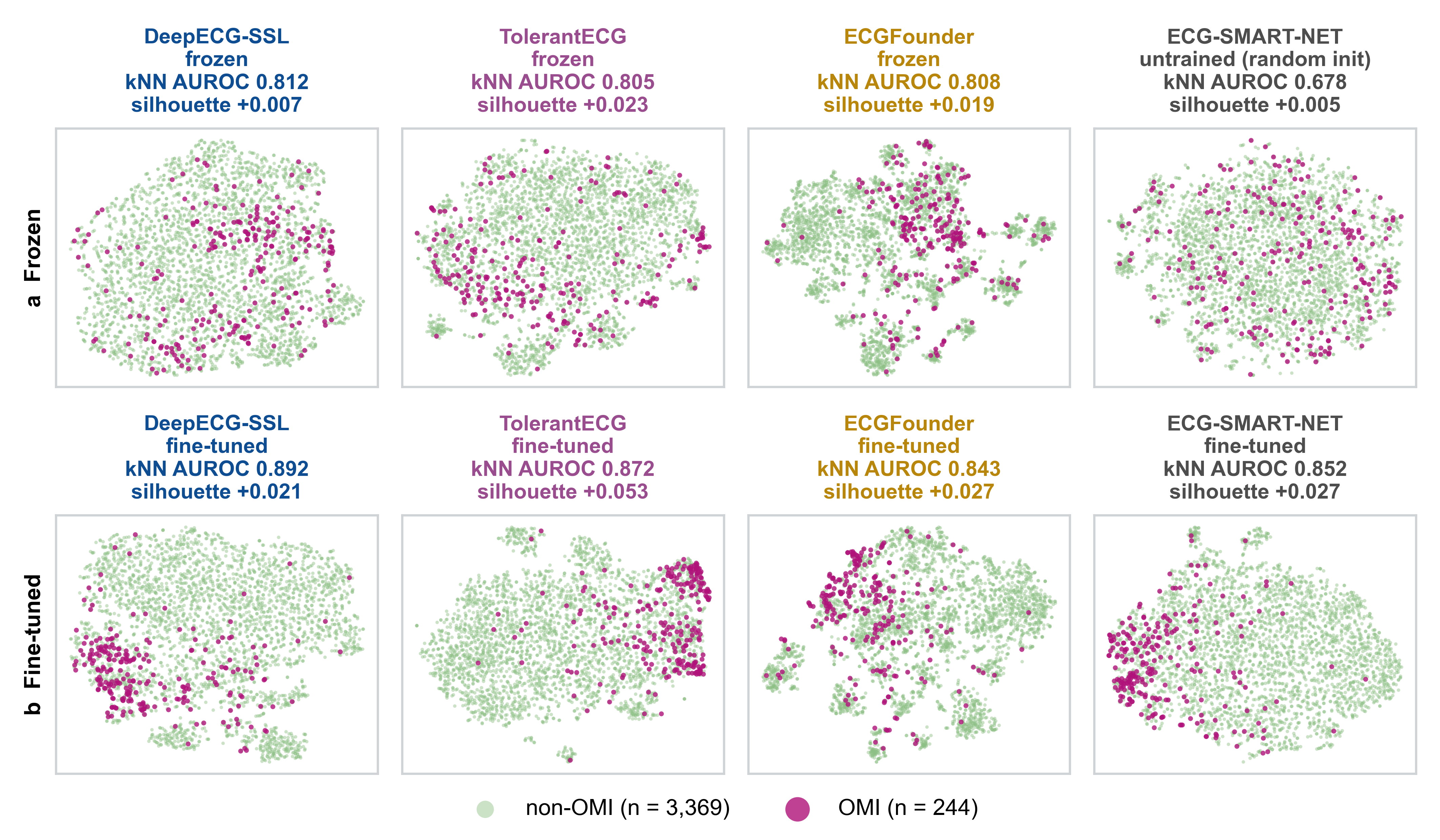

**Supplementary Fig. 10. Frozen versus fine-tuned representations.** Fold-0 test split. a, before task training: frozen encoders of the three foundation models and ECG-SMART-NET with random initial weights; b, the same encoders after fine-tuning for OMI. kNN AUROC: 50-nearest-neighbour share of OMI, patient-grouped cross-validation within the split; silhouette: OMI vs non-OMI, cosine distance. These analyses provide a qualitative assessment of representation structure.

Abbreviations: AUROC, area under the receiver operating characteristic curve; ECG, electrocardiogram; kNN, k-nearest neighbours; OMI, occlusive myocardial infarction; t-SNE, t-distributed stochastic neighbour embedding. Model names follow Supplementary Table S1.

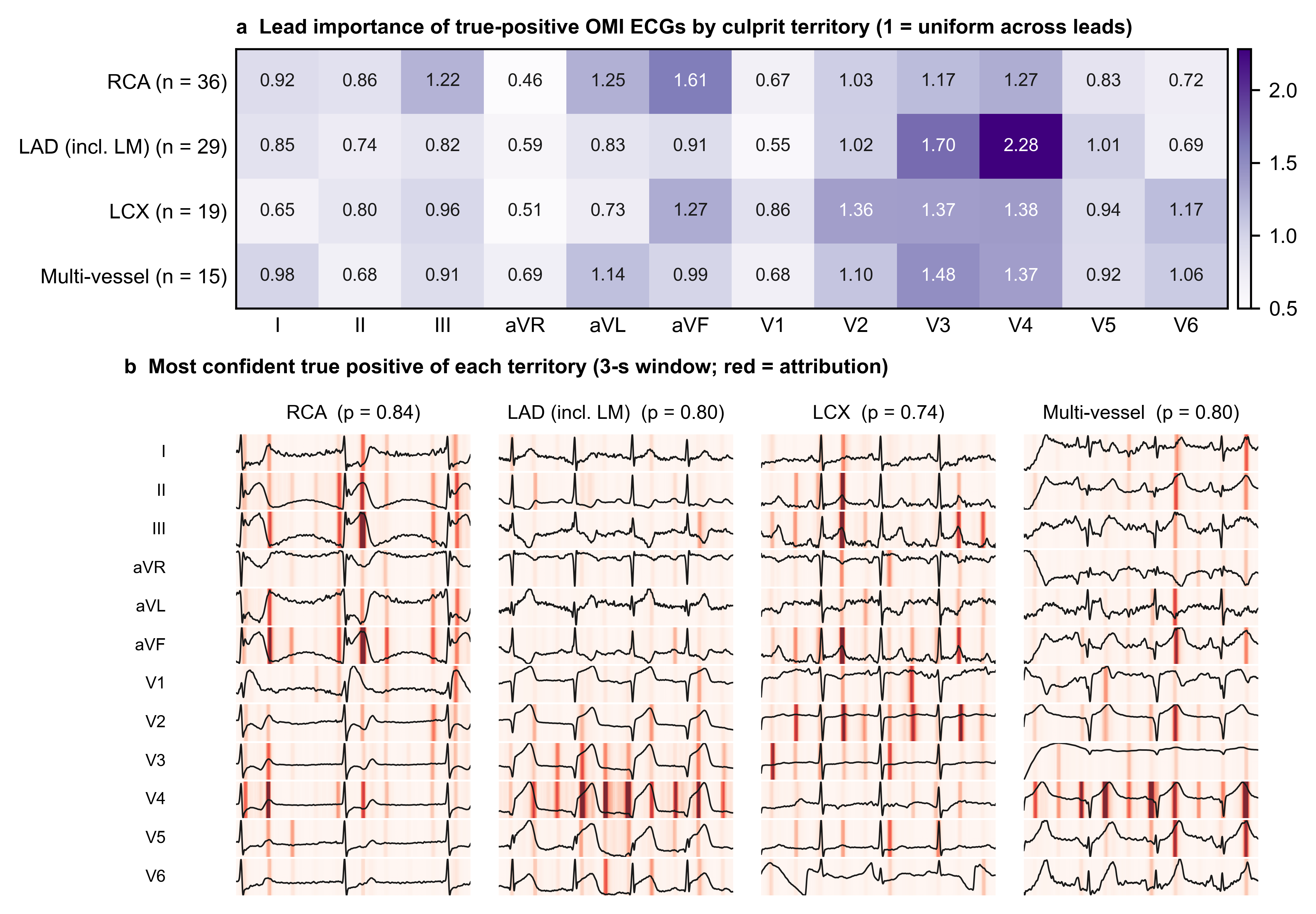

**Supplementary Fig. 11. Lead attributions of the fine-tuned model by culprit territory.** ST-MEM fine-tuned on fold 0; integrated gradients for true-positive OMI ECGs with a known culprit territory. a, lead importance relative to a uniform 1/12, averaged per territory; b, the most confident true positive of each territory (selection rule fixed in advance), red = attribution. This qualitative analysis uses one model and one fold.

Abbreviations: ECG, electrocardiogram; LAD, left anterior descending artery; LCX, left circumflex artery; LM, left main coronary artery; OMI, occlusive myocardial infarction; RCA, right coronary artery; aVF, augmented voltage foot lead; aVL, augmented voltage left-arm lead; aVR, augmented voltage right-arm lead. I–III are standard limb leads and V1–V6 are precordial leads. Model names follow Supplementary Table S1. In panel b, p denotes predicted OMI probability and s denotes seconds; n denotes ECG counts.
