## Supplementary figures and images for "Benchmarking electrocardiogram foundation and task-specific models for occlusive myocardial infarction detection and culprit vessel localisation"

### Supplementary Material 8

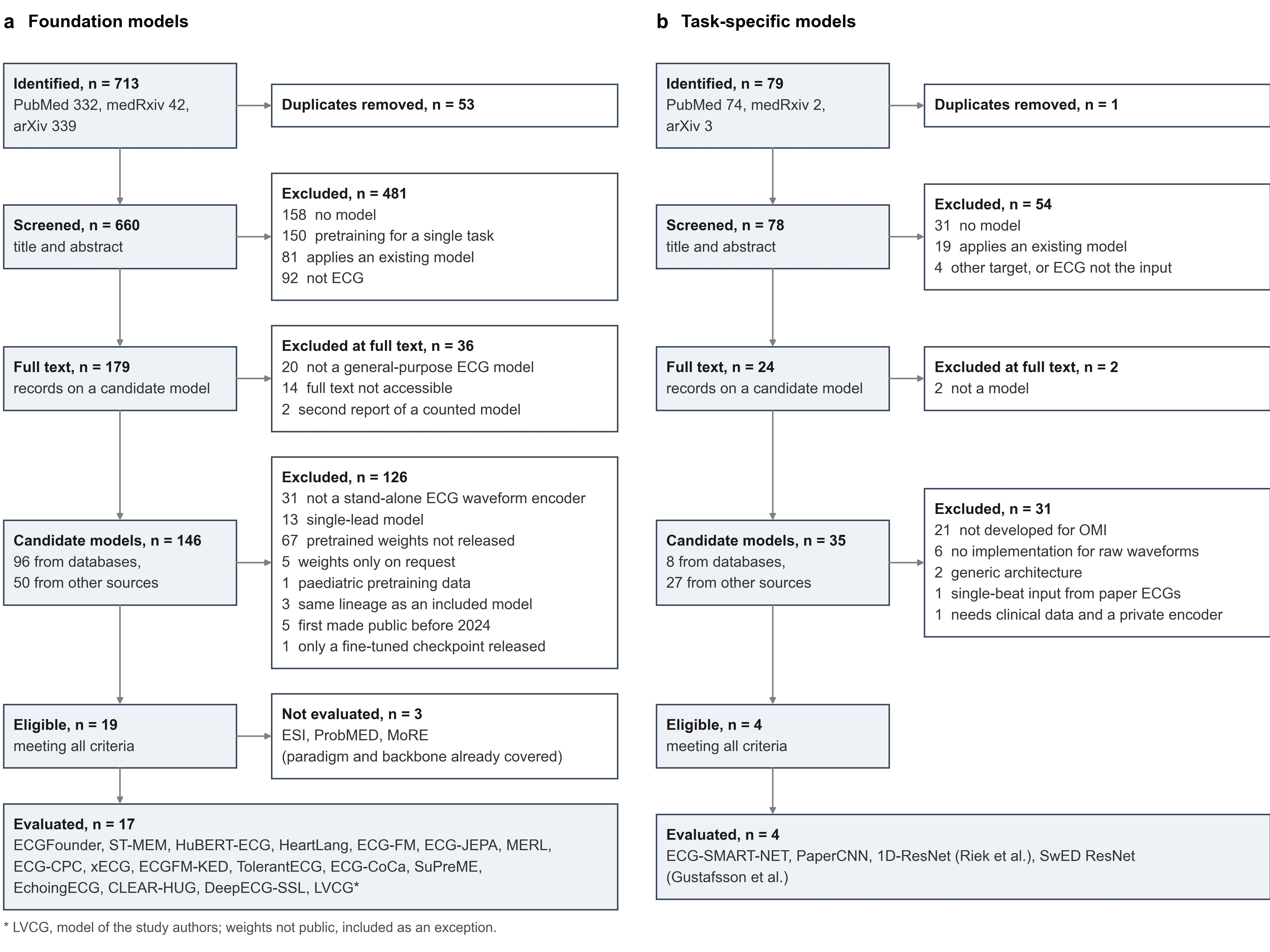
